# Screening Public Cancer CT Benchmarks for Non-Tumour Shortcuts: Prediction after Body Masking and the Limits of External Validation

**DOI:** 10.64898/2026.12.01.26369377

**Authors:** Wen Xuezhi, Hamza El Massaoudy, EL Houcine Oussi

**Author notes:** **Corresponding author:** Hamza El Massaoudy.

## Abstract

Acquisition and dataset assembly can make cancer imaging labels predictable without tumour information; we asked whether this occurs in public benchmarks and whether external validation detects it. We screened 26 classification tasks from The Cancer Imaging Archive (2,775 patients; 19 computed tomography [CT] and seven magnetic resonance imaging tasks) with logistic regression on series metadata available before image download. A task was flagged when the lower 95% confidence bound of the area under the receiver operating characteristic curve (AUC) was at least 0.60 and the adjusted permutation *P* value was below 0.05. Four tasks were flagged (AUC, 0.79–0.85), in two of which class equalled collection. For lung adenocarcinoma versus squamous cell carcinoma in The Cancer Genome Atlas, linear classifiers on frozen CT foundation-model features of background-only inputs (segmented body replaced by air) reached AUCs up to 0.82. Applied unchanged to four external cohorts, the background-only classifier on Merlin features separated the two collections of a 73-patient Clinical Proteomic Tumor Analysis Consortium lung cohort, which, as in training, coincide with histology (AUC 0.74; 95% confidence interval, 0.61–0.85; Holm-adjusted *P* = 0.003), also when refitted on resampled training data. It did not discriminate in three larger cohorts with both histologies in one collection, two of them added after the first results. Post hoc analyses did not resolve the cause of this single observation. External discrimination can thus arise without the tumour and is not, by itself, evidence of tumour reading. A metadata screen can be a cheap first audit step.

## Introduction

Artificial intelligence (AI) has become part of clinical imaging practice. Most of the AI-enabled medical devices authorized by the US Food and Drug Administration analyse medical images [1, 2], although their use in routine care is still concentrated on a few applications [3]. Much of the research that precedes such devices develops and compares models on public datasets. The Cancer Imaging Archive (TCIA) provides de-identified cancer imaging and metadata [4, 5], and the Imaging Data Commons supports cloud-based analysis of these collections [6]. Collections are reused well beyond their original purpose: they are combined into new benchmarks, relabelled and used to pretrain large models, often with incomplete documentation of how they were assembled [7, 8]. Recommendations for benchmark datasets therefore ask for documented and representative data [9].

A high score on such a benchmark is commonly read as evidence that a model has learned the disease. Shortcut learning undermines this reading: a model uses a feature that predicts the label in a particular dataset without measuring the intended target [10, 11]. Shortcuts are documented across imaging modalities and tasks (see Related Work), including segmentation [12], and a recent scoping review mapped methods to detect and mitigate them [13]; corrections made in one setting need not hold in another [14], and foundation models retain the identity of the dataset an image came from [15] and show demographic bias [16]. Targeted image augmentation [17] or generative data augmentation [18] can reduce specific shortcuts, but a causal analysis of dataset bias shows that the appropriate remedy depends on how the bias arose [19]: a shortcut has to be found before it can be corrected.

Cancer imaging benchmarks often pose clinically important questions: in lung cancer, histologic type guides molecular testing and the choice of systemic therapy [20], and renal cell carcinoma subtypes differ in biology, prognosis and treatment [21]. Histology is established on tissue, so prediction from routine computed tomography (CT) is useful mainly when biopsy is non-diagnostic or unsafe, and these benchmarks serve chiefly as research testbeds. They are also especially exposed, because their classes are often defined by how the data were assembled. When each class comes from a different collection, institution or protocol, the scanner, the reconstruction, the field of view or the patients’ build can separate the classes. A CT volume contains far more than the tumour: the scanner table, the surrounding air, the body outline and the scan range all vary with the protocol and the patient. Foundation models pretrained on large CT archives are increasingly used as frozen feature extractors [22, 23]; because they summarize an entire volume, any such difference can enter a prediction, and a classifier built on their features can exploit it without any sign in its reported accuracy.

External validation is the usual safeguard [24, 25], and after deployment a model’s inputs can be monitored for distribution shift [26, 27]. Both protect only when the new data do not share the bias of the training data. An external cohort assembled like the training data, with each class again taken from its own source, can reward the same shortcut, so passing an external test is not, by itself, evidence that a model reads the tumour. How often public cancer CT benchmarks carry such non-tumour signals, and whether these signals survive external testing, has not been measured systematically: existing audits examine one dataset or a few after the images are in hand (see Related Work).

We therefore asked three questions. Can archive metadata flag cancer imaging benchmarks before any image is downloaded? Do the labels remain predictable from CT scans after the segmented body is masked? And do such predictions pass external tests? Our main contributions are summarized as follows:

1. We present a metadata screen of 26 classification tasks from 17 TCIA collections that needs no image download, measure its false-flag rate and its power to detect planted associations with the recorded metadata fields, and release it as an open tool.
2. We probe 19 CT tasks with two frozen CT foundation models on full images, on background-only inputs in which the segmented body is replaced by air, and on silhouettes, and test whether the scanner manufacturer, kernel and reconstruction diameter can be decoded from these features.
3. We show, in one 73-patient external cohort, that a fixed background-only probe can pass an external test; we examine test-set assembly, lesion-restricted inputs, body-size, positioning and scan-extent measures, harmonized geometry and a network trained from scratch as sources of the signal, and estimate the power of each external cohort to detect a transfer.
4. We set published results on the flagged benchmarks beside the baselines of this study as context, summarize how those studies handled acquisition, and propose an audit sequence for benchmark users.

### Related Work

Shortcuts have been documented across imaging modalities. Models recognized the hospital that produced a radiograph [28], predicted hip fracture from confounding patient and healthcare variables [29] and identified patient race [30], which is partly recoverable from acquisition parameters [31]. Detectors of COVID-19 trained on combined repositories learned where an image came from rather than the disease [32–34], and combining chest radiograph datasets from different hospitals can itself introduce a spurious correlation between disease and hospital [35]. Knee radiograph models predicted outcomes with no plausible link to the knee [36], and corrections of demographic shortcuts did not hold in new test settings [14]. Radiomic texture varied with projection and resolution [37]; slides from The Cancer Genome Atlas (TCGA) carry signatures of the contributing site [38], and in CT radiomics of TCGA kidney cancer, uncontrolled confounders produced false signatures [39]. Reviews list batch effects, acquisition and site among the main threats to imaging models [40–42].

A direct test for a shortcut removes the information that should matter. Maguolo and Nanni blacked out the lungs in COVID-19 radiographs, found that classification remained possible and attributed it to classes drawn from different source datasets [43], and COVID-19 classifiers still distinguished healthy from diseased radiographs with the lungs removed [44]. Sourget et al. masked the clinically relevant region in chest radiographs and eye fundus photographs; classifiers still exceeded chance, and models trained on full images performed well without the region of interest [45]. Methods that suppress shortcuts during training [46] or harmonize features across scanners [47] presuppose that the shortcut has been identified.

Dataset audits quantify such associations directly. Hidden acquisition biases inflated internal performance by up to 20% across 13 datasets [48], G-AUDIT ranks dataset attributes by their utility for the label and detectability from the data [49], and simulation frameworks evaluate bias under known conditions [50]. In lung CT, six acquisition header fields predicted malignancy in a single-site cohort as well as frozen foundation-model features did, and both failed externally [51]. Foundation-model embeddings retained dataset identity across ten mammography datasets [15], and audits of public benchmarks documented leakage and unverified provenance in brain tumour magnetic resonance imaging (MRI) and kidney CT datasets [52, 53] and many derived copies of one dataset [7].

Distribution shifts also limit generalization: exposure, manufacturer and geographic shifts degraded three-dimensional (3D) lung nodule models [54], and established segmentation methods failed on brain MRI from 71 scanners [55]. Most deep learning algorithms lose performance on external data [25], and reporting guidelines ask for external validation and for evaluation data that match the intended use [24, 56–59].

Foundation models pretrained on large CT archives are used as frozen feature extractors with a linear classifier [22, 23, 60, 61], including models trained with radiology reports or routine neuroimaging [62, 63]. Because they summarize a whole volume, their features can retain the scanner table, the field of view or the patient outline [15].

Published classifiers on the benchmarks flagged in this study report high discrimination: multiclass renal subtype models trained elsewhere reached macro or subtype areas under the receiver operating characteristic curve (AUCs) of 0.81–0.90 on the TCGA kidney collections [64–66], lung histology models reached 0.955 and 0.97 on public collections that included TCGA [67, 68], and studies of the Lung Image Database Consortium and Image Database Resource Initiative (LIDC-IDRI) collection reported diagnostic accuracies up to 97.10% [69–75]. Table 1 compares representative audits with this study. Unlike these audits, including the closest precedent in lung CT [51], this study screens many public tasks before download, removes the intensities inside the segmented body from CT inputs and tests fixed probes on cohorts assembled in different ways.

**Table 1.** Related audits of shortcuts and acquisition effects in medical imaging compared with this study.

| **Study** | **Imaging data** | **Question examined** | **Approach** |
|---|---|---|---|
| Ong Ly et al. [48] | 13 datasets | Hidden data-acquisition biases that inflate internal performance | Estimation of generalization without external data |
| Drenkow et al. (G-AUDIT) [49] | Any modality | Dataset attributes that may bias a model | Ranking of attributes by utility for the label and detectability from the data |
| Lee et al. [51] | Single-site lung CT and external cohorts | Acquisition confounding of malignancy classification | Header-field and frozen foundation-model classifiers tested externally |
| Germani et al. [15] | Ten mammography datasets | Dataset identity in foundation-model embeddings | Analysis of embeddings after multi-institutional aggregation |
| Uddin and Ferdouse [52] | Public brain tumour MRI datasets | Data leakage and unverified provenance | Systematic audit of public datasets |
| Uçar [53] | Public kidney CT benchmark | Data leakage without patient identifiers | Measurement of leakage |
| Sourget et al. [45] | Chest radiographs and eye fundus photographs | Use of regions outside the clinically relevant area | Networks trained and tested with the region of interest masked; embeddings, explanations and reading by a radiology resident |
| Bercean et al. [54] | 2,679 chest CT scans from several centres | Exposure, manufacturer and geographic shifts | In- and out-of-distribution testing of 3D models; domain generalization |
| Wu et al. [55] | 195 brain MRI scans from 71 scanners | Generalization of white matter hyperintensity segmentation | Benchmark methods compared with a retrained network and a fine-tuned foundation model |
| This study | 26 TCIA cancer imaging tasks (19 CT, 7 MRI) and five external CT cohorts | Acquisition and assembly shortcuts in public cancer imaging benchmarks | Metadata screen before download; body-masked CT probes; fixed-probe external transfer; tests of the signal source; comparison with published results |

3D, three-dimensional; CT, computed tomography; MRI, magnetic resonance imaging; TCIA, The Cancer Imaging Archive.

## Materials and Methods

### Evaluation Metrics and Statistical Analysis

The AUC is the probability that a positive patient is ranked above a negative one, with ties counted as half; 0.50 is chance and 1.00 perfect, and multiclass tasks used macro one-versus-rest AUC, a multi-threshold metric recommended for image-level classification [76]. Segmentation overlap was measured with the Dice coefficient, and the association between metadata and image AUCs across tasks with Spearman’s ρ. Internal estimates used five repeats of stratified five-fold cross-validation, except the network trained from scratch (five folds, three seeds); external estimates came from probes fitted on all source patients and applied unchanged to a target. The 95% confidence intervals (CIs) came from 2,000 patient bootstrap resamples of fixed predictions; they are conditional on the fitted models, and a bootstrap that refitted every model gave ranges 1.3–1.6 times as wide for the nine flagged models (Online Resource 4, Table S7). Permutation tests used 999 label permutations on one fixed split [77], with Benjamini–Hochberg correction within testing families [78]; because the CIs are conditional on the fitted models, error control in the flag rule comes from this adjusted *P* value (*q*). The external tests of Step 3 held each source model fixed and were one-sided rank tests, exact for targets of up to 200 patients and otherwise with 99,999 label permutations, and the Spearman test used 99,999 permutations of the tasks. Holm correction [79] was used across the 20 Step 3 tests and within the families of the Step 4 transfer tests (Online Resource 1, Table S13); all other *P* values and confidence intervals of differences are uncorrected and descriptive.

A task or probe was flagged if the lower bound of the 95% CI of the AUC was at least 0.60 and *q* was below 0.05. This rule was fixed before the screen; across tasks, the 95th percentile of the permutation-null AUC was 0.53–0.66 (Online Resource 1, Table S21). Two rules are reported for external tests. The CI rule, the only one specified in advance for Step 3, required the lower CI bound to exceed 0.50. The CI-and-permutation rule, added post hoc for Step 3 and specified in advance for the Step 4 experiments, also required the one-sided target-label permutation *P* value, Holm-adjusted across the 20 Step 3 tests, to be below 0.05; a probe “transferred” when it met this stricter rule, and CIs wholly below 0.50 are called reversed. Because the Holm family was defined after the first results, raw *P* values are reported as well.

### Study Design and Data

This retrospective analysis of public, de-identified data involved no participant contact. Figure 1 shows the analysis steps. Dated plans record what was specified before each run and which results were already known. The metadata screen and the image probes of the flagged tasks were primary. The external transfer tests were planned after the internal results and before any transfer result was computed; one target, NSCLC Radiogenomics, had already been analysed as an internal screening task, and two of the four lung cohorts were added after the first transfer results. All other analyses were planned after related results had been seen and are labelled post hoc (Online Resource 1, sections 7 and 10; Online Resource 4, Table S12j and sections 1–7). The study is exploratory. Reporting follows the 2024 Checklist for Artificial Intelligence in Medical Imaging (CLAIM; Online Resource 3) [24].

**Fig. 1.**
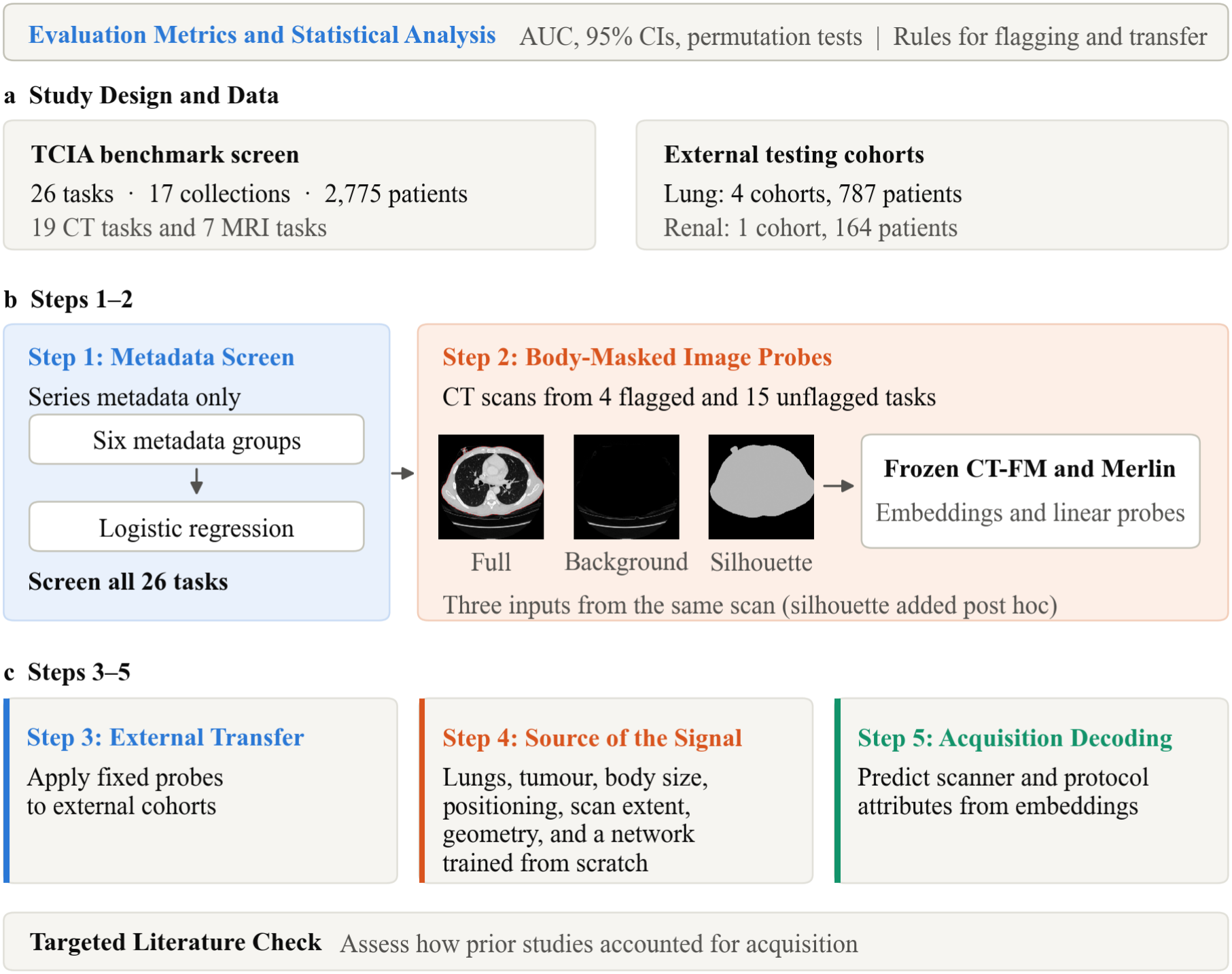
Study design and analysis workflow, labelled with the headings of Materials and Methods. Top band, the evaluation metrics and statistical rules used in all steps. (a) Study design and data: benchmark tasks and external cohorts. (b) Steps 1–2: metadata screen and body-masked image probes; the LIDC-IDRI example shows the full image, the background only and the silhouette (post hoc; CC BY 3.0). (c) Steps 3–5: external transfer, source of the signal and acquisition decoding. Bottom band, the targeted literature check

We queried TCIA on 28 October 2026 and retrieved metadata for 63,468 series from 33 selected collections, without downloading images: all TCGA and Clinical Proteomic Tumor Analysis Consortium (CPTAC) collections then listed (the listing did not include TCGA-GBM, TCGA-LGG or TCGA-HNSC) and six others with patient-level labels. Labels came from the Genomic Data Commons [80], retrieved through its application programming interface on 28 October 2026 (the data release was not recorded), from official clinical files or from collection membership. Stage was grouped as I–II versus III–IV with substages pooled, and grade as G1–G2 or low versus G3–G4 or high, other values being left out; the LIDC-IDRI tasks used patient-level diagnoses [81]. Candidate tasks were the stage and grade of each TCGA and CPTAC collection, the labels of the six other collections and three comparisons of TCGA collections listed in advance (lung histology, renal subtype and glioma grade, the last not formed because TCGA-GBM and TCGA-LGG were not listed); CPTAC lung adenocarcinoma versus squamous cell carcinoma was not formed as a task. Tasks needed at least 20 eligible patients per class. Of 52 candidate tasks, 26 qualified (19 CT and seven MRI; 2,775 unique patients from 17 collections) [82–98]. In two, class equalled collection: TCGA lung adenocarcinoma versus squamous cell carcinoma, and TCGA renal clear cell versus papillary carcinoma. For each patient we used the earliest study and its eligible series with the most images, excluding scouts, reformats, secondary captures and series with fewer than 10 images (Online Resource 1, Tables S1 and S2). Five external CT cohorts (four lung, 787 patients; one renal, 164 patients) were used for external testing, the lung cohorts in Steps 3 and 4, and are described under Step 3; one of them, NSCLC Radiogenomics, was also a screening task.

### Step 1: Metadata Screen

L2-regularized logistic regression (C = 1, balanced class weights) used six metadata groups: scanner vendor and model, software version, number of images, slice thickness and kernel parsed from the series text, body part, and description words after removal of label, diagnosis, lesion and site words. Collection names, identifiers, demographics and site were withheld, and encodings were fitted inside training folds. Each group was also evaluated alone. Where a contributing-site proxy existed, we fitted site-only, site-held-out and within-site analyses; the TCGA tissue-source institution may differ from the imaging site. Post hoc, labels planted at known effect sizes on the recorded fields measured the screen’s false-flag rate and its sensitivity to such associations (Online Resource 4, Table S12n). The command-line tool and a reproduction test are in Online Resource 2.

### Step 2: Body-Masked Image Probes

The 525 CT scans of the four flagged tasks were embedded with frozen CT-FM and Merlin [60, 61] and classified with linear probes, logistic-regression classifiers fitted on the features of these frozen (not retrained) encoders, with features standardized within training folds (Online Resource 1, Table S5). CT-FM was pretrained on Imaging Data Commons CT and may have seen some scans; Merlin was pretrained on abdominal CT outside TCIA. Besides the full image, the background-only input set every voxel inside a native-geometry body mask to −1,000 Hounsfield units (HU), and the post hoc silhouette set the mask to one uniform intensity and the exterior to −1,000 HU. Background-only scans keep the body outline, table, air noise and field of view, and the mask kept the largest connected body region, so detached parts such as arms kept their intensities (Online Resource 1, Fig. S1). Because CT-FM crops every input to the foreground box of the full image and Merlin pads or crops to a fixed size, background-only inputs also carry body extent and scan length. A separately fitted background probe shows that a signal is available, not that the full-image probe uses it; as a direct test, held-out scans of the thinner-slice class were slab-averaged to the other class’s median slice spacing and re-scored by the full-image probe, against matched in-plane smoothing. The planned composite designation of a task required a flagged full-image probe together with either a flagged background-only probe or a slab-averaging shift towards the thicker class of at least 0.05 whose 95% CI excluded 0 and which exceeded the shift under smoothing. The 15 unflagged CT tasks were probed the same way (725 scans), and the metadata and background-only AUCs of all 19 tasks were compared by a one-sided Spearman permutation test, with CT-FM as the main encoder; this secondary test and its rule were fixed after the flagged-task results.

### Step 3: External Transfer

Four lung probes (two encoders, full and background-only inputs) fitted on all 104 TCGA lung patients were applied without refitting to CPTAC lung (73 patients; one collection per class, like TCGA) [99, 100] and to three cohorts with both classes in one collection: NSCLC Radiogenomics (199) [101], NSCLC-Radiomics (203) [102, 103] and Lung-PET-CT-Dx (312) [104], keeping only adenocarcinomas and squamous cell carcinomas (large cell, small cell and unspecified histologies were left out). The last two were added under a second plan, and in Lung-PET-CT-Dx secondary captures chosen for 17 patients were replaced in a label-blind amendment. The renal probes were tested on C4KC-KiTS (164 patients with clear cell or papillary carcinoma in the label file of the 2019 Kidney Tumor Segmentation Challenge, pinned to one version) [105, 106]. We also examined metadata and reverse transfer. Post hoc checks covered shared scans, silhouettes, header fields, a body-size model (the mean cross-sectional area of the body mask), sex, country of birth, crossed test sets that took each class from a different cohort, the AUC with which the fixed probes separated two cohorts regardless of histology, and the power of each cohort to detect a transfer (Online Resource 4, Tables S9–S12 and S20; Online Resource 1, Table S18). A last post hoc check (R30), planned in writing before it was run, refitted each lung probe on 1,000 class-stratified bootstrap samples of the TCGA patients and scored CPTAC lung and NSCLC Radiogenomics with every refit, so that the external intervals include training variability (Online Resource 4, Table S20f).

### Step 4: Source of the Signal

Four post hoc experiments used the lung scans. First, lungs and tumours were segmented with TotalSegmentator [107], blind to labels, to build lungs-only and tumour-only inputs (the lungs-only input kept the voxels inside the five segmented lung lobes, including any tumour within them); the automatic tumour had to overlap the manual contour (Dice coefficient above 0.10) in at least 70% of NSCLC-Radiomics patients. Second, seven body-size, positioning and scan-extent measures (anteroposterior-to-lateral body ratio, subcutaneous fat area, arms beside the trunk, table height, centroid offset, scan length and lung volume) were modelled, and their linear associations were removed from the background embeddings, with a shuffled-measure placebo. Third, geometry was harmonized to 1 × 1 × 5 mm with a body-centred field and a lung-relative scan range. Fourth, a three-dimensional ResNet-18 [108] was trained from scratch on harmonized full or background images. All were applied to the same targets (Online Resource 1, Table S13; Online Resource 4, Table S14).

### Step 5: Acquisition Decoding

We tested whether manufacturer, slice spacing, reconstruction diameter, tube voltage and kernel could be decoded from the embeddings of 1,249 scans from 13 collections, pooled and within collection, with a shuffled-target control (Online Resource 1, Fig. S3).

### Targeted Literature Check

In a targeted, illustrative check, we searched four sources in October 2026 for studies predicting a flagged task from the images and rated their attention to acquisition, from no mention to a design controlling a class–site or class–scanner relationship. External testing, which the original protocol counted as control, was recorded separately after the first ratings, because an external test set can carry its own class–site association; both readings are reported. On 17 November 2026, the six records first assessed from abstracts were re-examined, and two were reassessed from full texts (Online Resource 1, Table S6, Fig. S4 and Table S19).

## Results

All results use the metrics and rules defined in Evaluation Metrics and Statistical Analysis: AUCs with 95% bootstrap CIs (macro one-versus-rest for multiclass tasks); a task or probe was flagged when the lower CI bound was at least 0.60 and *q* was below 0.05; and an external test met the CI rule when the lower CI bound exceeded 0.50, and transferred when the Holm-adjusted permutation *P* value was also below 0.05.

### Step 1: Metadata Screen

Four tasks were flagged: both collection-defined tasks and two of the 24 tasks defined within a collection (Table 2); seven of the 26 tasks had *q* below 0.05, three of which missed the CI criterion. Description words gave the highest single-group AUC in all four (0.80–0.85), but in the lung and LIDC-IDRI tasks scanner, body part or image count alone also reached 0.75–0.79 (Online Resource 1, Fig. S6). Concrete differences lay behind the two within-collection flags: in CPTAC pancreatic stage, patients with Polish-language series descriptions made up 15 of the 21 late-stage patients, and in LIDC-IDRI, patients with pulmonary metastases had wider slice spacing (median, 2.5 against 1.25 mm) and more often a contrast agent recorded in the image header (86% against 49%) (Online Resource 1, Table S21). The renal tissue-source institution alone reached AUC 0.938 (95% CI, 0.904–0.966). With whole institutions held out, the pooled out-of-fold AUC of the metadata model fell to 0.247 (95% CI, 0.155–0.353), below all 200 values of a permutation null; because six of the nine institutions, with 200 of the 259 patients, contributed only one class, this value mainly reflects score shifts between institutions (held-out institutions with only clear cell carcinomas received higher papillary scores) rather than ranking within an institution. In TCGA lung, the within-site AUC was 0.703 (95% CI, 0.530–0.822; *P* = 0.04, *q* = 0.19 across 17 within-group tests).

**Table 2.** The four tasks flagged by the metadata screen.

| **Classification task** | **Patients (class sizes)** | **AUC (95% CI)** | ***q*** |
|---|---|---|---|
| TCGA renal clear cell vs papillary carcinoma | 259 (236 / 23) | 0.846 (0.759–0.921) | 0.0065 |
| CPTAC pancreatic ductal adenocarcinoma stage | 68 (47 / 21) | 0.840 (0.734–0.923) | 0.0065 |
| TCGA lung adenocarcinoma vs squamous cell carcinoma | 104 (67 / 37) | 0.827 (0.745–0.901) | 0.0065 |
| LIDC-IDRI primary lung cancer vs pulmonary metastases | 94 (43 / 51) | 0.790 (0.695–0.875) | 0.0065 |

AUC, area under the receiver operating characteristic curve; CI, confidence interval; CPTAC, Clinical Proteomic Tumor Analysis Consortium; LIDC-IDRI, Lung Image Database Consortium and Image Database Resource Initiative; TCGA, The Cancer Genome Atlas. The 26-task results and class sizes are in Online Resource 1, Table S15. Class sizes in the order of the task name; for stage, early (I–II) / late (III–IV). All four raw *P* values are the smallest attainable with 999 permutations (0.001).

The four flags held with stricter technical fields, other series rules, 20 further cross-validation seeds and thresholds of 0.60–0.65. Two tasks were borderline: LIDC-IDRI benign versus malignant and TCGA-LIHC grade were flagged at a threshold of 0.55 and under 8 and 7 of the 20 seeds, and an exploratory gradient-boosting variant, not used for flags, would have flagged the former (lower bound 0.641; Online Resource 4, Tables S7 and S20; Online Resource 1, Table S21). With synthetic labels planted on the recorded fields, the screen flagged one of 240 null tasks and detected 80% of planted associations whose true AUC was about 0.79 (100 patients) or 0.72 (250 patients). Two of the four flags were collection-defined tasks that a cross-tabulation of class by collection also finds; the screen added two of the 24 within-collection tasks. The released tool reproduced both collection-defined tasks exactly and gave 0.843 against 0.840 for CPTAC pancreatic stage.

### Step 2: Body-Masked Image Probes

The background-only input was flagged in two of the four tasks (Fig. 2). In TCGA lung, Merlin reached 0.821 (95% CI, 0.738–0.893) on the background and 0.763 (95% CI, 0.667–0.852) on the full image; the CT-FM background fell just short of the flag (lower bound 0.5995). The Merlin background signal held within contributing site (0.787; 95% CI, 0.682–0.881) and with whole sites held out (0.690; 95% CI, 0.570–0.799), whereas the silhouette reached only 0.571, so the signal was not captured by the body silhouette. The slab-averaging test gave little evidence that the full-image lung probe used the same signal. In LIDC-IDRI primary lung cancer versus pulmonary metastases, background-only AUCs were 0.719 (CT-FM) and 0.726 (Merlin); with one scanner vendor held out, all four image probes fell to 0.40–0.47, and the sex and age records alone reached 0.810, mostly through their missing values (missingness alone, 0.744). Not all image flags were robust. In a bootstrap that refitted every model, the lower percentiles of the four metadata flags (0.64–0.72) and of the TCGA lung Merlin background flag (0.618) stayed above 0.60, whereas those of the TCGA lung Merlin full-image flag (0.580), the LIDC-IDRI CT-FM full-image flag (0.563) and the two LIDC-IDRI background flags (0.505 and 0.535) fell below it (Online Resource 4, Tables S7, S10 and S12); with Bonferroni-adjusted 98.75% CIs and Benjamini–Hochberg correction over all 16 encoder–input tests, the LIDC-IDRI CT-FM background flag was also lost (Online Resource 4, Table S12b). In LIDC-IDRI, slab-averaging thin scans shifted the CT-FM full-image probe towards pulmonary metastases by 0.071 more than matched smoothing (95% CI, 0.033–0.112). No image probe was flagged in the renal subtype or pancreatic stage task. The planned composite designation was met by TCGA lung with Merlin and by LIDC-IDRI with CT-FM (Online Resource 4, Table S12c); both rest on full-image flags whose lower refit percentiles fell below 0.60 (0.580 and 0.563).

**Fig. 2.**
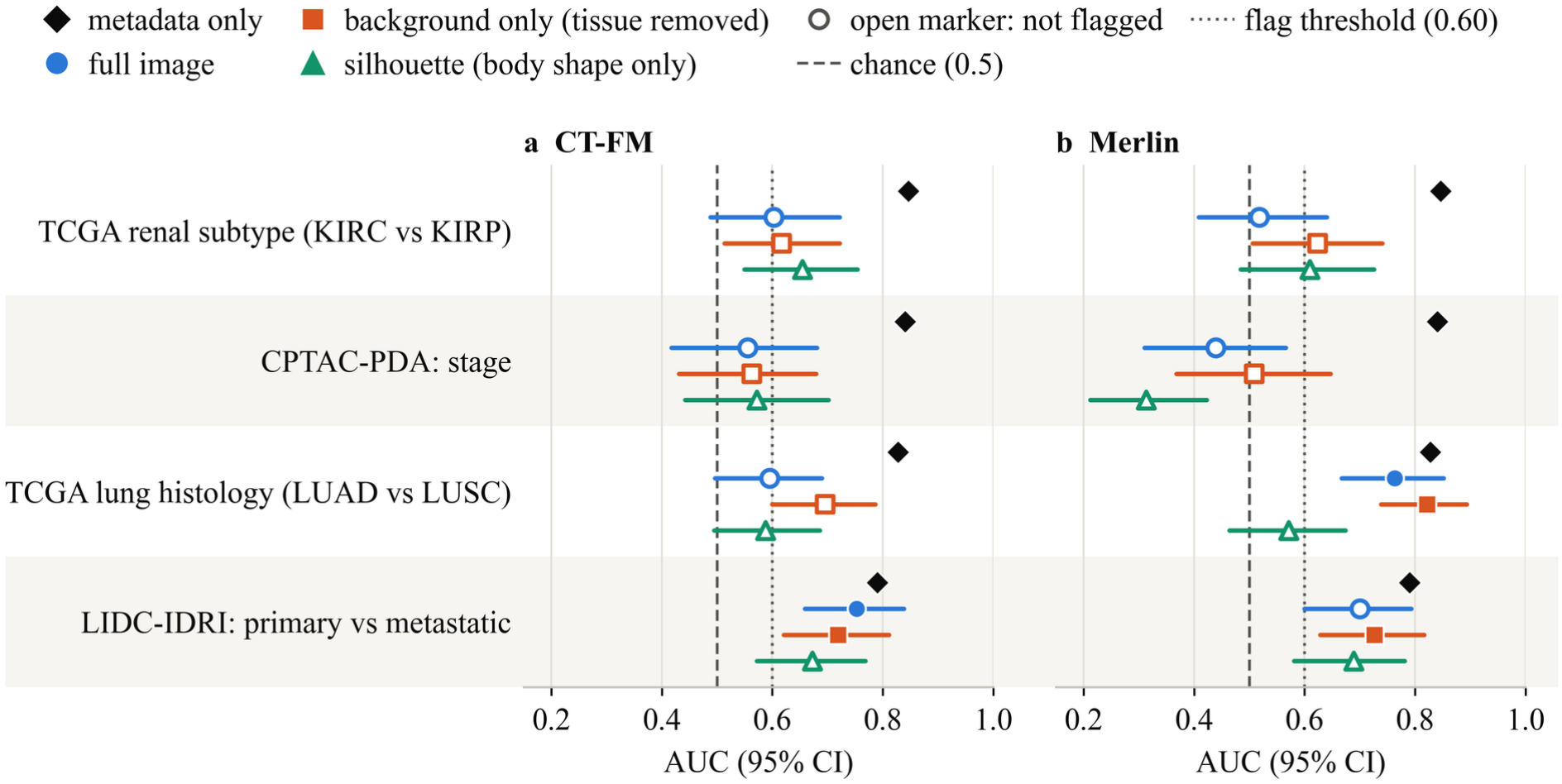
Image probes in the four flagged tasks. AUC with 95% CI of linear probes on CT-FM (a) and Merlin (b) embeddings of the full image, the background only (intensities inside the body mask replaced by air) and the silhouette (the body mask at one uniform intensity; post hoc). Diamonds, metadata-only AUC on the same patients. Filled markers, flagged probes (lower CI bound ≥ 0.60 and *q* < 0.05; *q*, Benjamini– Hochberg-adjusted permutation *P* value)

Among the 15 unflagged CT tasks (724 of 725 scans embedded), no background probe was flagged; because the image test needs a true AUC of about 0.70–0.79 at these class sizes (Online Resource 1, Table S8; Online Resource 4, Table S12a), weaker image-level signals cannot be excluded. In the secondary analysis across the 19 tasks, metadata and background AUCs correlated for CT-FM (Spearman ρ = 0.51, one-sided *P* = 0.014), but so did the silhouette control (ρ = 0.48, *P* = 0.019); without the four flagged tasks the correlation largely disappeared (ρ = 0.19), and it was not clear for Merlin (ρ = 0.32, *P* = 0.09) or across 11 groups of tasks that share no patients (*P* = 0.057) (Online Resource 1, Tables S16 and S17; Online Resource 4, Table S20).

### Step 3: External Transfer

Under either rule, external discrimination occurred only in CPTAC lung (Table 3), where histology coincides with collection: three of the four probes met the CI rule, and the two Merlin probes also met the CI-and-permutation rule (full image, AUC 0.695, 95% CI, 0.570–0.809, raw *P* = 0.002, Holm-adjusted *P* = 0.036; background, 0.739, 95% CI, 0.610–0.855, raw *P* < 0.001, adjusted *P* = 0.003).

**Table 3.**
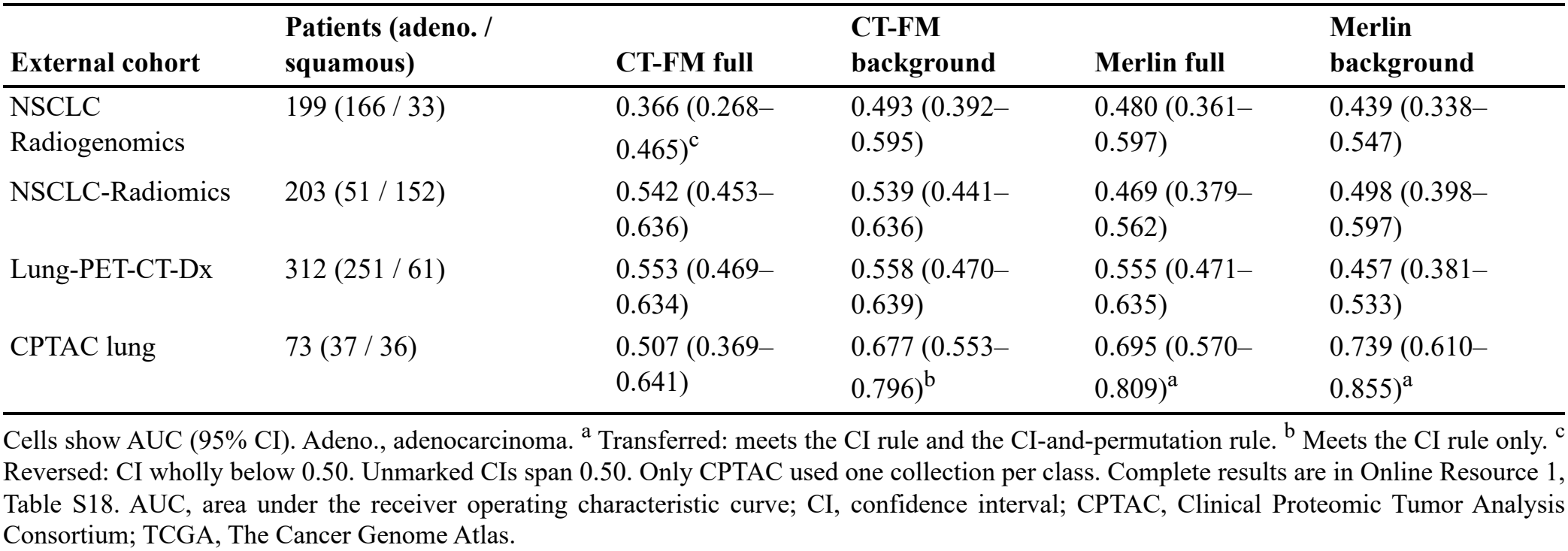
Fixed TCGA lung histology probes evaluated in four external cohorts.

| **External cohort** | **Patients (adeno. / squamous)** | **CT-FM full** | **CT-FM background** | **Merlin full** | **Merlin background** |
|---|---|---|---|---|---|
| NSCLC Radiogenomics | 199 (166 / 33) | 0.366 (0.268–0.465)<sup>c</sup> | 0.493 (0.392–0.595) | 0.480 (0.361–0.597) | 0.439 (0.338–0.547) |
| NSCLC-Radiomics | 203 (51 / 152) | 0.542 (0.453–0.636) | 0.539 (0.441–0.636) | 0.469 (0.379–0.562) | 0.498 (0.398–0.597) |
| Lung-PET-CT-Dx | 312 (251 / 61) | 0.553 (0.469–0.634) | 0.558 (0.470–0.639) | 0.555 (0.471–0.635) | 0.457 (0.381–0.533) |
| CPTAC lung | 73 (37 / 36) | 0.507 (0.369–0.641) | 0.677 (0.553–0.796)<sup>b</sup> | 0.695 (0.570–0.809)<sup>a</sup> | 0.739 (0.610–0.855)<sup>a</sup> |

Cells show AUC (95% CI). Adeno., adenocarcinoma. ^a^ Transferred: meets the CI rule and the CI-and-permutation rule. ^b^ Meets the CI rule only. ^c^ Reversed: CI wholly below 0.50. Unmarked CIs span 0.50. Only CPTAC used one collection per class. Complete results are in Online Resource 1, Table S18. AUC, area under the receiver operating characteristic curve; CI, confidence interval; CPTAC, Clinical Proteomic Tumor Analysis Consortium; TCGA, The Cancer Genome Atlas.

The CT-FM background met the CI rule alone (0.677; raw *P* = 0.004, adjusted *P* = 0.079); this verdict depends on the Holm family, because across the 12 tests of the first plan its adjusted *P* value would have been 0.044. All other raw *P* values were at least 0.06, the CT-FM full image was reversed on NSCLC Radiogenomics, and none of the four renal probes transferred to C4KC-KiTS (AUCs 0.46–0.60, all CIs including 0.50). The Merlin background AUC of 0.739 is the highest of the 16 lung probe–cohort AUCs and comes from one 73-patient cohort, which at a true AUC of 0.65 had a probability of only 0.617 of meeting the CI rule. It exceeded the AUCs of the three other cohorts by 0.24– 0.30 (all CIs excluding 0, uncorrected), and each of these larger cohorts would have met the CI rule with a probability of 0.78–0.96 at a true AUC of 0.65 and of at least 0.996 at 0.739, an upper-end value because it is the highest of 16 AUCs (Online Resource 4, Tables S14 and S20; Online Resource 1, Tables S18 and S21). When the probes were refitted on 1,000 bootstrap samples of the TCGA patients, the Merlin background probe still separated the CPTAC collections in every refit (median AUC 0.696; 2.5th–97.5th percentiles, 0.607–0.747; joint interval including CPTAC resampling, 0.545–0.822), and the Merlin full-image probe was also robust by the rule fixed in the plan (median 0.682; joint interval, 0.509–0.815), whereas the CT-FM probes were not (background median 0.606; joint interval, 0.430– 0.755); on NSCLC Radiogenomics all four medians were 0.43–0.50 (Online Resource 4, Table S20f).

Several results do not fit a single explanation. The full-image probes also failed on the three other cohorts, and probes fitted within them reached only 0.42–0.64; within CPTAC, background probes reached 0.448 (CT-FM) and 0.604 (Merlin). The TCGA metadata model, header fields and the body-size model did not transfer to CPTAC, whereas the silhouettes had CIs above 0.50 (0.637 and 0.676). CPTAC’s own metadata separated its classes (AUC 0.700; 95% CI, 0.575–0.810), and its two collections drew mainly on the same countries of birth (Poland, Ukraine and the United States) in different proportions. In the reverse direction, 2 of 12 probes fitted on a target had CIs above 0.50 on the TCGA source (uncorrected): a CT-FM background probe fitted on NSCLC Radiogenomics, which came from two institutions with different class mixes (site alone, AUC 0.633), reached 0.705 (95% CI, 0.602–0.798), and a Merlin full-image probe fitted on CPTAC reached 0.627 (95% CI, 0.514–0.733). Within sex, the CPTAC estimates kept CIs above 0.50; within country of birth, a weak proxy for source, the background estimates fell to 0.652 (CT-FM) and 0.660 (Merlin) and their CIs included 0.50, the CT-FM silhouette fell to 0.508, and the 17 patients without a recorded country, 14 of them with squamous cell carcinoma, formed their own group (Online Resource 4, Tables S9–S12; Online Resource 1, Table S18).

Crossed test sets showed how assembly alone can move external discrimination (Fig. 3). Regardless of histology, the fixed background-only probes separated the two source cohorts, with CIs excluding 0.50, in 5 (CT-FM) and 3 (Merlin) of the 6 cohort pairs. Test sets that took their adenocarcinomas from one cohort and their squamous cell carcinomas from another therefore had CIs above 0.50 in 6 and 5 of 12 and below 0.50 in 2 each, whereas the cohorts with both classes in one collection had none above 0.50. This mechanism cannot be tested within CPTAC, where class equals collection.

**Fig. 3.**
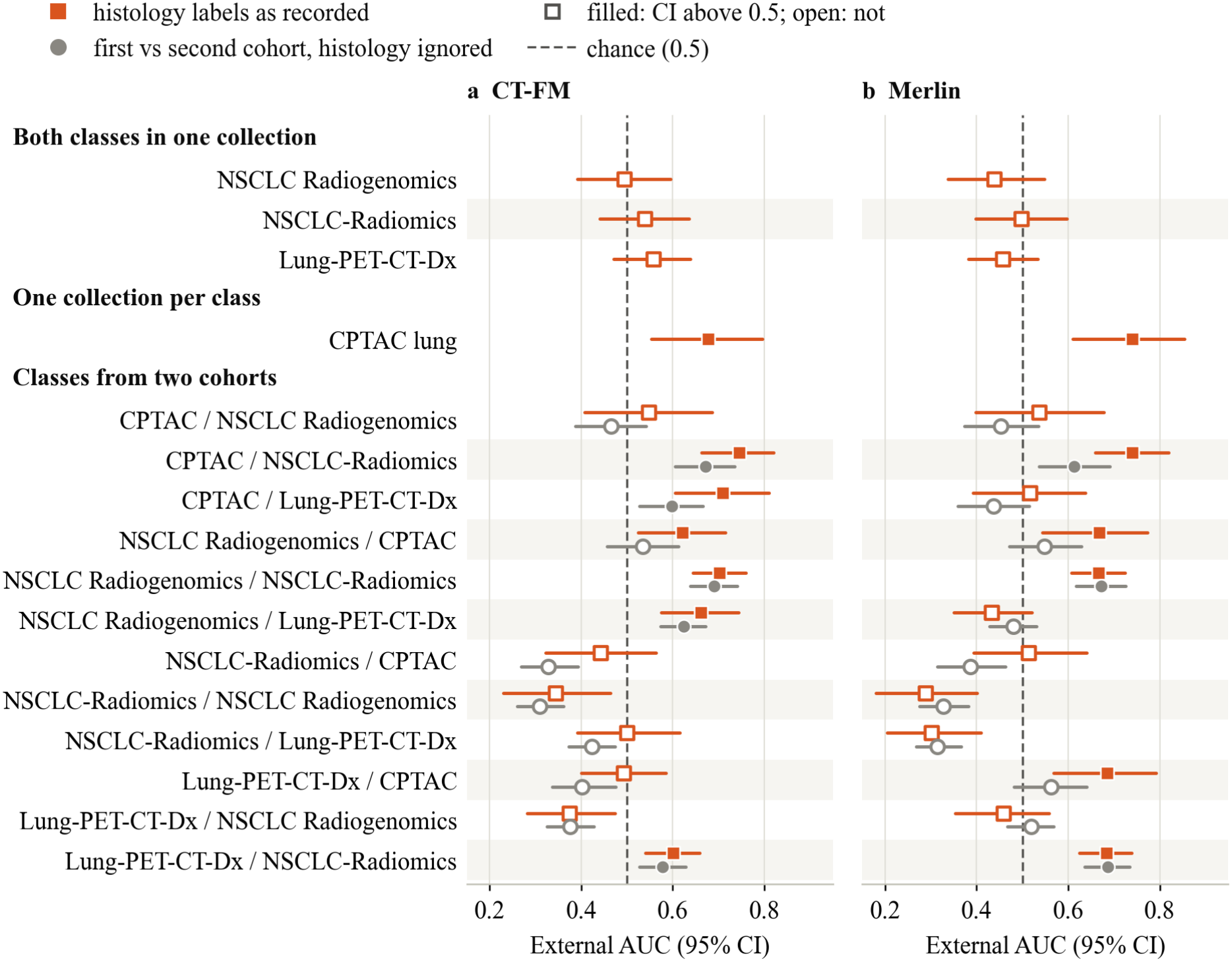
External AUC of the fixed TCGA background-only lung probes by how the test set was assembled (post hoc); CT-FM (a) and Merlin (b). Squares, AUC with 95% CI with the histology labels as recorded; circles, AUC for separating the first cohort from the second whatever the histology, the expected AUC of a crossed test set with histology permuted within each cohort. In the 12 crossed test sets, the adenocarcinomas came from the first named cohort and the squamous cell carcinomas from the second

### Step 4: Source of the Signal

Lung, body-measure and harmonized-background inputs carried part of the signal; tumour-only inputs stayed near chance, which cannot distinguish a weak CT signal of histology from a whole-volume pipeline that reads small lesions poorly. The automatic tumour overlapped the manual contour in 76% of the 203 NSCLC-Radiomics patients (median Dice coefficient 0.71). In TCGA, the lungs-only CT-FM probe, whose input included any tumour within the lungs, reached 0.699 (95% CI, 0.606–0.794; *P* = 0.004), also within site, whereas the tumour-only probes reached 0.574 (CT-FM) and 0.563 (Merlin). Externally, the tumour-only Merlin probe had a CI above 0.50 on Lung-PET-CT-Dx (0.611; 95% CI, 0.523–0.698; adjusted *P* = 0.065) (Fig. 4), and a tumour-only CT-FM probe fitted within that cohort reached 0.650 (95% CI, 0.576–0.717), so lesion-restricted inputs carried some signal in some settings (Online Resource 1, Table S13).

**Fig. 4.**
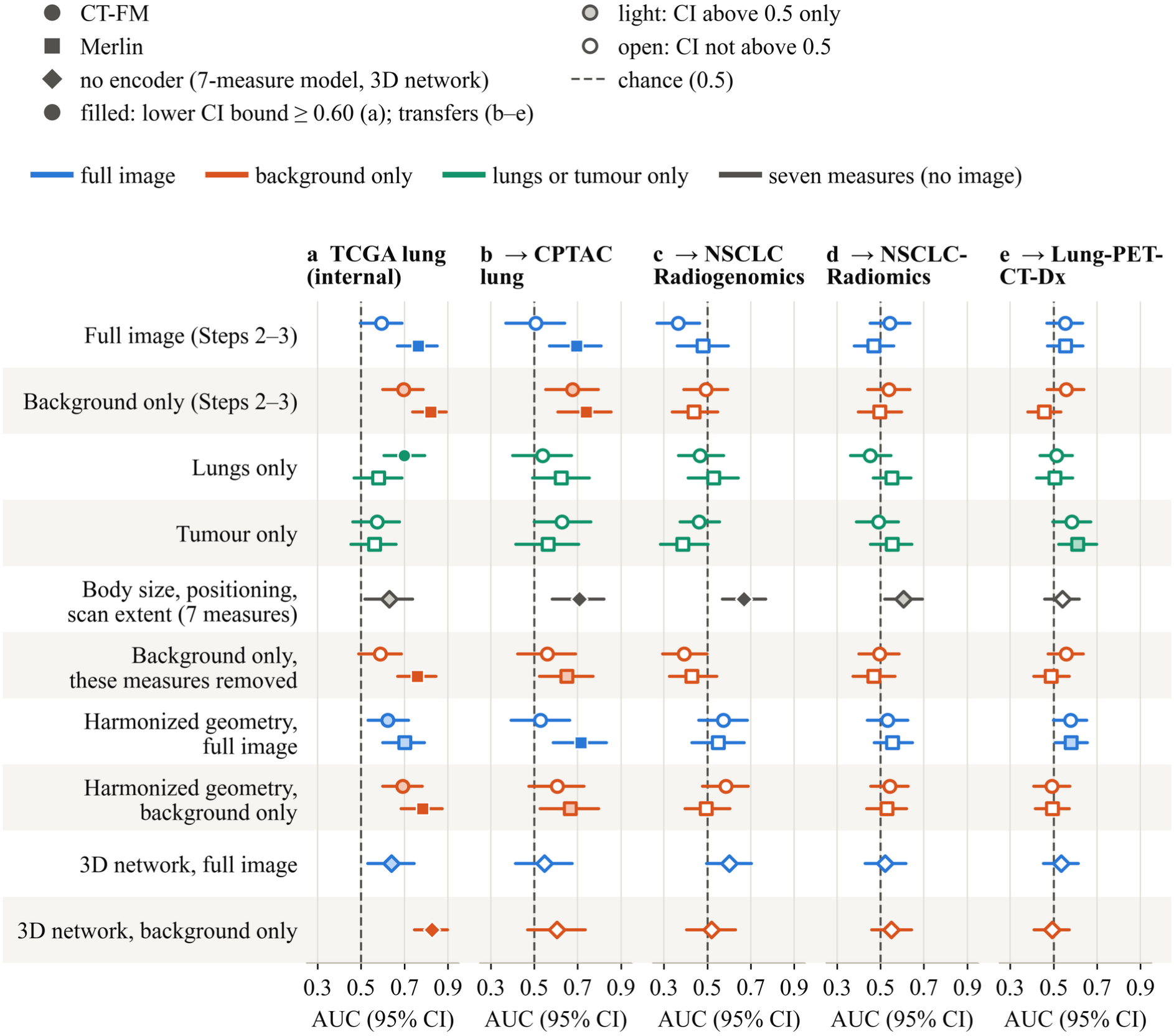
Experiments on the source of the signal after body masking in lung histology (Step 4; post hoc). AUC with 95% CI within TCGA lung by cross-validation (a) and for the TCGA models applied to CPTAC lung (b), NSCLC Radiogenomics (c), NSCLC-Radiomics (d) and Lung-PET-CT-Dx (e). The seven measures are body size, positioning and scan extent. In b–e, filled markers show transfer (external CI above 0.50 and Holm-adjusted *P* < 0.05)

The model of body-size, positioning and scan-extent measures predicted histology in TCGA (0.630; 95% CI, 0.518–0.738) but not within site (0.564; 95% CI, 0.389– 0.723), and transferred to CPTAC (0.708; adjusted *P* = 0.012) and NSCLC Radiogenomics (0.669; adjusted *P* = 0.011), with a CI above 0.50 on NSCLC-Radiomics (0.606). Scan length was the strongest single measure in TCGA (AUC 0.686), and lung volume was higher in squamous cell carcinoma in all five cohorts (AUC, 0.565– 0.709; CIs including 0.50 in two). Removing the measures from the embeddings lowered the Merlin background AUC on CPTAC from 0.739 to 0.650 (95% CI, 0.524–0.771; paired difference 0.089; 95% CI, 0.027–0.160), more than in 196 of 200 shuffled placebos (*P* = 0.025); because the placebo median also fell, to 0.716, the reduction attributable to the measures was about 0.066, roughly a quarter of the 0.239 by which the original AUC exceeded chance. The adjusted probe still met the CI rule but no longer transferred (raw *P* = 0.013, Holm-adjusted *P* = 0.121). The measures thus explain part of the CPTAC association, about a quarter of its excess over chance; the categorical reading fixed in advance, that they accounted for the Merlin transfer, rests on this loss of significance rather than of effect and is not used for inference, and it does not apply to CT-FM, whose background probe had not transferred before adjustment (Online Resource 1, Tables S13e and S13h; Online Resource 4, Table S14).

At harmonized geometry, which kept the lung’s craniocaudal range, the TCGA background probes reached 0.692 (CT-FM) and 0.784 (Merlin), but on CPTAC they reached 0.606 and 0.667 and did not transfer (adjusted *P* = 0.713 and 0.108; the Merlin probe still met the CI rule). The planned reading classes this as a reduced signal, but the paired differences from native geometry had CIs including 0 (Merlin 0.073, 95% CI, −0.036 to 0.191; CT-FM 0.071, 95% CI, −0.077 to 0.223; Online Resource 4, Table S14a); the harmonized Merlin full-image probe transferred to CPTAC (0.715; adjusted *P* = 0.010). A network trained from scratch reached 0.827 on backgrounds and 0.640 on full images (paired difference 0.187; 95% CI, 0.092–0.290) and did not transfer. Within site, 7 of 17 Step 4 models kept CIs above 0.50, including the Merlin background probes and the network trained on backgrounds (CIs only; Online Resource 4, Table S14). Because CPTAC was also the test set for these models, their CPTAC results are exploratory.

### Step 5: Acquisition Decoding

As expected from the retained table and field of view, background embeddings predicted manufacturer, kernel and reconstruction diameter with pooled AUCs above 0.90 (manufacturer within collection, 0.965 and 0.937; shuffled targets, 0.44–0.55; Online Resource 1, Fig. S3 and Table S21).

### Targeted Literature Check

In this targeted check, thirteen studies were included from 895 records and their reference lists. Of the nine assessed in full text, three met the original criterion, which counted testing at another institution, and none met the revised criterion of controlling a class–site or class–scanner relationship; all four kidney studies tested externally on the TCGA kidney collections (Online Resource 1, Table S19). Table 4 sets the best published results beside the baselines of this study as context, and no inference about the published models follows from it: the published values come from other cohorts, class definitions and metrics, three from abstracts or a secondary summary, and the image baselines of this study were well below them. On LIDC-IDRI benign versus malignant, background-only AUCs were 0.53–0.58, whereas the CT-FM full-image probe reached 0.74.

**Table 4.** Published results on the flagged benchmarks and on LIDC-IDRI benign versus malignant, set beside the baselines of this study.

| **Benchmark task** | **Best published results (study)** | **Metadata only** | **Full image, CT-FM / Merlin** | **Background only, CT-FM / Merlin** |
|---|---|---|---|---|
| TCGA renal clear cell vs papillary carcinoma (flagged) | AUC 0.855 on TCIA, five subtypes [64]; macro AUC 0.88 on TCGA kidney, three classes [65]; macro AUC 0.813 on TCIA, four classes [66] | 0.846 | 0.603 / 0.518 | 0.617 / 0.624 |
| CPTAC pancreatic ductal adenocarcinoma stage (flagged) | No study identified | 0.840 | 0.555 / 0.440 | 0.563 / 0.509 |
| TCGA lung adenocarcinoma vs squamous cell carcinoma (flagged) | AUC 0.955 on TCGA<sup>a</sup> [67]; best test AUC 0.97 on public collections [68] | 0.827 | 0.595 / 0.763 | 0.696 / 0.821 |
| LIDC-IDRI primary lung cancer vs pulmonary metastases (flagged) | Three classes (benign, primary, metastatic): cross-validation error 7.70% [69]; accuracy 97.10% [71] | 0.790 | 0.753 / 0.700 | 0.719 / 0.726 |
| LIDC-IDRI benign vs malignant (not flagged) | AUC 0.877 [70]; AUC 0.753<sup>a</sup> [75]; AUC 0.677 with and 0.780 without contrast [72]; AUC 0.66<sup>a</sup> [74]; accuracy 77.52% [73]; 10-fold cross-validation error 4.59% [69] | 0.688 | 0.737 / 0.619 | 0.579 / 0.527 |

<sup>a</sup> Reported in an abstract or a secondary summary. Published values are as reported, for other cohorts, data splits, class definitions and metrics, and do not form a head-to-head comparison. Values of this study are cross-validated AUCs within each benchmark; the metadata-only model used no image, and background-only inputs had intensities inside the body mask replaced by air. AUC, area under the receiver operating characteristic curve; CPTAC, Clinical Proteomic Tumor Analysis Consortium; LIDC-IDRI, Lung Image Database Consortium and Image Database Resource Initiative; TCGA, The Cancer Genome Atlas. Study-level details and acquisition ratings are in Online Resource 1, Table S19; complete image-probe results are in Tables S8 and S16.

## Discussion

In this study, we screened 26 public cancer imaging tasks with acquisition metadata, probed the flagged CT tasks after body masking and tested fixed probes on external cohorts. The central observation is that a probe with no access to the intensities inside the segmented body passed an external test: a Merlin background-only probe trained on TCGA separated the two CPTAC lung collections, which coincide with histology (AUC 0.739), under both rules and in every refit on resampled training data. It is a single observation in one 73-patient cohort, the highest of 16 probe–cohort AUCs, but it shows that external discrimination is not, by itself, evidence that a model uses tumour information. The same holds for high discrimination on these benchmarks, where metadata alone, without any image, reached AUCs of 0.79–0.85 on the flagged tasks.

### Competing explanations of the external result

Why the probe transferred to CPTAC remains unresolved. Assembly: CPTAC, like TCGA, takes each class from its own collection, and the fixed probes separated cohorts regardless of histology, so a test set assembled from separate sources can produce above- or below-chance AUCs. Body size, positioning and scan extent: these measures reproduced the CPTAC association and also transferred to NSCLC Radiogenomics, and the silhouettes had CIs above 0.50 in CPTAC although they carried little of the internal signal, which suggests body extent or lung volume rather than the table or air; within country of birth, however, the CT-FM silhouette fell to 0.508. These measures mix patient traits with acquisition choices: lung volume reflects breath-hold and coverage as well as disease, and scan length is a protocol decision. Patient characteristics: lung volume was higher in squamous cell carcinoma in all five cohorts (CIs including 0.50 in two). This may reflect sex and body size, as patients with squamous cell carcinoma were more often men (TCGA 57% against 42%, CPTAC 69% against 61%, NSCLC Radiogenomics 79% against 58%; Online Resource 4, Table S11); heavier smoking, which is more strongly associated with squamous cell carcinoma [109], and smoking-related hyperinflation; or inspiratory level and scan coverage. None of these was measured or adjusted for, although within sex the CPTAC estimates kept CIs above 0.50. The lungs-only CT-FM probe reached 0.699 in TCGA, but its input included any tumour within the lungs.

Where the scan range is set by the lungs, scan length follows lung height and would carry such a patient correlate to new data; staging scans that extend to the adrenal glands or are part of chest–abdomen–pelvis or PET/CT examinations weaken this link. Domain proximity: the full-image probes also failed on the three other cohorts, probes fitted within those cohorts performed poorly, and in the reverse direction 2 of 12 target-fitted probes, one of them a background probe from NSCLC Radiogenomics, had CIs above 0.50 on TCGA, so CPTAC may simply be the target most similar to TCGA in scanners, protocols and patients. One form of proximity is acquisition aligned with class: slice thickness differed by class in the same direction in TCGA and CPTAC and in the opposite direction in NSCLC Radiogenomics, where the CT-FM full-image probe was reversed (Online Resource 1, Fig. S2). The TCGA-fitted metadata and header-field models did not transfer to CPTAC, although CPTAC’s own metadata separated its classes, so a purely scanner-based explanation is not supported but not excluded. The evidence rests on one positive 73-patient cohort, and none of these analyses was planned before the first results.

### Comparison with previous work

Masking studies in radiographs and fundus photographs showed that classifiers can work without the region of interest [43–45], sanity tests showed that a pancreatic cancer CT classifier could perform well for the wrong reasons [110], and combining datasets from different hospitals can create correlations between disease and hospital [35]; this study extends such tests to frozen CT foundation-model features, screens many public tasks before download and tests fixed probes externally. Foundation-model features retain dataset identity [15], and the fixed probes here separated source cohorts regardless of histology, which is how assembly can move an external AUC. Earlier work estimated generalization without external data [48], and the closest precedent in lung CT found that header fields predicted malignancy as well as frozen features did and that both failed externally [51]. Here a background-only probe passed an external test on the one cohort assembled like its training data and failed on three assembled differently. Those three also differed from TCGA in scan purpose and population, and with one cohort of each kind assembly cannot be separated from these differences; the crossed test sets show only that assembly alone can move an external AUC above or below chance (Fig. 3). A passed external test should therefore be read together with how its test set was assembled.

### Different kinds of non-tumour signal

The non-tumour signals were of different kinds, with different consequences for benchmark users. In both collection-defined tasks, class equalled collection, and in the renal task the tissue-source institution alone reached 0.938; the pancreatic and LIDC-IDRI flags reflected language, slice-spacing and contrast differences between classes. Patients with pulmonary metastases have a known primary cancer elsewhere, and their more frequent contrast and wider slice spacing are consistent with staging or surveillance protocols, so the LIDC-IDRI flag reflects an indication-driven protocol difference; its image signal did not survive holding out a scanner vendor. Assembly and site artefacts invalidate a benchmark as a test of tumour biology; care-pathway differences may be legitimate clinically but not in such a benchmark; and patient-level correlates are confounding that a model can carry to new data.

### Implications for benchmark users

The metadata screen is cheap and found these associations before download, but its incremental yield over a cross-tabulation of class by collection and site was two of 24 within-collection tasks, and a negative screen does not certify a benchmark. Table 5 places it as the first step of an audit sequence that ends with external cohorts whose classes come from comparable sources, tested with a permutation test and checked for assembly.

**Table 5.**
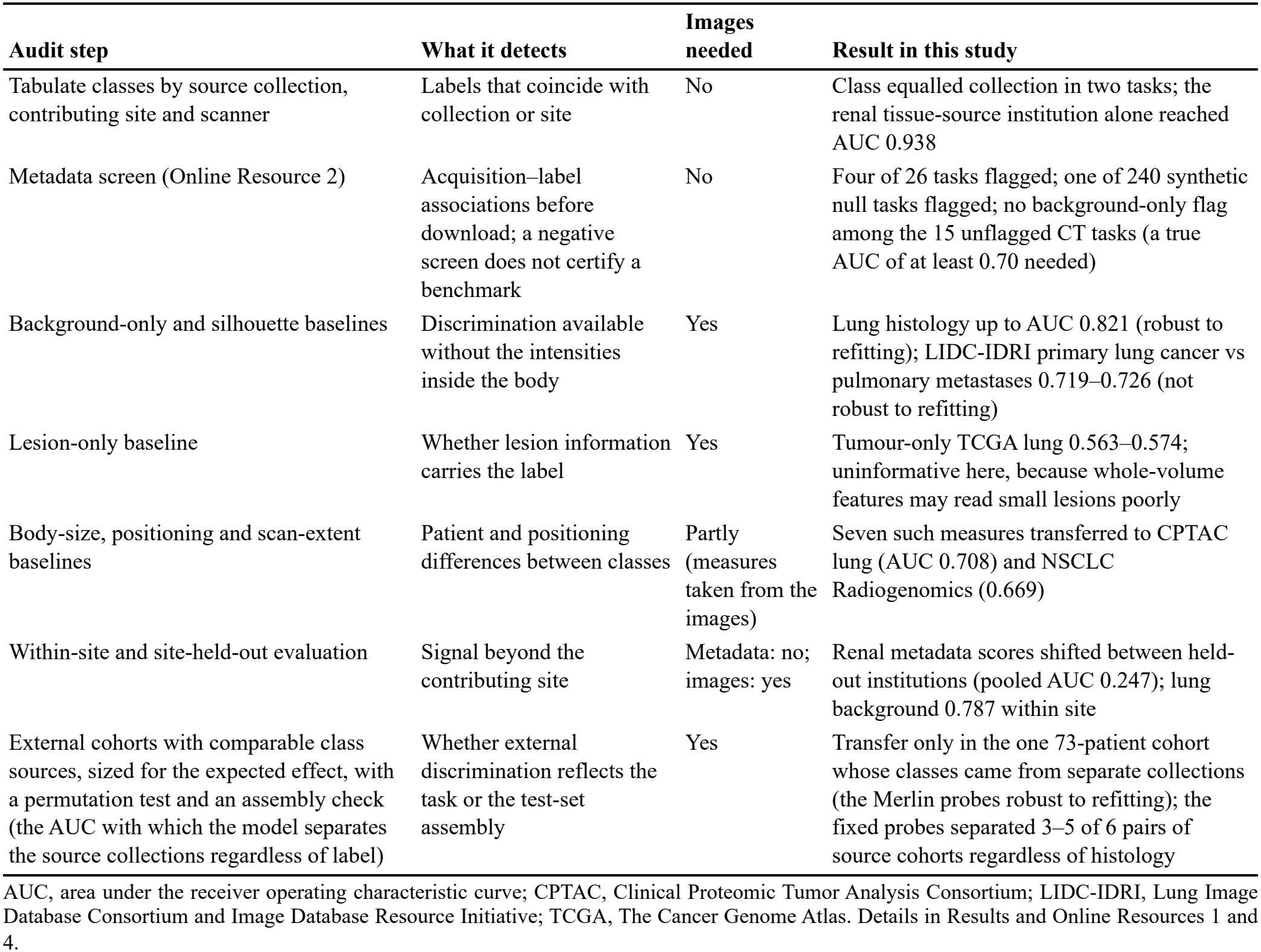
An audit sequence for public imaging benchmarks, with the corresponding results of this study.

| **Audit step** | **What it detects** | **Images needed** | **Result in this study** |
|---|---|---|---|
| Tabulate classes by source collection, contributing site and scanner | Labels that coincide with collection or site | No | Class equalled collection in two tasks; the renal tissue-source institution alone reached AUC 0.938 |
| Metadata screen (Online Resource 2) | Acquisition–label associations before download; a negative screen does not certify a benchmark | No | Four of 26 tasks flagged; one of 240 synthetic null tasks flagged; no background-only flag among the 15 unflagged CT tasks (a true AUC of at least 0.70 needed) |
| Background-only and silhouette baselines | Discrimination available without the intensities inside the body | Yes | Lung histology up to AUC 0.821 (robust to refitting); LIDC-IDRI primary lung cancer vs pulmonary metastases 0.719–0.726 (not robust to refitting) |
| Lesion-only baseline | Whether lesion information carries the label | Yes | Tumour-only TCGA lung 0.563–0.574; uninformative here, because whole-volume features may read small lesions poorly |
| Body-size, positioning and scan-extent baselines | Patient and positioning differences between classes | Partly (measures taken from the images) | Seven such measures transferred to CPTAC lung (AUC 0.708) and NSCLC Radiogenomics (0.669) |
| Within-site and site-held-out evaluation | Signal beyond the contributing site | Metadata: no; images: yes | Renal metadata scores shifted between held-out institutions (pooled AUC 0.247); lung background 0.787 within site |
| External cohorts with comparable class sources, sized for the expected effect, with a permutation test and an assembly check (the AUC with which the model separates the source collections regardless of label) | Whether external discrimination reflects the task or the test-set assembly | Yes | Transfer only in the one 73-patient cohort whose classes came from separate collections (the Merlin probes robust to refitting); the fixed probes separated 3–5 of 6 pairs of source cohorts regardless of histology |

AUC, area under the receiver operating characteristic curve; CPTAC, Clinical Proteomic Tumor Analysis Consortium; LIDC-IDRI, Lung Image Database Consortium and Image Database Resource Initiative; TCGA, The Cancer Genome Atlas. Details in Results and Online Resources 1 and 4.

### Practical message for clinicians

These results come from whole-volume features of frozen encoders, whose tumour-only probes stayed near chance; lesion-centred or fine-tuned models may read the lesion better and depend less on the background, although the network trained from scratch also learned from background-only inputs. With that caveat, for radiologists and oncologists who assess imaging AI models, the results translate into three questions. First, how were the test patients assembled? When each diagnosis comes from a different hospital, collection or protocol, a test can reward differences in source rather than in the tumour: here, metadata alone reached AUCs of 0.79–0.85 in 4 of 26 public tasks, and a whole-volume classifier given only the CT outside the segmented body reached 0.74 in one 73-patient external cohort assembled like its training data. Second, were non-tumour baselines reported? If acquisition metadata, background-only images or simple measures of body size, positioning and scan extent reach a similar AUC, the reported accuracy cannot by itself be taken as evidence of tumour reading. Third, has the tool been tested on a consecutive cohort from the intended-use population, in which every diagnosis was reached through the same pathway, together with non-tumour baselines, and is it monitored when scanners and protocols change [26, 27]? Accuracy that holds within site and scanner is a necessary but not a sufficient check: here, the background signal persisted within contributing site. Some non-tumour signals may be clinically real, such as differences in sex, body size or lung volume, or in care pathway, but a tool that relies on them may act as a marker of a particular referral population rather than a reader of tumour histology, and may fail where that population differs. Clinicians who contribute cases to public archives can help by recording acquisition and referral details with each case.

### Limitations and future research

This study has limitations. The 33 collections were selected for their labels and do not represent TCIA, archive metadata are incomplete, slice thickness and kernel could often not be parsed, and one series rule was used; by series description, it chose a chest-only series for 13 of 259 renal and 5 of 68 pancreatic patients, tasks in which no image probe was flagged. The CIs are conditional on the fitted models, and borderline decisions, including the LIDC-IDRI background flags, changed with refitting, seeds or a stricter multiplicity correction. Most analyses beyond the screen and the flagged-task probes were post hoc, the transfer tests were planned after the internal results, CPTAC was reused as a test set for the Step 4 models, and plan dates before 5 November 2026 are not independently time-stamped. The site measures are proxies; in TCGA lung, one institution contributed 38 of the 67 adenocarcinomas and another only squamous cell carcinomas. Masks were checked visually in two scans per task, residual tissue outside the mask was not quantified, the background keeps the table, and the harmonized inputs kept the lung range. The encoders were not fine-tuned, CT-FM may have been pretrained on some of these scans (the main external result used Merlin, which was pretrained outside TCIA, although on abdominal CT from Stanford, which contributed NSCLC Radiogenomics patients), Merlin, pretrained on abdominal CT, was applied here to chest CT, and the adjustment for the measures was linear. Whole-volume pooling may read small lesions poorly; the near-chance tumour-only probes are consistent with this but cannot establish it, and no lesion-level positive control was included, so a background-only AUC at or above the full-image AUC may partly reflect this pipeline, and the findings apply to whole-volume frozen-embedding probes. Contrast phase and the timing of the earliest study relative to treatment were not controlled, stage was the pathologic stage recorded in the Genomic Data Commons, whose AJCC editions were not harmonized, and the labels depend on the collections’ records. The literature check was targeted, could not obtain 38 of 83 full texts sought and did not assess rater agreement, and imaging tests were confined to CT. Future work should apply the screen to other archives and modalities, quantify residual tissue outside the mask, measure an emphysema index and smoking history, fix the craniocaudal scan window, test lesion-centred and fine-tuned encoders and assemble external cohorts in which each class comes from several sources.

## Conclusions

In one 73-patient cohort, a background-only lung histology probe trained on TCGA passed an external test without access to the intensities inside the segmented body; in that cohort, CPTAC, histology coincided with collection, as it did in the training data, and the result held when the probe was refitted on resampled training data. External discrimination is therefore not, by itself, evidence of tumour information, and its source, whether assembly, body size and positioning, patient characteristics or domain proximity, must be tested rather than assumed. A metadata screen that needs no download can be a cheap first step of such an audit, to be followed by body-masked, lesion-only and covariate baselines and by external cohorts whose classes come from comparable sources. For clinicians, accuracy that holds within site and scanner is a necessary but not a sufficient check, since here the background signal persisted within site; a more informative test is a consecutive cohort from the intended-use population, in which every diagnosis was reached through the same pathway, evaluated together with non-tumour baselines.

## Supporting information

Online Resource 1

Online Resource 3 CLAIM Checklist

Online Resource 4

## Supplementary Information

**Online Resource 1**. Extended methods, data and task definitions, all 26 metadata results, complete image, transfer and Step 4 results, supplementary figures and dataset citations (Tables S1–S6, S8, S13, S15–S19 and S21; Figs. S1–S9).

**Online Resource 2**. Audit tool tcia_shortcut_audit (version 1.0.1, Python), user guide, requirements, MIT licence, saved metadata and expected outputs, and the offline test reproducing the two collection-defined lung and renal metadata tasks. Includes the updated literature extraction and dated full-text reassessment.

**Online Resource 3**. Completed Checklist for Artificial Intelligence in Medical Imaging (CLAIM), 2024 update, with the section where each item is reported.

**Online Resource 4**. Robustness checks and additional analyses, with the planning record (Tables S7, S9–S12, S14 and S20).

## Acknowledgements

We thank The Cancer Imaging Archive, the TCGA Research Network, the Clinical Proteomic Tumor Analysis Consortium, the LIDC-IDRI consortium and the contributors of NSCLC Radiogenomics, NSCLC-Radiomics, Lung-PET-CT-Dx and C4KC-KiTS for making their data public. The results shown here are in part based upon data generated by the TCGA Research Network (https://www.cancer.gov/tcga). Data used in this publication were generated by the National Cancer Institute Clinical Proteomic Tumor Analysis Consortium (CPTAC).

## Author Contributions

Hamza El Massaoudy and Wen Xuezhi contributed to conceptualization and to reviewing and editing the manuscript. Hamza El Massaoudy was responsible for methodology, software, validation, formal analysis, investigation, resources, data curation, writing the original draft, visualization, and project administration. Wen Xuezhi supervised the study. EL Houcine Oussi contributed to writing (review and editing), validation, and formal analysis. All authors read and approved the final manuscript.

## Use of Generative AI

The authors used Claude (Anthropic), a large language model, to draft and revise the manuscript text and to debug and improve the analysis code. The authors designed the study, ran and checked all analyses and results, reviewed and edited all text and code, and take full responsibility for the content of this article.

## Funding

No funds, grants, or other support were received during the preparation of this manuscript.

## Data Availability

The Cancer Imaging Archive provides the imaging data and series metadata. Collection DOIs and complete data citations are listed in Online Resource 1. Labels were derived from the Genomic Data Commons, collection clinical files (including the NSCLC-Radiomics Lung1 clinical file, version 3, October 2019), Lung-PET-CT-Dx patient identifiers and the KiTS19 clinical file (repository commit 456b293435b25303bbc7995f094f83a0afdff0eb). Derived tables, embeddings, run records and the dated analysis plans are available in the study repository (https://github.com/hamzaelmassaoudy/tcia-shortcut-audit), archived on Zenodo (https://doi.org/10.5281/zenodo.24247266).

## Code Availability

Online Resource 2 contains the audit tool (tcia_shortcut_audit v1.0.1), user guide, requirements, saved inputs and reproduction test. The study repository, with the tool, the notebooks and the run records, is available at https://github.com/hamzaelmassaoudy/tcia-shortcut-audit and archived on Zenodo (https://doi.org/10.5281/zenodo.24247266; version 1.3.0, https://doi.org/10.5281/zenodo.24640128).

## Declarations

### Ethics Approval

This retrospective secondary analysis used publicly available, de-identified imaging and metadata from The Cancer Imaging Archive and clinical labels from the Genomic Data Commons and collection files. The analysis involved no participant recruitment or contact.

### Consent to Participate

Not applicable to this secondary analysis of public, de-identified data.

### Consent for Publication

Not applicable. The manuscript and supplementary material contain no identifiable participant information.

### Competing Interests

The authors declare no competing interests.

## Notes

### Competing Interest Statement

The authors have declared no competing interest.

### Author Declarations

The study used ONLY openly available, de-identified human data that were openly available to the public before the initiation of the study. The imaging data, series metadata and collection clinical files were originally located at The Cancer Imaging Archive (https://www.cancerimagingarchive.net). The collections and their download pages are: C4KC-KiTS (https://doi.org/10.7937/TCIA.2019.IX49E8NX); CPTAC-AML (https://doi.org/10.7937/TCIA.2019.B6FOE619); CPTAC-CCRCC (https://doi.org/10.7937/k9/tcia.2018.oblamn27); CPTAC-CM (https://doi.org/10.7937/K9/TCIA.2018.ODU24GZE); CPTAC-LSCC (https://doi.org/10.7937/K9/TCIA.2018.6EMUB5L2); CPTAC-LUAD (https://doi.org/10.7937/K9/TCIA.2018.PAT12TBS); CPTAC-PDA (https://doi.org/10.7937/K9/TCIA.2018.SC20FO18); CPTAC-SAR (https://doi.org/10.7937/tcia.2019.9bt23r95); CPTAC-STAD (https://doi.org/10.7937/jw9a-8k71); CPTAC-UCEC (https://doi.org/10.7937/K9/TCIA.2018.3R3JUISW); Duke-Breast-Cancer-MRI (https://doi.org/10.7937/K9/TCIA.2018.3R3JUISW); HCC-TACE-Seg (https://doi.org/10.7937/TCIA.5FNA-0924); LIDC-IDRI (https://doi.org/10.7937/K9/TCIA.2015.LO9QL9SX); Lung-PET-CT-Dx (https://doi.org/10.7937/TCIA.2020.NNC2-0461); NSCLC Radiogenomics (https://doi.org/10.7937/K9/TCIA.2017.7hs46erv); NSCLC-Radiomics (https://doi.org/10.7937/K9/TCIA.2015.PF0M9REI); PROSTATEx (https://doi.org/10.7937/K9TCIA.2017.MURS5CL); TCGA-BLCA (https://doi.org/10.7937/K9/TCIA.2016.8LNG8XDR); TCGA-BRCA (https://doi.org/10.7937/K9/TCIA.2016.AB2NAZRP); TCGA-CESC (https://doi.org/10.7937/K9/TCIA.2016.SQ4M8YP4); TCGA-COAD (https://doi.org/10.7937/K9/TCIA.2016.HJJHBOXZ); TCGA-ESCA (https://doi.org/10.7937/K9/TCIA.2016.VPTNRGFY); TCGA-KICH (https://doi.org/10.7937/K9/TCIA.2016.YU3RBCZN); TCGA-KIRC (https://doi.org/10.7937/K9/TCIA.2016.V6PBVTDR); TCGA-KIRP (https://doi.org/10.7937/K9/TCIA.2016.ACWOGBEF); TCGA-LIHC (https://doi.org/10.7937/K9/TCIA.2016.IMMQW8UQ); TCGA-LUAD (https://doi.org/10.7937/K9/TCIA.2016.JGNIHEP5); TCGA-LUSC (https://doi.org/10.7937/K9/TCIA.2016.TYGKKFMQ); TCGA-OV (https://doi.org/10.7937/K9/TCIA.2016.NDO1MDFQ); TCGA-PRAD (https://doi.org/10.7937/K9/TCIA.2016.YXOGLM4Y); TCGA-READ (https://doi.org/10.7937/K9/TCIA.2016.F7PPNPNU); TCGA-SARC (https://doi.org/10.7937/K9/TCIA.2016.CX6YLSUX); TCGA-STAD (https://doi.org/10.7937/K9/TCIA.2016.GDHL9KIM); TCGA-THCA (https://doi.org/10.7937/K9/TCIA.2016.9ZFRVF1B); TCGA-UCEC (https://doi.org/10.7937/K9/TCIA.2016.GKJ0ZWAC); UPENN-GBM (https://doi.org/10.7937/TCIA.709X-DN49). Clinical labels were also taken from the open-access clinical data of the Genomic Data Commons (https://portal.gdc.cancer.gov) and from the KiTS19 clinical file (https://github.com/neheller/kits19).

