## Supplementary material for "Screening Public Cancer CT Benchmarks for Non-Tumour Shortcuts: Prediction after Body Masking and the Limits of External Validation": Online Resource 1

*Corresponding author: Hamza El Massaoudy (elmassaoudy.hamza@gmail.com; ORCID: https://orcid.org/0009-0001-8118-7983)


---

#### Guide to this resource

Where to find the details of each part of the article. The robustness checks and additional analyses (Tables S7, S9–S12, S14 and S20) are in Online Resource 4; tables and figures are numbered across both resources.

| Article section | Online Resource 1 | Online Resource 4 |
| --- | --- | --- |
| Study Design and Data | Sections 1–3; Tables S1, S2 | – |
| Step 1: Metadata Screen | Sections 4–6, 12; Tables S3, S4, S15, S21; Figs. S5–S7 | Sections 5, 7; Tables S12n, S20e |
| Step 2: Body-Masked Image Probes | Sections 7, 9, 12; Tables S5, S8, S16, S17, S21; Figs. S1, S8 | Sections 1, 3, 5, 7; Tables S7, S10, S12a–d, S20b, S20e |
| Step 3: External Transfer | Section 12; Table S18; Figs. S2, S9 | Sections 2–5, 7; Tables S9–S11, S12k–m, S20a, S20c, S20d, S20f |
| Step 4: Source of the Signal | Section 10; Table S13 | Section 6; Table S14 |
| Step 5: Acquisition Decoding | Section 11; Fig. S3; Table S21 | Section 5; Table S12i |
| Targeted Literature Check | Section 8; Tables S6, S19; Fig. S4 | – |
| Robustness checks and planning record | – | Sections 1, 5; Tables S7, S12 (planning record: Table S12j) |

Terms: the seven body-size, positioning and scan-extent measures of the article (Step 4) are called habitus measures in this resource, as in the dated analysis plans and the result files. The article's two external rules are the CI rule (planned: external CI above 0.5; called the original rule or the rule of the plans here) and the CI-and-permutation rule (post hoc for Step 3: also a Holm-adjusted target-label permutation P below 0.05; called the strict or corrected test here); a model that meets the second rule transfers.

#### 1. Collections of The Cancer Imaging Archive

**Table S1** Collections used in this study, with their versions and digital object identifiers (DOIs). Ref., number of the dataset citation in this resource

| Collection | Use in this study | Version | DOI | Ref. |
| --- | --- | --- | --- | --- |
| C4KC-KiTS | external target | 3 | 10.7937/TCIA.2019.IX49E8NX | S20 |
| CPTAC-AML | metadata screen | 5 | 10.7937/TCIA.2019.B6FOE619 | S36 |
| CPTAC-CCRCC | metadata screen; eligible task(s); CT image probes | 14 | 10.7937/k9/tcia.2018.oblamn27 | S15 |
| CPTAC-CM | metadata screen | 12 | 10.7937/K9/TCIA.2018.ODU24GZE | S37 |
| CPTAC-LSCC | metadata screen; external target | 15 | 10.7937/K9/TCIA.2018.6EMUB5L2 | S19 |
| CPTAC-LUAD | metadata screen; external target | 13 | 10.7937/K9/TCIA.2018.PAT12TBS | S18 |
| CPTAC-PDA | metadata screen; eligible task(s); CT image probes | 15 | 10.7937/K9/TCIA.2018.SC20FO18 | S3 |
| CPTAC-SAR | metadata screen | 10 | 10.7937/tcia.2019.9bt23r95 | S38 |
| CPTAC-STAD | metadata screen | 1 | 10.7937/jw9a-8k71 | S39 |
| CPTAC-UCEC | metadata screen; eligible task(s); CT image probes | 13 | 10.7937/K9/TCIA.2018.3R3JUISW | S17 |
| Duke-Breast-Cancer-MRI | metadata screen; eligible task(s) | 3 | 10.7937/TCIA.e3sv-re93 | S12 |
| HCC-TACE-Seg | metadata screen; eligible task(s); CT image probes | 1 | 10.7937/TCIA.5FNA-0924 | S14 |
| LIDC-IDRI | metadata screen; eligible task(s); CT image probes | 4 | 10.7937/K9/TCIA.2015.LO9QL9SX | S6 |
| Lung-PET-CT-Dx | external target | 5 | 10.7937/TCIA.2020.NNC2-0461 | S22 |

| Collection | Use in this study | Version | DOI | Ref. |
| --- | --- | --- | --- | --- |
| NSCLC Radiogenomics | metadata screen; eligible task(s); CT image probes; external target | 4 | 10.7937/K9/TCIA.2017.7hs46erv | S9 |
| NSCLC-Radiomics | external target | 4 | 10.7937/K9/TCIA.2015.PF0M9REI | S21 |
| PROSTATEx | metadata screen; eligible task(s) | 2 | 10.7937/K9TCIA.2017.MURS5CL | S10 |
| TCGA-BLCA | metadata screen; eligible task(s); CT image probes | 8 | 10.7937/K9/TCIA.2016.8LNG8XDR | S8 |
| TCGA-BRCA | metadata screen; eligible task(s) | 3 | 10.7937/K9/TCIA.2016.AB2NAZRP | S16 |
| TCGA-CESC | metadata screen | 3 | 10.7937/K9/TCIA.2016.SQ4M8YP4 | S40 |
| TCGA-COAD | metadata screen | 3 | 10.7937/K9/TCIA.2016.HJJHBOXZ | S41 |
| TCGA-ESCA | metadata screen | 3 | 10.7937/K9/TCIA.2016.VPTNRGFY | S42 |
| TCGA-KICH | metadata screen | 3 | 10.7937/K9/TCIA.2016.YU3RBCZN | S43 |
| TCGA-KIRC | metadata screen; eligible task(s); CT image probes | 3 | 10.7937/K9/TCIA.2016.V6PBVTDR | S1 |
| TCGA-KIRP | metadata screen; eligible task(s); CT image probes | 4 | 10.7937/K9/TCIA.2016.ACWOGBEF | S2 |
| TCGA-LIHC | metadata screen; eligible task(s); CT image probes | 5 | 10.7937/K9/TCIA.2016.IMMQW8UQ | S7 |
| TCGA-LUAD | metadata screen; eligible task(s); CT image probes | 4 | 10.7937/K9/TCIA.2016.JGNIHEP5 | S4 |
| TCGA-LUSC | metadata screen; eligible task(s); CT image probes | 4 | 10.7937/K9/TCIA.2016.TYGKKFMQ | S5 |
| TCGA-OV | metadata screen | 4 | 10.7937/K9/TCIA.2016.NDO1MDFQ | S44 |
| TCGA-PRAD | metadata screen | 4 | 10.7937/K9/TCIA.2016.YXOGLM4Y | S45 |
| TCGA-READ | metadata screen | 3 | 10.7937/K9/TCIA.2016.F7PPNPNU | S46 |
| TCGA-SARC | metadata screen | 3 | 10.7937/K9/TCIA.2016.CX6YLSUX | S47 |
| TCGA-STAD | metadata screen | 3 | 10.7937/K9/TCIA.2016.GDHL9KIM | S48 |
| TCGA-THCA | metadata screen | 3 | 10.7937/K9/TCIA.2016.9ZFRVF1B | S49 |
| TCGA-UCEC | metadata screen; eligible task(s); CT image probes | 4 | 10.7937/K9/TCIA.2016.GKJ0ZWAC | S13 |
| UPENN-GBM | metadata screen; eligible task(s) | 2 | 10.7937/TCIA.709X-DN49 | S11 |

Series metadata were retrieved through the public interface on 28 October 2026; versions and DOIs were read from the TCIA collection records on 31 October 2026. C4KC-KiTS, NSCLC-Radiomics (version 4) and Lung-PET-CT-Dx (version 5) were used only as external targets, at the versions analysed. CT, computed tomography; TCIA, The Cancer Imaging Archive

#### 2. Candidate tasks

**Table S2** All 52 candidate tasks, with label source, patients with imaging and the reason for exclusion

| Task | Type | Label source | Modality | Patients | Smallest class | Eligibility |
| --- | --- | --- | --- | --- | --- | --- |
| lung histology (LUAD vs LUSC) | collection-defined | source collection | CT | 104 | 37 | eligible |
| renal subtype (KIRC vs KIRP) | collection-defined | source collection | CT | 259 | 23 | eligible |
| CPTAC-CCRCC: grade | within collection | GDC tumor_grade | CT | 63 | 20 | eligible |
| CPTAC-CCRCC: stage | within collection | GDC ajcc_pathologic_stage | CT | 64 | 23 | eligible |
| CPTAC-PDA: grade | within collection | GDC tumor_grade | CT | 71 | 20 | eligible |
| CPTAC-PDA: stage | within collection | GDC ajcc_pathologic_stage | CT | 68 | 21 | eligible |
| CPTAC-UCEC: grade | within collection | GDC tumor_grade | CT | 69 | 20 | eligible |
| Duke-Breast-Cancer-MRI: ER status | within collection | Clinical_and_Other_Features.xlsx | MRI | 922 | 236 | eligible |
| Duke-Breast-Cancer-MRI: HER2 status | within collection | Clinical_and_Other_Features.xlsx | MRI | 922 | 163 | eligible |
| Duke-Breast-Cancer-MRI: PR status | within collection | Clinical_and_Other_Features.xlsx | MRI | 922 | 324 | eligible |
| Duke-Breast-Cancer-MRI: molecular subtype | within collection | Clinical_and_Other_Features.xlsx | MRI | 922 | 59 | eligible |

| Task | Type | Label source | Modality | Patients | Smallest class | Eligibility |
|---|---|---|---|---|---|---|
| HCC-TACE-Seg: stage | within collection | HCC-TACE-Seg_clinical_data-V2.xlsx | CT | 105 | 48 | eligible |
| LIDC-IDRI: benign vs malignant | within collection | tcia-diagnosis-data-2012-04-20.xls | CT | 130 | 36 | eligible |
| LIDC-IDRI: primary vs metastatic | within collection | tcia-diagnosis-data-2012-04-20.xls | CT | 94 | 43 | eligible |
| NSCLC Radiogenomics: EGFR mutation | within collection | NSCLCR01Radiogenomic_DATA_LABELS_2018-05-22_1500-shifted.csv | CT | 166 | 41 | eligible |
| NSCLC Radiogenomics: KRAS mutation | within collection | NSCLCR01Radiogenomic_DATA_LABELS_2018-05-22_1500-shifted.csv | CT | 165 | 36 | eligible |
| NSCLC Radiogenomics: histology | within collection | NSCLCR01Radiogenomic_DATA_LABELS_2018-05-22_1500-shifted.csv | CT | 199 | 33 | eligible |
| PROSTATEx: clinically significant | within collection | ProstateX-Findings-Train.csv | MRI | 204 | 70 | eligible |
| TCGA-BLCA: stage | within collection | GDC ajcc_pathologic_stage | CT | 107 | 41 | eligible |
| TCGA-BRCA: stage | within collection | GDC ajcc_pathologic_stage | MRI | 137 | 22 | eligible |
| TCGA-KIRC: grade | within collection | GDC tumor_grade | CT | 236 | 98 | eligible |
| TCGA-KIRC: stage | within collection | GDC ajcc_pathologic_stage | CT | 236 | 95 | eligible |
| TCGA-LIHC: grade | within collection | GDC tumor_grade | CT | 75 | 27 | eligible |
| TCGA-LIHC: stage | within collection | GDC ajcc_pathologic_stage | CT | 73 | 21 | eligible |
| TCGA-UCEC: grade | within collection | GDC tumor_grade | CT | 64 | 28 | eligible |
| UPENN-GBM: MGMT methylation | within collection | UPENN-GBM_clinical_info_v2.1.csv | MRI | 262 | 111 | eligible |
| renal subtype (KIRC vs KICH) | collection-defined | source collection | CT | 248 | 12 | smallest class < 20 patients with imaging |
| renal subtype (KIRC vs KIRP vs KICH) | collection-defined | source collection | CT | 271 | 12 | smallest class < 20 patients with imaging |
| renal subtype (KIRP vs KICH) | collection-defined | source collection | CT | 35 | 12 | smallest class < 20 patients with imaging |
| CPTAC-CM: stage | within collection | GDC ajcc_pathologic_stage | CT | 14 | 6 | smallest class < 20 patients with imaging |
| CPTAC-LSCC: grade | within collection | GDC tumor_grade | CT | 20 | 5 | smallest class < 20 patients with imaging |
| CPTAC-LSCC: stage | within collection | GDC ajcc_pathologic_stage | CT | 22 | 3 | smallest class < 20 patients with imaging |
| CPTAC-LUAD: grade | within collection | GDC tumor_grade | CT | 35 | 5 | smallest class < 20 patients with imaging |
| CPTAC-LUAD: stage | within collection | GDC ajcc_pathologic_stage | CT | 36 | 3 | smallest class < 20 patients with imaging |
| CPTAC-STAD: grade | within collection | GDC tumor_grade | CT | 19 | 5 | smallest class < 20 patients with imaging |
| CPTAC-STAD: stage | within collection | GDC ajcc_pathologic_stage | CT | 19 | 9 | smallest class < 20 patients with imaging |
| CPTAC-UCEC: stage | within collection | GDC ajcc_pathologic_stage | CT | 69 | 18 | smallest class < 20 patients with imaging |
| TCGA-BLCA: grade | within collection | GDC tumor_grade | CT | 107 | – | one class only |
| TCGA-CESC: grade | within collection | GDC tumor_grade | MRI | 41 | 14 | smallest class < 20 patients with imaging |
| TCGA-COAD: stage | within collection | GDC ajcc_pathologic_stage | CT | 20 | 9 | smallest class < 20 patients with imaging |
| TCGA-ESCA: grade | within collection | GDC tumor_grade | CT | 15 | 3 | smallest class < 20 patients with imaging |

| Task | Type | Label source | Modality | Patients | Smallest class | Eligibility |
| --- | --- | --- | --- | --- | --- | --- |
| TCGA-ESCA: stage | within collection | GDC ajcc_pathologic_stage | CT | 16 | 4 | smallest class < 20 patients with imaging |
| TCGA-KICH: stage | within collection | GDC ajcc_pathologic_stage | CT | 12 | 1 | smallest class < 20 patients with imaging |
| TCGA-KIRP: stage | within collection | GDC ajcc_pathologic_stage | CT | 19 | 5 | smallest class < 20 patients with imaging |
| TCGA-LUAD: stage | within collection | GDC ajcc_pathologic_stage | CT | 27 | 10 | smallest class < 20 patients with imaging; 38 patients (TCGA-17-Z0xx) have a Genomic Data Commons case without a diagnosis record and 2 a diagnosis without stage |
| TCGA-LUSC: stage | within collection | GDC ajcc_pathologic_stage | CT | 36 | 7 | smallest class < 20 patients with imaging |
| TCGA-OV: grade | within collection | GDC tumor_grade | CT | 136 | 11 | smallest class < 20 patients with imaging |
| TCGA-READ: stage | within collection | GDC ajcc_pathologic_stage | CT | 2 | 2 | one class only |
| TCGA-STAD: grade | within collection | GDC tumor_grade | CT | 44 | 17 | smallest class < 20 patients with imaging |
| TCGA-STAD: stage | within collection | GDC ajcc_pathologic_stage | CT | 44 | 9 | smallest class < 20 patients with imaging |
| TCGA-THCA: stage | within collection | GDC ajcc_pathologic_stage | CT | 6 | 1 | smallest class < 20 patients with imaging |
| UPENN-GBM: IDH1 mutation | within collection | UPENN-GBM_clinical_info_v2.1.csv | MRI | 515 | 16 | smallest class < 20 patients with imaging |

A task was eligible when it had at least two classes and every class had at least 20 patients with imaging. Stage was grouped as I–II versus III–IV and grade as G1–G2 versus G3–G4. GDC, Genomic Data Commons; MRI, magnetic resonance imaging

#### 3. Main-series rule

For each patient and modality (CT or MRI), studies were ordered by date and the first study with an eligible series was used; within it, the eligible series with the most images was chosen (ties: lower series number, then series identifier). A series was not eligible if it had fewer than 10 images, if it was marked as a third-party analysis result, if its description (or protocol name when the description was empty) matched `scout|locali[sz]er|\bloc\b|topogram|survey|calibration|\bcal\b|bolus|smart\s*prep|monitor|dose\s*(?:report|info)|screen\s*save|secondary|derived|\bmpr\b|\bmip\b|reformat|fusion` (case-insensitive), or, for CT, if it matched the reformat pattern `\bsag|\bcor\b|coronal`. The interface does not report the image type, so a secondary capture whose description does not say so can be chosen. This happened for 17 patients of one external cohort (Lung-PET-CT-Dx, scanner-rendered "Range" captures without slice geometry); a label-blind amendment set such a series aside and applied the rule again (article, Materials and Methods). No main series of the 26 audited tasks has a description containing "range".

#### 4. Parsing of slice thickness and kernel from the series text

The series description and protocol name were joined. *Slice thickness*: a number followed by "mm", `(\d+(?:\.\d+)?)\s*mm\b`, kept when between 0.4 and 10 mm; otherwise a number directly before a kernel name, `(\d+(?:\.\d+)?)\s+(?:(?:[bhiq]r|[bcdhiq]|fc)\d{2}[fsh]?|standard|std|stnd|soft|lung|bone|detail)\b`, kept only if it is a usual thickness, `0.5, 0.6, 0.625, 0.75, 0.8, 1.0, 1.25, 1.5, 2.0, 2.5, 3.0, 3.75, 4.0, 5.0, 6.0, 7.0, 7.5, 8.0, 10.0`. *Kernel* (CT only): `\b((?:[bhiq]r|[bcdhiq]|fc)\d{2}[fsh]?)\b`; for GE scanners without such a code, the words `bone, detail, edge, lung, soft, standard, std, stnd`. The share of patients for whom these fields could be parsed is low (Limitations in the article).

#### 5. Description words

Words were taken from the lower-cased series description, protocol name and study description (`(?:high|low)[\s_-]*grade` was first replaced by "grade"). Words naming a diagnosis, class or lesion (`adeno, adenocarcinoma, benign, braintumor, ca, cancer, carcinoma, ccrcc, chromophobe, cptac, egfr, endometrial, endometrio, gbm, glioblastoma, glioma, grade, hcc, her2, idh, kanker, kich, kirc, kirp, kras, lesion, lesions, lgg, lidc, luad, luminal, lusc, lymphoma, malignancy, malignant, mass, masses, melanoma, met, metastases, metastasis, metastatic, mets, mgmt, neoplasm, nodule, nodules, onc, onco, oncology, papillary, prostatex, rcc, sarcoma, squamous, stage, tcga, tnbc, triple, tumor, tumors, tumour, upenn, vhl`), a hospital (`amc, bjh, bwh, duke, emory, fmc, mayo, mdacc, mskcc, osf, penn, radboud, roswell, rpci, stanford, uob, va`) or processed images (`captk, processed`) were removed, as were class and collection names of each task. Words describing why or when a patient was scanned formed the separate care-pathway model and were never used by the main model: `acrin, biopsy, bx, claustro, comparison, detectie, detection, external, follow, followup, foreign, fu, guided, hematuria, hx, jaundice, kliniek, ltrc, nlst, opinion, outside, pain, postop, preop, read, research, restaging, screen, screening, second, staging, stealth, stone, surveillance, trauma, trial, workup`. A word was kept when it occurred in at least three training patients. The 50 most frequent words per collection were reviewed by hand; the words that review removed are in Table S3.

**Table S3** Words removed after the review of the most frequent words per collection

| Collection | Word | Reason | Patients |
| --- | --- | --- | --- |
| CPTAC-CCRCC | mass | label | 10 |
| CPTAC-CCRCC | hcc | label | 1 |
| CPTAC-CM | onco | label | 1 |
| CPTAC-CM | oncology | label | 1 |
| CPTAC-CM | tumor | label | 1 |
| CPTAC-LSCC | oncology | label | 1 |
| CPTAC-LUAD | nodule | label | 1 |
| CPTAC-LUAD | oncology | label | 1 |
| CPTAC-PDA | mass | label | 2 |
| CPTAC-SAR | mass | label | 1 |
| CPTAC-STAD | oncology | label | 15 |
| CPTAC-UCEC | cancer | label | 1 |
| Duke-Breast-Cancer-MRI | ca | label | 12 |
| Duke-Breast-Cancer-MRI | lesion | label | 2 |

| Collection | Word | Reason | Patients |
| --- | --- | --- | --- |
| HCC-TACE-Seg | osf | site | 1 |
| LIDC-IDRI | ca | label | 1 |
| NSCLC Radiogenomics | va | site | 23 |
| NSCLC Radiogenomics | ca | label | 4 |
| NSCLC Radiogenomics | nodule | label | 3 |
| NSCLC Radiogenomics | cancer | label | 2 |
| NSCLC Radiogenomics | mass | label | 2 |
| PROSTATEx | kanker | label | 270 |
| TCGA-BRCA | tumor | label | 11 |
| TCGA-BRCA | lesion | label | 1 |
| TCGA-CESC | endometrio | label | 1 |
| TCGA-COAD | roswell | site | 3 |
| TCGA-COAD | bwh | site | 1 |
| TCGA-COAD | ca | label | 1 |
| TCGA-KICH | mass | label | 3 |
| TCGA-KICH | uob | site | 3 |
| TCGA-KICH | osf | site | 2 |
| TCGA-KIRC | mass | label | 87 |
| TCGA-KIRC | vhl | label | 5 |
| TCGA-KIRC | mayo | site | 3 |
| TCGA-KIRC | uob | site | 3 |
| TCGA-KIRC | ca | label | 1 |
| TCGA-KIRC | osf | site | 1 |
| TCGA-KIRC | rcc | label | 1 |
| TCGA-KIRP | mass | label | 5 |
| TCGA-KIRP | osf | site | 1 |
| TCGA-KIRP | tumor | label | 1 |
| TCGA-KIRP | uob | site | 1 |
| TCGA-KIRP | vhl | label | 1 |
| TCGA-LIHC | fmc | site | 5 |
| TCGA-LIHC | ca | label | 2 |
| TCGA-LIHC | hcc | label | 1 |
| TCGA-LIHC | triple | label | 1 |
| TCGA-LUAD | tumor | label | 1 |
| TCGA-LUSC | rpci | site | 3 |
| TCGA-LUSC | bjh | site | 2 |
| TCGA-LUSC | roswell | site | 1 |
| TCGA-LUSC | tumor | label | 1 |
| TCGA-OV | onc | label | 4 |
| TCGA-OV | mayo | site | 2 |
| TCGA-OV | mass | label | 1 |
| TCGA-SARC | ca | label | 1 |
| TCGA-UCEC | onc | label | 7 |
| TCGA-UCEC | mayo | site | 1 |
| TCGA-UCEC | osf | site | 1 |
| UPENN-GBM | captk | processing | 509 |
| UPENN-GBM | processed | processing | 509 |
| UPENN-GBM | braintumor | label | 187 |
| UPENN-GBM | tumor | label | 119 |
| UPENN-GBM | grade | label | 15 |
| UPENN-GBM | metastasis | label | 1 |

Reason: label, the word names a diagnosis, class or lesion; site, the word names a contributing hospital; processing, the word marks processed images. Patients, number of patients whose main series contained the word

### 6. Site proxy

**Table S4** Site proxy for the 12 binary tasks with a known contributing site: sites, sites holding both classes and per-site class counts

| Task | Classes | Sites | Sites with both classes | Per-site counts |
| --- | --- | --- | --- | --- |
| lung histology (LUAD vs LUSC) | TCGA-LUAD / TCGA-LUSC | 5 | 4 (90 of 104 patients) | lahey clinic 4 / 1; roswell park 0 / 14 (one class); unc 6 / 3; university of pittsburgh 19 / 14; washington university 38 / 5 |
| renal subtype (KIRC vs KIRP) | TCGA-KIRC / TCGA-KIRP | 9 | 3 (59 of 259 patients) | harvard 15 / 0 (one class); lahey clinic 0 / 1 (one class); mayo clinic 15 / 0 (one class); md anderson cancer center 51 / 0 (one class); memorial sloan kettering 88 / 0 (one class); nci urologic oncology branch 9 / 4; roswell park 3 / 11; unc 25 / 7; university of pittsburgh 30 / 0 (one class) |
| NSCLC Radiogenomics: EGFR mutation | mutant / wildtype | 2 | 2 (166 of 166 patients) | Stanford 33 / 58; VA 8 / 67 |
| NSCLC Radiogenomics: KRAS mutation | mutant / wildtype | 2 | 2 (165 of 165 patients) | Stanford 17 / 74; VA 19 / 55 |
| NSCLC Radiogenomics: histology | adenocarcinoma / squamous | 2 | 2 (199 of 199 patients) | Stanford 101 / 8; VA 65 / 25 |
| TCGA-BLCA: stage | early (I-II) / late (III-IV) | 8 | 7 (101 of 107 patients) | barretos cancer hospital 5 / 6; lahey clinic 3 / 3; md anderson cancer center 10 / 4; memorial sloan kettering 7 / 12; unc 0 / 6 (one class); university of chicago 5 / 16; university of sheffield 9 / 12; university of southern california 2 / 7 |
| TCGA-BRCA: stage | early (I-II) / late (III-IV) | 7 | 6 (136 of 137 patients) | mayo clinic 7 / 3; memorial sloan kettering 11 / 2; roswell park 31 / 6; unc 0 / 1 (one class); university of chicago 15 / 2; university of miami 11 / 2; university of pittsburgh 40 / 6 |
| TCGA-KIRC: grade | high (G3-G4) / low (G1-G2) | 8 | 7 (233 of 236 patients) | harvard 8 / 7; mayo clinic 7 / 8; md anderson cancer center 44 / 7; memorial sloan kettering 46 / 42; nci urologic oncology branch 1 / 8; roswell park 3 / 0 (one class); unc 13 / 12; university of pittsburgh 16 / 14 |
| TCGA-KIRC: stage | early (I-II) / late (III-IV) | 8 | 7 (227 of 236 patients) | harvard 11 / 4; mayo clinic 8 / 7; md anderson cancer center 22 / 29; memorial sloan kettering 60 / 28; nci urologic oncology branch 9 / 0 (one class); roswell park 1 / 2; unc 15 / 10; university of pittsburgh 15 / 15 |
| TCGA-LIHC: grade | high (G3-G4) / low (G1-G2) | 4 | 3 (73 of 75 patients) | alberta health services 4 / 17; lahey clinic 0 / 2 (one class); mayo clinic 21 / 25; unc 2 / 4 |
| TCGA-LIHC: stage | early (I-II) / late (III-IV) | 4 | 3 (71 of 73 patients) | alberta health services 17 / 4; lahey clinic 2 / 0 (one class); mayo clinic 30 / 16; unc 3 / 1 |
| TCGA-UCEC: grade | high (G3-G4) / low (G1-G2) | 3 | 2 (55 of 64 patients) | mayo clinic 21 / 27; md anderson cancer center 6 / 1; washington university 9 / 0 (one class) |

For TCGA the site is the institution of the tissue-source-site code (codes of one institution merged); it supplied the specimen and does not necessarily identify where the CT was acquired. For NSCLC Radiogenomics it is the contributing institution in the clinical file. Within-site AUCs use only sites holding both classes

**Mapping of tissue-source-site codes to institutions. NSCLC Radiogenomics**: Stanford; VA **TCGA-BLCA**: barretos cancer hospital (4Z); lahey clinic (K4); md anderson cancer center (G2); memorial sloan kettering (DK); unc (CU); university of chicago (FD); university of sheffield (ZF); university of southern california (XF) **TCGA-BRCA**: mayo clinic (AR); memorial sloan kettering (AO); roswell park (E2); unc (AQ); university of chicago (OL); university of miami (EW); university of pittsburgh (BH) **TCGA-CESC**: barretos cancer hospital (VS) **TCGA-COAD**: harvard (CK); roswell park (G4); unc (AY) **TCGA-ESCA**: barretos cancer hospital (VR) **TCGA-KICH**: harvard (KN); nci urologic oncology branch (KM) **TCGA-KIRC**: harvard (CZ); mayo clinic (CW); md anderson cancer center (CJ); memorial sloan kettering (BP); nci urologic oncology branch (DV); roswell park (G6); unc (B8); university of pittsburgh (B0) **TCGA-KIRP**: lahey clinic (IZ); nci urologic oncology branch (DW); roswell park (G7); unc (B9) **TCGA-LIHC**: alberta health services (G3); lahey clinic (K7); mayo clinic (DD); unc (BC) **TCGA-LUAD**: lahey clinic (J2); unc (38); university of pittsburgh (50); washington university (17) **TCGA-LUSC**: lahey clinic (J1); roswell park (60); unc (51); university of pittsburgh (34); washington university (92) **TCGA-OV**: harvard (30); mayo clinic (25); md anderson cancer center (10); memorial sloan kettering (13); ucsf (09); unc (OY); university of pittsburgh (61); washington university (24) **TCGA-PRAD**: lahey clinic (J4); university of pittsburgh (EJ); washington university (VP) **TCGA-READ**: harvard (CL); unc (BM) **TCGA-SARC**: roswell park (QQ) **TCGA-STAD**: barretos cancer hospital (VQ) **TCGA-THCA**: roswell park (E3); unc (DE) **TCGA-UCEC**: mayo clinic (D1); md anderson cancer center (DI); washington university (FI)

### 7. Encoders, preprocessing and supplementary methods

**Table S5** Encoders and preprocessing

| | CT-FM | Merlin |
|---|---|---|
| Source | project-lighter/ct_fm_feature_extractor, revision 527b0d1c262b433396c85ff2de84c427b26945a1 | stanfordmimi/Merlin, revision 66dd07585de79e4d8d70d67806da88f3ccaa5a0c; checkpoint i3_resnet_clinical_longformer_best_clip_04-02-2024_23-21-36_epoch_99.pt |
| Orientation and spacing | SPL; $3 \times 1 \times 1$ mm, bilinear | RAS; $1.5 \times 1.5 \times 3$ mm |
| Intensity | HU −1024 to 2048 scaled to 0–1, clipped | HU −1000 to 1000 scaled to 0–1 |
| Field of view | crop to the full image's foreground box (HU > 0), applied to every input of the scan | pad or crop to $224 \times 224 \times 160$ |
| Embedding | $24 \times 128 \times 128$ patches, overlap 0.625; last-level features average-pooled per patch; mean over patches (512) | pooled image features (2048) |
| Probe | logistic regression ($C = 1$, balanced, lbfgs, $\leq 5000$ iterations) on features standardized inside each training fold | same |

All input types of a task used the same patients and the same cross-validation splits

**Cross-validated AUC.** In each of five repeats of stratified five-fold cross-validation (seeds 2026–2030), the out-of-fold predicted probabilities of all patients were pooled and one AUC computed by ranks (ties count one half); the reported AUC is the mean over the five repeats, and for more than two classes the macro average of the one-versus-rest AUCs. Categorical fields were one-hot encoded, with categories seen in fewer than three training patients pooled into one infrequent category; a category unseen in training was mapped to that category when the field had one and was otherwise encoded as all zeros; words were kept when used by at least three training patients; and numeric fields were median-imputed with a missingness indicator and standardized, all fitted inside each training fold. The logistic regression used the lbfgs solver with at most 5000 iterations.

**Confidence intervals.** The 95% CI is the 2.5th and 97.5th percentile of the repeat-averaged AUC over 2000 patient bootstrap resamples (seed 2026) of the fixed out-of-fold predictions; resamples with a missing class were redrawn. No model is refitted, so the CI does not include variability from the random split. That variability was assessed post hoc by repeating the whole estimate with 20 further seeds (3000, 3010, …, 3190). Training variability was examined post hoc in a refitting sensitivity analysis (R8): in each of 1000 resamples, patients were drawn with replacement within each class and the complete $5 \times 5$ cross-validation was rerun with new splits, keeping the copies of a patient in one fold (stratified group k-fold). We report the standard deviation of the resample AUCs, a recentred range (original AUC ± 1.96 standard deviations), and the resample mean and 2.5th and 97.5th percentiles. A resample held on average 64% of the distinct patients and each of its training folds 51% (41%–60%), against about 80% in the original analysis; the resample means were lower than the original AUC for 18 of 20 models (shift −0.075 to +0.010), consistent with less training data. The recentred range assumes that this shift leaves the spread unchanged, and neither summary has established coverage as an unconditional 95% confidence interval (Table S7).

**Permutation test.** The model was refitted on one fixed five-fold split (KFold, seed 2026) that does not depend on the labels, for the observed labels and for each of 999 random permutations; the encodings use no labels and were fitted once per fold. P = (1 + number of permuted AUCs at or above the observed)/(1 + 999). This single-split AUC serves only the test and differs from the repeated-CV estimate.

**Testing families.** Benjamini–Hochberg correction was applied across the 26 metadata tasks (28 in the extended screen), the four flagged tasks per encoder and input, the 15 unflagged CT tasks per encoder and input, the 17 metadata within-group tests, and the within-group image tests per encoder and input. The external-transfer results called transferred use the CI-and-permutation rule (post hoc): a CI above 0.50 and Holm correction across 20 fixed-probe tests (Table S7, R7, and Table S18). The original plans used the CI alone (the CI rule), the only rule specified in advance for Step 3. Secondary analyses retain that original rule where explicitly labelled. Step 4 uses the Holm families specified in Table S13. Other corrections are identified in the corresponding table notes. Remaining exploratory P values and paired intervals are uncorrected.

**Body mask and image inputs.** Voxels above −500 HU were opened in-plane with a 3-mm disk to detach the table; the largest three-dimensional connected component was kept, holes were filled slice by slice, and the result was dilated by 5 mm in three dimensions (Euclidean distance in millimetres). Masking was done at the scan's native geometry, before each encoder's resampling. Objects not touching the body (table, blankets, loose leads) remain in the background image; equipment touching the body becomes part of the mask; a body cut off by the field of view leaves a straight edge (Fig. S1). The mask covered a median of 52–57% of the volume per task (range 14–97%). Quality-control pictures were inspected for two scans per task; masks were not reviewed for every scan. The series identifier (SeriesInstanceUID) saved with every embedded scan of the 26-task analyses matched the main-series table (1,249 of 1,249 scans). CT-FM's preprocessing crops each scan to its foreground (voxels above 0 HU), and every input of a scan was cropped to the full image's box, so the CT-FM background and silhouette inputs share a crop extent derived from the full image; Merlin uses a fixed pad or crop (Table S5). All input types of a task used the same patients and splits.

**Site proxy.** Several tissue-source-site codes of one institution were merged; in site-held-out cross-validation (GroupKFold over institutions), single-class held-out institutions contribute their scores to the pooled AUC. Within-site AUCs use only sites that hold both classes (Table S4).

**Literature rubric.** Levels: A0, not mentioned; A1, acquisition parameters described; A2, acquisition compared between classes, or results reported separately by an acquisition factor such as contrast use; A3, a design controlling the association between class and site or scanner in the data used: matching, stratification or testing within site or scanner, harmonization by scanner, or adjustment for acquisition covariates (data from a single site do not count by themselves). An acquisition-only baseline, which detects rather than controls the problem, was recorded separately from levels A0–A3; no study reported one. External testing on other institutions' data, which the protocol had listed under A3, was recorded separately after the first ratings, because such a test set can carry its own class–site association; both readings are given in Table S19. The extraction table with both readings is in the repository (literature/RQ5/extraction_v2.csv); the dated reassessment of the six previously abstract-based records and updated extraction are in Online Resource 2. Studies were assessed from the abstract only when the full text was not available; their level is recorded as not ascertainable.

**Robustness checks R1–R9 (post hoc).** R1: image-probe P and q values, the full-image probe applied to background inputs, and the swap details. R2: shared scans between TCGA and each target cohort, by DICOM-header fingerprints (matrix, number of slices, pixel and slice spacing, kVp, tube current, HU percentiles) and the closest pairs of CT-FM embeddings standardized over the two cohorts. R3: 20 further cross-validation seeds. R4: the site table, and the two AUCs below 0.5 against label-permutation nulls of the same analyses (kidney: 200 permutations with whole sites held out; CPTAC-PDA: 2000 permutations, the stratified folds drawn again for every permutation). R5: candidate tasks, field completeness by class, a missingness-only model and the scan profile by class. R6: mask quality control. R7: the stricter external test. R8: the bootstrap that refits every model. R9: sex and age by class from the study records of the interface (first study with a value per patient; not available for NSCLC-Radiomics and Lung-PET-CT-Dx, which were not in the study inventory). These checks executed the study's own model code; it reproduced the published AUCs exactly (metadata) and within about 0.0012 (image probes; largest 0.00122 for the CPTAC-PDA Merlin silhouette, all others below 0.00041). The differences persisted with the package versions of the original runs and are consistent with floating-point differences between machines in the solver, but their exact cause was not isolated.

**Robustness checks R10–R16 (post hoc).** Their rules were written into the analysis plan (section 7k) and committed to the authors' version-controlled repository before any of them was run; R11b was added after R11's result was seen. R10: the metadata screen of the four flagged tasks with two other main-series rules, the eligible series with the fewest images or the one whose parsed thickness is closest to 5 mm, with the tool's code; the comparison is within the tool, whose run of CPTAC-PDA stage with the original rule gave 0.843 (notebook 03: 0.840). R11: single-property baselines with the statistics of the metadata screen: scan length along the body axis and reconstruction diameter from the DICOM headers (19 CT tasks), and sex and age from the study records (26 tasks), with missing values imputed with an indicator; for the flagged tasks, the background-only probe minus each baseline by a paired bootstrap. R11b: that sex-and-age baseline split into its missingness indicators and the recorded values. R12: the image probes of the tasks containing the 9 scans whose body was cut off by the field of view (dilated mask covering at least 75% of the image), refitted without them. R13: kernel decoding within each vendor that had at least two kernels with 20 or more scans. R14: the true AUC at which the CI part of the flag rule is met with 80% probability at each task's class sizes, by simulation (binormal scores of equal variance, 1000 data sets of 1000 bootstrap resamples each, bisection to 0.001). R15: the shortcut rule with multiplicity control across encoders and inputs (Benjamini–Hochberg over all 16 image tests, 98.75% CIs for the probes and 97.5% CIs for the swap). R16: a planning record giving, for each analysis, its plan section and date, the start of its real-label run and the results seen when it was planned. These checks ran with Python 3.12.10, NumPy 2.4.2, pandas 2.2.3, SciPy 1.14.1 and scikit-learn 1.5.2; their refits reproduced the published image-probe and decoding AUCs they recomputed to within 0.0012.

**Sex and crossed assembly (R17, R18; post hoc; plan section 7l).** Both checks were written into the plan on 6 November 2026, after every transfer result and checks R1–R16 had been seen and before they were computed. They used only the saved per-patient scores of the TCGA lung probes fitted on all 104 source patients and applied unchanged to each target, and patient sex from the study records of the interface (as in R9); no model was refitted and no image was read. R18: for CPTAC lung and NSCLC Radiogenomics, sex alone as a score (male = 1), the probe AUC within men and within women, and the within-sex AUC (pairs of the same sex, as for the within-site AUC), with patient bootstrap CIs; by the rule fixed in advance, sex was not a sufficient explanation of a transfer if the within-sex CI lay above 0.5. R17: for each of the 12 ordered pairs of the four target cohorts, the adenocarcinomas of the first and the squamous cell carcinomas of the second formed a test set, next to the four natural cohorts; the reading was fixed in advance as a property of test-set assembly, not of the probe. Both ran first with labels permuted within each cohort; the natural-cohort AUCs of the real run reproduced the recorded external AUCs exactly (24 of 24).

**Contributing country, screen sensitivity and mask coverage (R19–R21; post hoc; plan sections 7m and 7n).** All three were written into dated plans on 7 November 2026, after all earlier results had been seen and before they were computed. R19: Genomic Data Commons demographic records were fetched once and saved; the country of birth of CPTAC patients (no contributing institution is recorded) and, for TCGA, the institution of the tissue-source-site code. Country alone was scored by the leave-one-out share of squamous cell carcinoma per country; the within-country AUC counts squamous–adenocarcinoma pairs from the same country. In a first run, the 17 patients without a recorded country were left out, contrary to the plan; the corrected run, which keeps them as their own group, is reported (the readings did not change). R20: in the real label cards of LIDC-IDRI and Duke-Breast-Cancer-MRI, synthetic labels were drawn with a logistic model for one acquisition group (most frequent vendor; image count above the median; the most frequent description word present in 25–75% of patients: "ct" and "dyn"), odds ratios 1, 1.5, 2, 3, 5, 8 and 15 and an expected prevalence of 0.35, for tasks of 100 and 250 patients, 20 per setting; the oracle AUC is the AUC of the group alone in each task. The open tool (version 1.0.1) was run unchanged, with the permutation test run only when the CI criterion was met. A rehearsal with 3 tasks per setting at odds ratios 1 and 15 preceded the full run. R21: the share of the volume inside the dilated mask and the mean body area, by class, from the saved preparation records of the 525 scans, with Benjamini–Hochberg correction over 8 tests.

**Source of the signal after body masking (G1–G4; post hoc; plan section 7o).** The four experiments of Step 4 were written into the plan on 7 November 2026, after every earlier result had been seen and before any of their images, masks or embeddings existed; they changed no earlier number, flag or reading. Each ran first with labels permuted within each cohort and continued to the real labels only after the usual checks (probe null means 0.481–0.499; network under shuffled labels 0.544 and 0.534). Scans: the 985 series already embedded for TCGA lung (104), CPTAC lung (73), NSCLC Radiogenomics (199), NSCLC-Radiomics (203), Lung-PET-CT-Dx (312) and LIDC-IDRI primary versus metastatic (94) were downloaded again; for all of them the rebuilt body mask equalled the saved one (masked share and body area within $10^{-6}$) and the original embeddings were reproduced (cosine similarity 1.000). Segmentation: TotalSegmentator 2.10.0 (PyTorch 2.5.1 and nnU-Net 2.6.2 in a separate Python 3.12 environment), task total in fast mode with the five lung lobes united as the lung mask, and task lung_nodules with the largest connected component as the tumour. In NSCLC-Radiomics the manual GTV-1 contour was rasterized on the CT slice nearest to each contour; the automatic tumour overlapped it (Dice coefficient above 0.1) in 76% of 203 patients (median Dice coefficient 0.71), above the 70% required by the plan. Patients without a detected tumour (37 of 985) were left out of the tumour-only analyses. G1: lungs-only and tumour-only inputs at the geometry of the full image, embedded as before (CT-FM's crop box taken from the input itself); internal cross-validated AUCs and transfer from TCGA with the strict test, Holm-corrected across the 16 comparisons. Reading: tumour information that generalizes, if the tumour-only probe transfers to at least two of the three independent cohorts; behaves like the background, if it transfers to CPTAC only; otherwise no transferable tumour signal; the same for lungs only. G2: on the axial slice of largest lung area, the anteroposterior-to-lateral body diameter ratio, the subcutaneous fat area (−190 to −30 HU within 3 cm of the body surface) and arms beside the trunk (a separate body component of at least 10 $cm^2$); further, table height, offset of the body centroid from the image centre, scan length and lung volume. The habitus model is the study's logistic regression on the seven measures; for the residualized probe, each dimension of the background-only embedding was regressed linearly on them, fitted on training data only, and the residuals were probed; for one TCGA scan the measures could not be computed, and its values were imputed with the training median; Holm correction across 12 comparisons. Reading: habitus accounts for the CPTAC transfer if the habitus model transfers to CPTAC and the residualized background probe no longer does; does not account for it if the residualized probe still transfers; otherwise partly. The notebook read a transfer as an external CI above 0.5 together with a Holm-corrected P below 0.05, which gave "accounts for" with both encoders, although for CT-

FM the reading is empty because its background probe had not met that criterion before adjustment (Holm-adjusted $P = 0.079$); by the CI alone, the Merlin residualized probe still transferred (Table S13e), which would read "does not account for it" for Merlin; the same holds in G3, where the harmonized Merlin background probe met the CI rule on CPTAC but not the corrected test. G3: every scan resampled to 1 × 1 mm in-plane and 5-mm slabs (averaged along z), cropped to a fixed 360 × 360 mm field centred on the body centroid and to the range from 20 mm above the lung apex to 20 mm below the lung base; Holm correction across 16 comparisons. Reading: harmonization removes the signal after body masking if the internal CI of the harmonized background probe in TCGA includes 0.5 and the probe no longer transfers to CPTAC; does not remove it if it still transfers to CPTAC; otherwise reduces it. G4: a 3D ResNet-18 (MONAI 1.6.1) trained from scratch on the harmonized volumes at 2 × 2 × 5 mm (64 slabs of 180 × 180 voxels; intensities clipped to −1000 to 1000 HU and scaled to 0–1) with binary cross-entropy and class weights, AdamW (learning rate $10^{-4}$, weight decay $10^{-2}$), 60 epochs, batch size 8, flips and rotations of up to 10°, and no tuning. In TCGA, five-fold stratified cross-validation with three training seeds per fold, the out-of-fold predictions averaged over seeds; for transfer, three networks trained on all 104 TCGA patients, their predictions averaged; Holm correction across 8 comparisons; reading as in G1. The first run stopped during the shuffled-label rehearsal for lack of graphics memory in prediction; predicting two volumes at a time instead of 16 leaves the outputs unchanged, and the run was started again. Two descriptive additions were made after the results had been seen: the difference between the background-only and full-image networks in TCGA (paired patient bootstrap of the out-of-fold predictions) and the medians of the habitus measures by class. G1–G3 ran on Google Colab with NumPy 2.4.6, scikit-learn 1.6.1 and PyTorch 2.14.1; G4 comprised 48 trainings.

**Checks on the experiments of Step 4 (R22–R24; post hoc; plan section 7p).** Written into the plan on 13 November 2026, after every earlier result had been seen and before they were computed; they change no earlier number. The probes of the image analyses were refitted from the saved embeddings with their original settings and splits; before any new quantity was written, 26 refitted AUCs had to equal their recorded values within 0.002 (largest difference 0.0002). All checks ran first with the labels permuted within each cohort; then 2 of 24 differences and 1 of 17 within-site AUCs had CIs excluding the null value, as expected from uncorrected 95% intervals, and both placebo P values were above 0.5. R22: differences with patient-bootstrap 95% CIs (2000 resamples, seed 2026), paired where both models scored the same patients (TCGA out-of-fold predictions; CPTAC external scores), and unpaired between CPTAC and each independent cohort, each cohort resampled on its own; a difference is shown if its CI excludes 0, without correction for the number of comparisons. R23: the within-site AUC of every Step 4 model in TCGA lung, as for the image probes (pairs from the same tissue-source institution, four institutions with both classes), the AUC within the University of Pittsburgh (19 adenocarcinomas, 14 squamous cell carcinomas), and the seven habitus measures by class within site; the refitted within-site AUC of the Merlin background probe reproduced the recorded 0.787. R24: the rows of the habitus matrix were permuted among the TCGA patients and, separately, among the CPTAC patients (200 permutations, seed 2026), the background-only embeddings were residualized on the permuted measures, and the probe was refitted and applied to CPTAC; P = (1 + placebos at or below the AUC with the real measures)/201. The habitus model was also refitted without each measure in turn. Readings were fixed in advance (shown, holds within site, specific to the measures); all results are in Table S14.

**Further limitations.** The mask kept only the largest connected body region, so separate parts, such as arms beside the trunk, could keep their intensities; in 9 of the 525 scans (seven TCGA-KIRC, one TCGA-LUSC and one late-stage CPTAC-PDA) the field of view cut off the body, and refitting without them lost no flag and added one (Table S12). Sex and age differed between classes in several cohorts (Table S11); they alone predicted all four Duke breast MRI labels (AUC, 0.647–0.812), and reconstruction diameter, which the interface does not report, alone predicted EGFR mutation in NSCLC Radiogenomics (AUC, 0.703). In the refitting sensitivity analysis, whose coverage is not established, ranges were 1.3–1.6 times as wide as the conditional CIs. Unnamed secondary captures were admitted for 17 patients of one cohort, similar series cannot be excluded for the MRI tasks, and the images were analysed with one series rule only, although two other rules left the four metadata flags unchanged. The authors' repository history begins on 5 November 2026; the public repository's history begins on 7 November 2026 (local time; 6 November UTC) and shows plan sections 7o–7r each committed before the commit holding their results. In the literature check, the acquisition rubric was clarified after the first ratings, four included studies remained assessable only from abstracts or a secondary summary after the 17 November 2026 reassessment, the data source of 45 records could not be determined, Scopus, Web of Science and IEEE Xplore were not searched, and 38 of 83 full texts sought could not be obtained; the five LIDC-IDRI studies assessed in full trained and tested within LIDC-IDRI.

**Dates.** De-identification is intended to shift all of a patient's dates by one offset, which keeps their order; we did not verify this for each collection. Dates were used only to choose the earliest study.

**Robustness of the metadata flags (post hoc).** Permutation null means were 0.478–0.499 for every task. A full review of 381 words changed no AUC by 0.005 or more. All four flags remained without clinical-choice words, with a strictly technical model (AUC, 0.723–0.792) and under each of 20 further cross-validation seeds. In the refitting sensitivity analysis their lower limits were 0.668–0.725 for the recentred range and 0.642–0.717 for the resample 2.5th percentiles. A model that saw only which fields were filled, ignoring their values, predicted less well (0.539–0.688). Within-site permutation tests assessed signal beyond the site. In the patient-disjoint screen validation, each of the 11 groups of tasks that share no patient was represented by its mean AUCs.

**Acquisition swap.** The swap was met when the mean shift of the held-out scans towards the thicker class was at least 0.05, its 95% CI excluded 0, and it exceeded the shift under the matched in-plane smoothing control.

**Added lung cohorts.** Labels came from the NSCLC-Radiomics clinical file and from the class letter in the Lung-PET-CT-Dx patient identifier. The metadata screen was run on both new tasks with the open tool, with the Benjamini–Hochberg correction recomputed over 28 tasks. In Lung-PET-CT-Dx, the main-series rule chose for 17 patients (13 adenocarcinoma, 4 squamous) a series of scanner-rendered secondary captures without slice geometry, which stopped the run at its coverage check before any real-label result. In a label-blind amendment, a chosen series without CT slices was set aside and the rule applied again, at most three times per patient; all 17 then had a CT series. No main series of the 26 audited tasks was affected. Slice thickness by class (AUC for squamous cell carcinoma having the higher value): TCGA 0.337, CPTAC 0.359, NSCLC Radiogenomics 0.649 and Lung-PET-CT-Dx 0.494 (95% CI: 0.422, 0.572); in NSCLC-Radiomics every scan had 3-mm slices.

**Strict external test (post hoc).** Each source model was held fixed and the target labels were permuted: a one-sided rank test of the external AUC, exact for targets of up to 200 patients and otherwise with 99 999 permutations, with Holm correction across all 20 full-image and background comparisons. The transfer decisions read by the CI rule comprised 12 tests in the first plan and 8 in the second. On the two added cohorts, every lower bound of the external 95% CI was at most 0.471 and every upper bound at most 0.639.

**Acquisition decoding.** Slice spacing in three bins ($<2$, $2$–$<4$, $\geq 4$ mm); reconstruction diameter above versus below the median; kVp 120 versus other; kernel values with at least 20 scans; contrast administration reported separately as a clinical choice.

**Literature flow.** Of 895 records, 216 passed title screening and 83 of these were sought in full text (37 obtained, five as previews, three as abstracts only, 38 not obtainable). In one of the three kidney studies tested on other institutions' data, these also included three further institutions.

**Software.** The analysis of the two added lung cohorts ran with NumPy 2.4.6 and reproduced all 60 earlier quantities it recomputed within 0.001.

**CPTAC-PDA: scan 1**

| original + body outline | background only (notebook 05) | silhouette (this notebook) |
| --- | --- | --- |
| 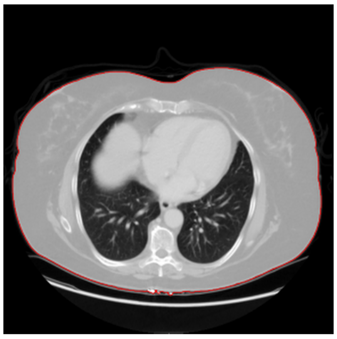 | 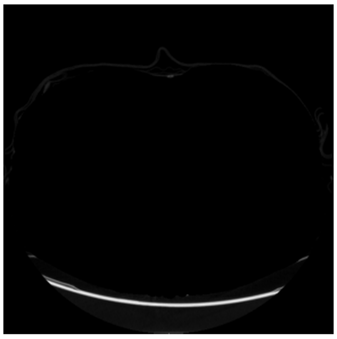 | 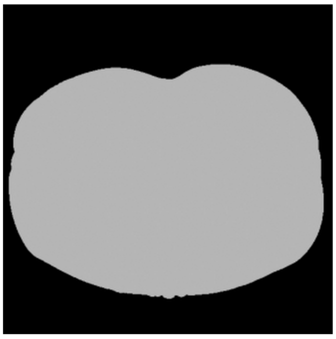 |

**CPTAC-PDA: scan 2**

| original + body outline | background only (notebook 05) | silhouette (this notebook) |
| --- | --- | --- |
| 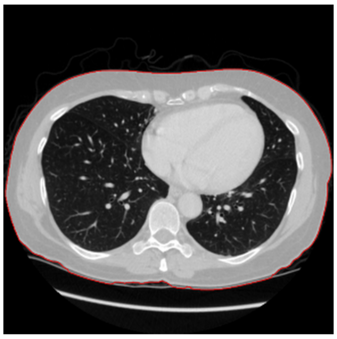 | 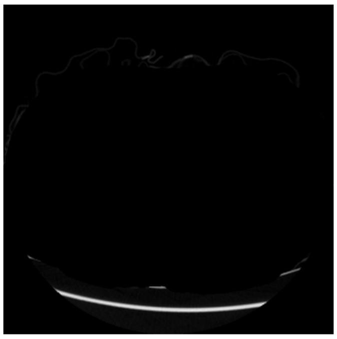 | 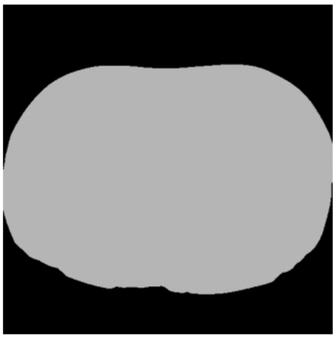 |

**LIDC-IDRI: scan 1**

| original + body outline | background only (notebook 05) | silhouette (this notebook) |
| --- | --- | --- |
| 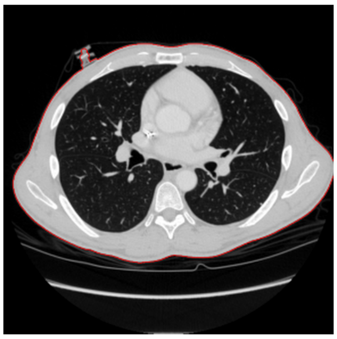 | 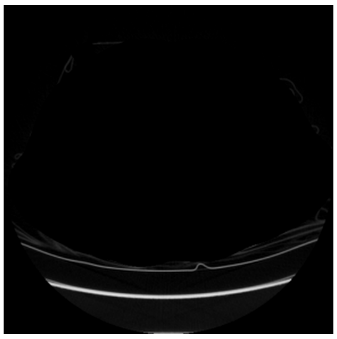 | 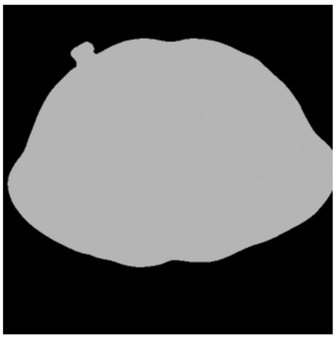 |

**LIDC-IDRI: scan 2**

| original + body outline | background only (notebook 05) | silhouette (this notebook) |
| --- | --- | --- |
| 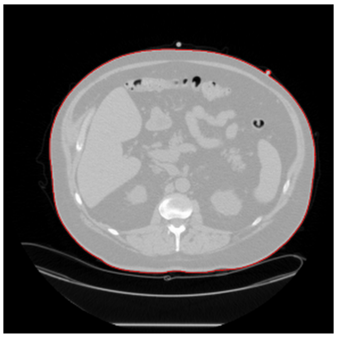 | 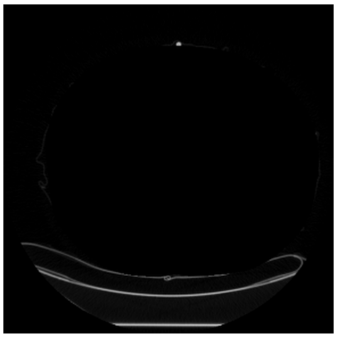 | 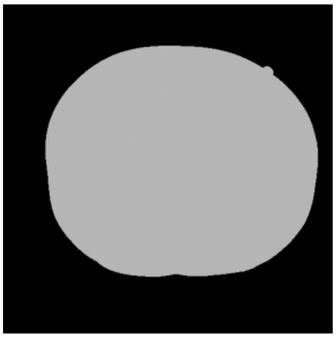 |

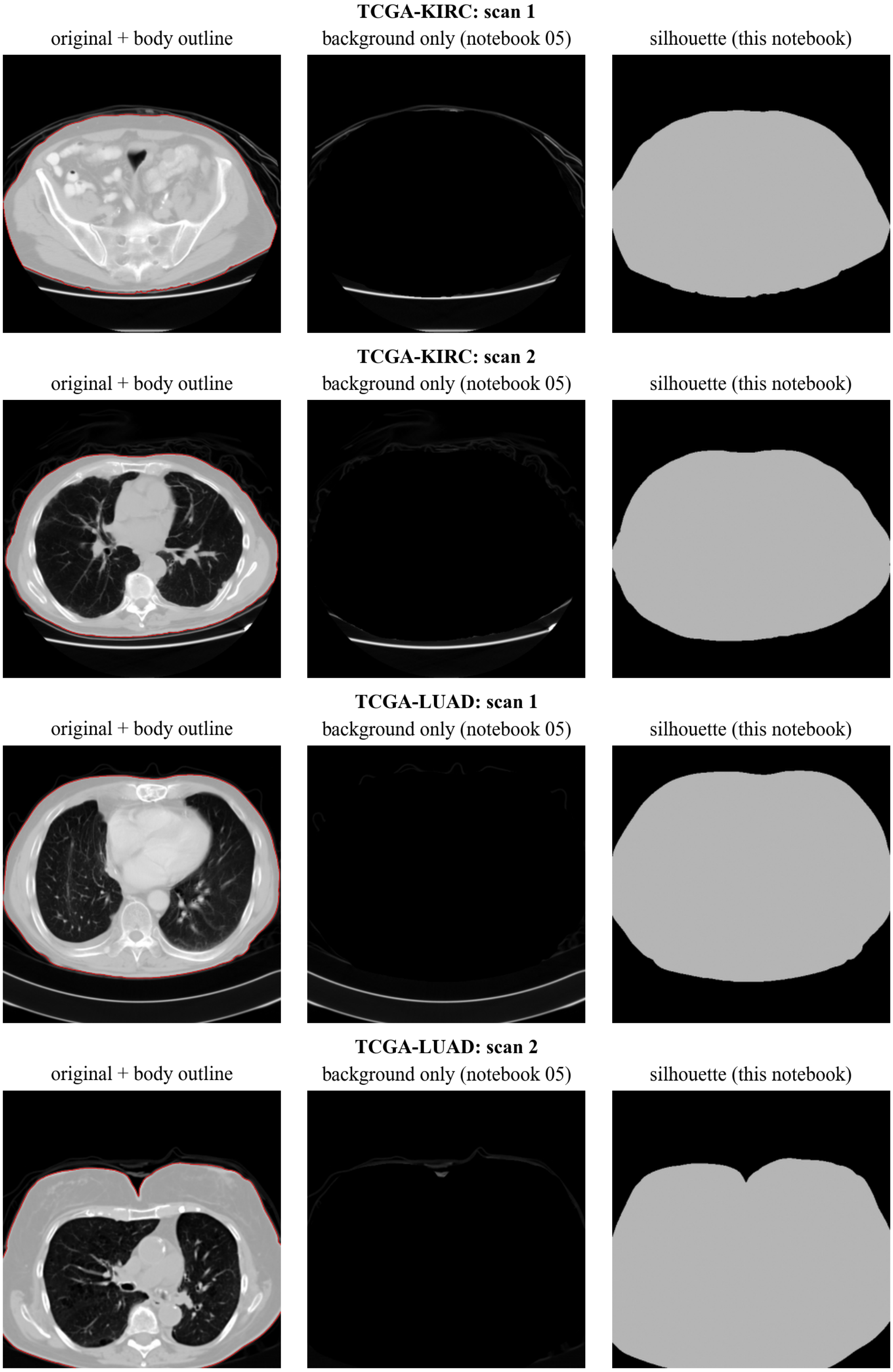



**Fig. S1** Mask quality control for two scans of each flagged task (axial slice with the largest body cross-section): original with the body-mask outline, background only and silhouette. The table and loose objects remain in the background image (all rows); equipment touching the body becomes part of the mask (third row); bodies cut off by the field of view leave straight mask edges (sixth row; rows are numbered across both parts). The examples were chosen without regard to class and do not measure residual tissue across all scans; panel titles name the notebook that produced each image. Images from TCGA-KIRC, TCGA-LUAD and LIDC-IDRI (CC BY 3.0) and CPTAC-PDA (CC BY 4.0), The Cancer Imaging Archive

### 8. Literature search

**Table S6** Search strings (29 October 2026). Semantic Scholar is a relevance search, of which the first 100 results were kept

| Source | Query | Hits | Kept |
| --- | --- | --- | --- |
| Europe PMC | ("TCGA-LUAD" OR "TCGA LUAD") AND ("TCGA-LUSC" OR "TCGA LUSC") AND ("Cancer Imaging Archive" OR "TCIA") AND ("CT" OR "computed tomography") | 30 | 30 |
| Europe PMC | "adenocarcinoma" AND "squamous cell carcinoma" AND ("Cancer Imaging Archive" OR "TCIA") AND ("CT" OR "computed tomography") AND ("radiomics" OR "deep learning" OR "machine learning" OR "convolutional neural network") | 341 | 341 |
| Europe PMC | ("TCGA-KIRC" OR "TCGA KIRC" OR "TCGA-KIRP" OR "TCGA KIRP" OR "TCGA-KICH" OR "TCGA KICH") AND ("Cancer Imaging Archive" OR "TCIA") AND ("CT" OR "computed tomography") | 86 | 86 |
| Europe PMC | "renal cell carcinoma" AND ("subtype" OR "subtypes" OR "papillary" OR "chromophobe") AND ("Cancer Imaging Archive" OR "TCIA") AND ("CT" OR "computed tomography") AND ("radiomics" OR "deep learning" OR "machine learning" OR "convolutional neural network") | 200 | 200 |
| Europe PMC | ("CPTAC-PDA" OR "CPTAC PDA") | 37 | 37 |
| Europe PMC | ("LIDC-IDRI" OR "LIDC") AND ("diagnosis data" OR "tcia-diagnosis-data" OR "patient diagnosis" OR "157 patients" OR "pathologically confirmed" OR "pathologically proven" OR "biopsy-proven") AND ("metastatic" OR "metastasis" OR "metastases") | 45 | 45 |
| PubMed | ("adenocarcinoma"[tiab] AND "squamous"[tiab]) AND ("TCIA"[all] OR "Cancer Imaging Archive"[all] OR "TCGA"[tiab]) AND ("CT"[tiab] OR "computed tomography"[tiab]) AND ("radiomics"[tiab] OR "deep learning"[tiab] OR "machine learning"[tiab] OR "neural network"[tiab]) | 10 | 10 |
| PubMed | ("renal cell carcinoma"[tiab]) AND ("subtype"[tiab] OR "subtypes"[tiab] OR "papillary"[tiab] OR "chromophobe"[tiab]) AND ("TCIA"[all] OR "Cancer Imaging Archive"[all] OR "TCGA"[tiab]) AND ("CT"[tiab] OR "computed tomography"[tiab]) | 12 | 12 |
| PubMed | "CPTAC"[tiab] AND ("pancreatic"[tiab]) AND ("CT"[tiab] OR "computed tomography"[tiab] OR "imaging"[tiab]) | 2 | 2 |
| PubMed | ("LIDC"[tiab] OR "LIDC-IDRI"[tiab]) AND ("metastatic"[tiab] OR "metastasis"[tiab] OR "metastases"[tiab]) | 8 | 8 |
| arXiv | all:TCIA AND all:adenocarcinoma AND all:squamous | 1 | 1 |
| arXiv | all:"TCGA-LUAD" | 10 | 10 |
| arXiv | all:TCIA AND all:"renal cell carcinoma" | 1 | 1 |
| arXiv | all:"TCGA-KIRC" | 6 | 6 |
| arXiv | all:"CPTAC-PDA" | 0 | 0 |
| arXiv | all:LIDC AND all:metastatic | 0 | 0 |
| Semantic Scholar | CT lung adenocarcinoma squamous cell carcinoma classification TCGA TCIA | 344 | 100 |
| Semantic Scholar | CT renal cell carcinoma subtype classification TCGA TCIA | 219 | 100 |
| Semantic Scholar | CPTAC-PDA pancreatic CT | 107 | 100 |
| Semantic Scholar | LIDC-IDRI primary lung cancer versus metastatic classification diagnosis data | 15 | 15 |

The 895 unique records were screened against the protocol criteria, with each decision and its reason recorded for checking; reference lists of the included studies were then searched once

### 9. Image probes of the unflagged CT tasks

**Table S8** Image probes of the 15 CT tasks not flagged by the metadata screen: AUC (95% CI), P and q (silhouette: AUC, P and q)

| Task | Patients | Metadata only | CT-FM full image | CT-FM background only | CT-FM silhouette | Merlin full image | Merlin background only | Merlin silhouette |
|---|---|---|---|---|---|---|---|---|
| LIDC-IDRI: benign vs malignant | 130 | 0.688 | 0.737 (0.654–0.819); P 0.001, q 0.015[a] | 0.579 (0.487–0.673); P 0.051, q 0.382 | 0.511; P 0.330, q 0.811 | 0.619 (0.528–0.707); P 0.087, q 0.321 | 0.527 (0.425–0.629); P 0.040, q 0.600 | 0.624; P 0.005, q 0.075 |
| TCGA-LIHC: grade | 75 | 0.688 | 0.454 (0.335–0.562); P 0.574, q 0.717 | 0.484 (0.364–0.604); P 0.700, q 0.808 | 0.528; P 0.438, q 0.811 | 0.498 (0.386–0.607); P 0.423, q 0.634 | 0.565 (0.436–0.689); P 0.347, q 0.654 | 0.490; P 0.491, q 0.818 |
| TCGA-KIRC: stage | 236 | 0.615 | 0.594 (0.525–0.660); P 0.059, q 0.221 | 0.493 (0.426–0.560); P 0.512, q 0.808 | 0.585; P 0.017, q 0.255 | 0.572 (0.501–0.641); P 0.040, q 0.321 | 0.509 (0.438–0.577); P 0.348, q 0.654 | 0.566; P 0.142, q 0.532 |
| NSCLC Radiogenomics: histology | 199 | 0.604 | 0.608 (0.514–0.695); P 0.018, q 0.135 | 0.620 (0.535–0.704); P 0.134, q 0.503 | 0.601; P 0.064, q 0.480 | 0.635 (0.538–0.720); P 0.101, q 0.321 | 0.570 (0.480–0.666); P 0.349, q 0.654 | 0.581; P 0.229, q 0.687 |
| TCGA-BLCA: stage | 106 | 0.598 | 0.489 (0.392–0.585); P 0.391, q 0.684 | 0.515 (0.425–0.612); P 0.397, q 0.808 | 0.314; P 0.961, q 0.961 | 0.486 (0.392–0.585); P 0.703, q 0.753 | 0.433 (0.334–0.540); P 0.876, q 0.943 | 0.364; P 0.947, q 0.947 |
| NSCLC Radiogenomics: EGFR mutation | 166 | 0.554 | 0.607 (0.511–0.710); P 0.087, q 0.261 | 0.591 (0.490–0.686); P 0.024, q 0.360 | 0.576; P 0.233, q 0.723 | 0.565 (0.472–0.657); P 0.189, q 0.429 | 0.378 (0.293–0.466); P 0.943, q 0.943 | 0.508; P 0.624, q 0.843 |
| TCGA-LIHC: stage | 73 | 0.528 | 0.462 (0.339–0.584); P 0.821, q 0.821 | 0.480 (0.334–0.622); P 0.652, q 0.808 | 0.457; P 0.922, q 0.961 | 0.665 (0.529–0.787); P 0.048, q 0.321 | 0.394 (0.272–0.523); P 0.917, q 0.943 | 0.538; P 0.122, q 0.532 |
| TCGA-KIRC: grade | 236 | 0.510 | 0.575 (0.510–0.639); P 0.046, q 0.221 | 0.531 (0.467–0.594); P 0.086, q 0.430 | 0.488; P 0.641, q 0.811 | 0.535 (0.464–0.601); P 0.107, q 0.321 | 0.525 (0.460–0.590); P 0.310, q 0.654 | 0.541; P 0.325, q 0.804 |
| TCGA-UCEC: grade | 64 | 0.494 | 0.552 (0.428–0.671); P 0.345, q 0.684 | 0.514 (0.391–0.632); P 0.473, q 0.808 | 0.497; P 0.514, q 0.811 | 0.488 (0.362–0.619); P 0.572, q 0.712 | 0.498 (0.363–0.632); P 0.758, q 0.943 | 0.600; P 0.689, q 0.843 |
| HCC-TACE-Seg: stage | 105 | 0.479 | 0.532 (0.430–0.632); P 0.433, q 0.684 | 0.499 (0.404–0.595); P 0.681, q 0.808 | 0.452; P 0.605, q 0.811 | 0.461 (0.365–0.558); P 0.534, q 0.712 | 0.589 (0.487–0.690); P 0.167, q 0.654 | 0.512; P 0.458, q 0.818 |
| CPTAC-CCRCC: grade | 63 | 0.431 | 0.587 (0.446–0.719); P 0.137, q 0.343 | 0.432 (0.302–0.568); P 0.610, q 0.808 | 0.396; P 0.703, q 0.811 | 0.561 (0.416–0.698); P 0.229, q 0.429 | 0.528 (0.388–0.671); P 0.476, q 0.793 | 0.376; P 0.811, q 0.869 |
| NSCLC Radiogenomics: KRAS mutation | 165 | 0.426 | 0.497 (0.410–0.587); P 0.509, q 0.694 | 0.391 (0.306–0.487); P 0.967, q 0.967 | 0.450; P 0.608, q 0.811 | 0.568 (0.474–0.662); P 0.228, q 0.429 | 0.506 (0.417–0.596); P 0.734, q 0.943 | 0.513; P 0.731, q 0.843 |
| CPTAC-CCRCC: stage | 64 | 0.392 | 0.446 (0.326–0.569); P 0.797, q 0.821 | 0.418 (0.297–0.550); P 0.818, q 0.876 | 0.433; P 0.692, q 0.811 | 0.419 (0.290–0.560); P 0.802, q 0.802 | 0.548 (0.401–0.678); P 0.233, q 0.654 | 0.517; P 0.375, q 0.804 |
| CPTAC-UCEC: grade | 69 | 0.370 | 0.557 (0.424–0.684); P 0.456, q 0.684 | 0.614 (0.463–0.757); P 0.303, q 0.808 | 0.555; P 0.241, q 0.723 | 0.478 (0.344–0.609); P 0.412, q 0.634 | 0.551 (0.417–0.681); P 0.306, q 0.654 | 0.590; P 0.083, q 0.532 |
| CPTAC-PDA: grade | 71 | 0.369 | 0.421 (0.291–0.561); P 0.692, q 0.798 | 0.561 (0.431–0.687); P 0.521, q 0.808 | 0.586; P 0.109, q 0.545 | 0.471 (0.350–0.600); P 0.617, q 0.712 | 0.487 (0.358–0.616); P 0.600, q 0.900 | 0.454; P 0.715, q 0.843 |

[a] Flagged probe (lower bound of the 95% confidence interval $\geq 0.60$ and $q < 0.05$). P, Monte Carlo permutation P (999 permutations); q, Benjamini–Hochberg-adjusted P over the 15 tasks per encoder and input. No background-only probe was flagged. Silhouette analyses were post hoc. Metadata only, the metadata model refitted on the same patients; for TCGA-BLCA stage, one scan could not be read, so this value (0.598, 106 patients) differs from Table S15 (0.625, 107 patients)

### 10. Source of the signal after body masking (post hoc)

The four experiments of Step 4 of the article (G1–G4) were written into section 7o of the analysis plan on 7 November 2026, after every earlier result had been seen and before any of their images, masks or embeddings existed. Their settings and the readings fixed in advance are given in the supplementary methods (section 7). Files: results/12_image_experiments and results/13_cnn of the analysis repository.

**Table S13** (a) Automatic tumour detection by cohort and class (TotalSegmentator, task lung_nodules; largest connected component)

| Cohort | Class | Patients | Tumour detected | Share |
| --- | --- | --- | --- | --- |
| TCGA lung | TCGA-LUAD | 67 | 60 | 90% |
| TCGA lung | TCGA-LUSC | 37 | 36 | 97% |
| CPTAC lung | CPTAC-LUAD | 37 | 36 | 97% |
| CPTAC lung | CPTAC-LSCC | 36 | 34 | 94% |
| NSCLC Radiogenomics | adenocarcinoma | 166 | 161 | 97% |
| NSCLC Radiogenomics | squamous cell carcinoma | 33 | 33 | 100% |
| NSCLC-Radiomics | adenocarcinoma | 51 | 50 | 98% |
| NSCLC-Radiomics | squamous cell carcinoma | 152 | 144 | 95% |
| Lung-PET-CT-Dx | adenocarcinoma | 251 | 246 | 98% |
| Lung-PET-CT-Dx | squamous cell carcinoma | 61 | 60 | 98% |
| LIDC-IDRI: primary vs metastatic | metastatic | 51 | 48 | 94% |
| LIDC-IDRI: primary vs metastatic | primary lung cancer | 43 | 40 | 93% |

All 985 scans were segmented and embedded with every input. Check of the automatic tumour against the manual GTV-1 contours of NSCLC-Radiomics: overlap (Dice coefficient above 0.1) in 76% of 203 patients; median Dice coefficient 0.71; at least 70% was required by the plan for the tumour-only results to be interpreted. Patients without a detected tumour were left out of the tumour-only analyses

**Table S13** (b) Lungs-only and tumour-only probes within each cohort (G1): cross-validated AUC

| Cohort | Input | Encoder | Patients (left out) | AUC (95% CI) | P |
| --- | --- | --- | --- | --- | --- |
| TCGA lung | lungs only | CT-FM | 104 (0) | 0.699 (0.606–0.794) | 0.004 |
| TCGA lung | lungs only | Merlin | 104 (0) | 0.581 (0.468–0.689) | 0.138 |
| TCGA lung | tumour only | CT-FM | 96 (8) | 0.574 (0.462–0.678) | 0.112 |
| TCGA lung | tumour only | Merlin | 96 (8) | 0.563 (0.454–0.662) | 0.420 |
| CPTAC lung | lungs only | CT-FM | 73 (0) | 0.555 (0.437–0.670) | 0.169 |
| CPTAC lung | lungs only | Merlin | 73 (0) | 0.607 (0.484–0.724) | 0.048 |
| CPTAC lung | tumour only | CT-FM | 70 (3) | 0.492 (0.380–0.614) | 0.181 |
| CPTAC lung | tumour only | Merlin | 70 (3) | 0.517 (0.394–0.643) | 0.161 |
| NSCLC Radiogenomics | lungs only | CT-FM | 199 (0) | 0.620 (0.532–0.701) | 0.015 |
| NSCLC Radiogenomics | lungs only | Merlin | 199 (0) | 0.690 (0.603–0.770) | 0.006 |
| NSCLC Radiogenomics | tumour only | CT-FM | 194 (5) | 0.537 (0.435–0.641) | 0.314 |
| NSCLC Radiogenomics | tumour only | Merlin | 194 (5) | 0.473 (0.377–0.572) | 0.420 |
| NSCLC-Radiomics | lungs only | CT-FM | 203 (0) | 0.521 (0.436–0.606) | 0.146 |
| NSCLC-Radiomics | lungs only | Merlin | 203 (0) | 0.513 (0.431–0.592) | 0.669 |
| NSCLC-Radiomics | tumour only | CT-FM | 194 (9) | 0.492 (0.404–0.577) | 0.264 |
| NSCLC-Radiomics | tumour only | Merlin | 194 (9) | 0.393 (0.312–0.477) | 0.983 |
| Lung-PET-CT-Dx | lungs only | CT-FM | 312 (0) | 0.569 (0.499–0.637) | 0.066 |
| Lung-PET-CT-Dx | lungs only | Merlin | 312 (0) | 0.408 (0.339–0.485) | 0.918 |
| Lung-PET-CT-Dx | tumour only | CT-FM | 306 (6) | 0.650 (0.576–0.717) | 0.002 |
| Lung-PET-CT-Dx | tumour only | Merlin | 306 (6) | 0.583 (0.505–0.656) | 0.164 |
| LIDC-IDRI: primary vs metastatic | lungs only | CT-FM | 94 (0) | 0.694 (0.591–0.785) | 0.003 |
| LIDC-IDRI: primary vs metastatic | lungs only | Merlin | 94 (0) | 0.665 (0.566–0.762) | 0.006 |
| LIDC-IDRI: primary vs metastatic | tumour only | CT-FM | 88 (6) | 0.683 (0.583–0.782) | 0.036 |
| LIDC-IDRI: primary vs metastatic | tumour only | Merlin | 88 (6) | 0.614 (0.501–0.719) | 0.163 |

Five repeats of stratified five-fold cross-validation with the probe of the main analysis. Left out: patients without a detected tumour. P, Monte Carlo permutation P (999 permutations), uncorrected; these internal AUCs are descriptive

**Table S13** (c) Transfer of the TCGA lungs-only and tumour-only probes to the four lung cohorts (G1)

| Input | Encoder | Target | Patients | External AUC (95% CI) | P | P, Holm (16) | Transfers |
| --- | --- | --- | --- | --- | --- | --- | --- |
| lungs only | CT-FM | CPTAC lung | 73 | 0.538 (0.402–0.672) | 0.290 | 1.000 | no |

| Input | Encoder | Target | Patients | External AUC (95% CI) | P | P, Holm (16) | Transfers |
| --- | --- | --- | --- | --- | --- | --- | --- |
| lungs only | CT-FM | NSCLC Radiogenomics | 199 | 0.466 (0.367–0.575) | 0.730 | 1.000 | no |
| lungs only | CT-FM | NSCLC-Radiomics | 203 | 0.453 (0.362–0.548) | 0.844 | 1.000 | no |
| lungs only | CT-FM | Lung-PET-CT-Dx | 312 | 0.513 (0.437–0.587) | 0.379 | 1.000 | no |
| lungs only | Merlin | CPTAC lung | 73 | 0.625 (0.493–0.754) | 0.033 | 0.461 | no |
| lungs only | Merlin | NSCLC Radiogenomics | 199 | 0.529 (0.412–0.642) | 0.301 | 1.000 | no |
| lungs only | Merlin | NSCLC-Radiomics | 203 | 0.554 (0.466–0.640) | 0.129 | 1.000 | no |
| lungs only | Merlin | Lung-PET-CT-Dx | 312 | 0.506 (0.422–0.588) | 0.444 | 1.000 | no |
| tumour only | CT-FM | CPTAC lung | 70 | 0.628 (0.500–0.762) | 0.033 | 0.461 | no |
| tumour only | CT-FM | NSCLC Radiogenomics | 194 | 0.462 (0.375–0.557) | 0.754 | 1.000 | no |
| tumour only | CT-FM | NSCLC-Radiomics | 194 | 0.491 (0.389–0.583) | 0.572 | 1.000 | no |
| tumour only | CT-FM | Lung-PET-CT-Dx | 306 | 0.584 (0.496–0.671) | 0.021 | 0.322 | no |
| tumour only | Merlin | CPTAC lung | 70 | 0.565 (0.416–0.705) | 0.181 | 1.000 | no |
| tumour only | Merlin | NSCLC Radiogenomics | 194 | 0.387 (0.284–0.504) | 0.979 | 1.000 | no |
| tumour only | Merlin | NSCLC-Radiomics | 194 | 0.554 (0.454–0.645) | 0.129 | 1.000 | no |
| tumour only | Merlin | Lung-PET-CT-Dx | 306 | 0.611 (0.523–0.698) | 0.004 | 0.065 | no |

P, one-sided test with the source model held fixed and the target labels permuted (exact for targets of up to 200 patients, otherwise 99 999 permutations). Transfers: external 95% CI above 0.5 and Holm-corrected $P < 0.05$

**Table S13** (d) Habitus and positioning measures by class in the five lung cohorts (G2)

| Cohort | Measure | Scans | Adenocarcinoma, median (IQR) | Squamous cell carcinoma, median (IQR) | AUC, higher in squamous cell carcinoma (95% CI) |
| --- | --- | --- | --- | --- | --- |
| TCGA lung | anteroposterior-to-lateral body diameter ratio | 103 | 0.77 (0.72–0.82) | 0.78 (0.74–0.82) | 0.540 (0.426–0.655) |
| TCGA lung | subcutaneous fat area, $cm^2$ | 103 | 123 (82–169) | 135 (82–171) | 0.529 (0.407–0.651) |
| TCGA lung | arms beside the trunk, share of scans | 103 | 2% | 8% | 0.533 (0.492–0.583) |
| TCGA lung | table height, mm | 103 | 39 (24–51) | 31 (19–50) | 0.434 (0.309–0.553) |
| TCGA lung | offset of the body centroid from the image centre, mm | 103 | 13 (7–21) | 12 (7–22) | 0.489 (0.366–0.607) |
| TCGA lung | scan length, mm | 103 | 316 (283–347) | 350 (320–438) | 0.686 (0.579–0.784) |
| TCGA lung | lung volume, L | 103 | 3.95 (2.72–4.65) | 4.48 (3.47–5.36) | 0.624 (0.510–0.742) |
| CPTAC lung | anteroposterior-to-lateral body diameter ratio | 73 | 0.75 (0.68–0.80) | 0.78 (0.75–0.82) | 0.626 (0.491–0.756) |
| CPTAC lung | subcutaneous fat area, $cm^2$ | 73 | 147 (106–170) | 126 (85–171) | 0.412 (0.279–0.547) |
| CPTAC lung | arms beside the trunk, share of scans | 73 | 0% | 0% | 0.500 (0.500–0.500) |
| CPTAC lung | table height, mm | 73 | 54 (33–79) | 52 (39–72) | 0.498 (0.363–0.628) |
| CPTAC lung | offset of the body centroid from the image centre, mm | 73 | 11 (5–22) | 15 (9–24) | 0.580 (0.444–0.711) |
| CPTAC lung | scan length, mm | 73 | 322 (301–365) | 354 (330–419) | 0.668 (0.541–0.788) |
| CPTAC lung | lung volume, L | 73 | 4.44 (3.29–5.54) | 5.75 (4.55–6.74) | 0.709 (0.581–0.822) |
| NSCLC Radiogenomics | anteroposterior-to-lateral body diameter ratio | 199 | 0.73 (0.68–0.78) | 0.75 (0.69–0.80) | 0.540 (0.425–0.656) |
| NSCLC Radiogenomics | subcutaneous fat area, $cm^2$ | 199 | 137 (100–180) | 155 (122–199) | 0.597 (0.491–0.692) |
| NSCLC Radiogenomics | arms beside the trunk, share of scans | 199 | 2% | 6% | 0.518 (0.482–0.566) |
| NSCLC Radiogenomics | table height, mm | 199 | 61 (44–78) | 63 (48–85) | 0.554 (0.449–0.658) |
| NSCLC Radiogenomics | offset of the body centroid from the image centre, mm | 199 | 10 (5–18) | 14 (7–20) | 0.580 (0.480–0.678) |
| NSCLC Radiogenomics | scan length, mm | 199 | 326 (301–376) | 356 (312–840) | 0.615 (0.510–0.719) |
| NSCLC Radiogenomics | lung volume, L | 199 | 4.42 (3.56–5.37) | 5.15 (3.66–6.01) | 0.607 (0.488–0.718) |
| NSCLC-Radiomics | anteroposterior-to-lateral body diameter ratio | 203 | 0.68 (0.65–0.75) | 0.71 (0.66–0.76) | 0.554 (0.459–0.652) |
| NSCLC-Radiomics | subcutaneous fat area, $cm^2$ | 203 | 125 (101–168) | 129 (83–172) | 0.471 (0.384–0.557) |
| NSCLC-Radiomics | arms beside the trunk, share of scans | 203 | 2% | 1% | 0.497 (0.472–0.516) |
| NSCLC-Radiomics | table height, mm | 203 | 124 (112–138) | 125 (111–140) | 0.516 (0.426–0.608) |
| NSCLC-Radiomics | offset of the body centroid from the image centre, mm | 203 | 15 (11–21) | 14 (8–21) | 0.472 (0.389–0.561) |
| NSCLC-Radiomics | scan length, mm | 203 | 366 (315–402) | 390 (324–402) | 0.559 (0.472–0.642) |

| Cohort | Measure | Scans | Adenocarcinoma, median (IQR) | Squamous cell carcinoma, median (IQR) | AUC, higher in squamous cell carcinoma (95% CI) |
| --- | --- | --- | --- | --- | --- |
| NSCLC-Radiomics | lung volume, L | 203 | 3.69 (3.04–4.25) | 4.11 (3.48–5.04) | 0.626 (0.544–0.712) |
| Lung-PET-CT-Dx | anteroposterior-to-lateral body diameter ratio | 312 | 0.74 (0.70–0.79) | 0.76 (0.72–0.80) | 0.573 (0.494–0.651) |
| Lung-PET-CT-Dx | subcutaneous fat area, $cm^2$ | 312 | 119 (84–149) | 87 (64–121) | 0.340 (0.271–0.410) |
| Lung-PET-CT-Dx | arms beside the trunk, share of scans | 312 | 4% | 3% | 0.496 (0.474–0.525) |
| Lung-PET-CT-Dx | table height, mm | 312 | 58 (39–67) | 56 (45–64) | 0.499 (0.427–0.569) |
| Lung-PET-CT-Dx | offset of the body centroid from the image centre, mm | 312 | 15 (9–23) | 17 (9–23) | 0.524 (0.444–0.604) |
| Lung-PET-CT-Dx | scan length, mm | 312 | 270 (240–300) | 275 (250–300) | 0.517 (0.433–0.592) |
| Lung-PET-CT-Dx | lung volume, L | 312 | 3.85 (2.94–4.73) | 4.28 (3.26–5.05) | 0.565 (0.481–0.646) |

AUC, the probability that a squamous cell carcinoma has the higher value; 95% CI from 2000 patient bootstrap resamples. Body diameter ratio, fat area and arms on the axial slice of largest lung area. One TCGA scan had no value for the measures. Medians and shares were added after the results had been seen (descriptive). IQR, interquartile range

**Table S13** (e) Habitus model and background-only probe with the habitus measures removed (G2): TCGA lung and transfer to the four lung cohorts

| Model | Encoder | Evaluated on | Patients | AUC (95% CI) | P | P, Holm (12) | Transfers |
| --- | --- | --- | --- | --- | --- | --- | --- |
| habitus model | – | TCGA lung (cross-validated) | 104 | 0.630 (0.518–0.738) | – | – | – |
| background only, habitus removed | CT-FM | TCGA lung (cross-validated) | 104 | 0.588 (0.490–0.686) | – | – | – |
| background only, habitus removed | Merlin | TCGA lung (cross-validated) | 104 | 0.760 (0.669–0.845) | – | – | – |
| habitus model | – | CPTAC lung | 73 | 0.708 (0.584–0.821) | 0.001 | 0.012 | yes |
| habitus model | – | NSCLC Radiogenomics | 199 | 0.669 (0.570–0.770) | 0.001 | 0.011 | yes |
| habitus model | – | NSCLC-Radiomics | 203 | 0.606 (0.520–0.694) | 0.011 | 0.113 | no |
| habitus model | – | Lung-PET-CT-Dx | 312 | 0.540 (0.459–0.618) | 0.168 | 1.000 | no |
| background only, habitus removed | CT-FM | CPTAC lung | 73 | 0.560 (0.423–0.691) | 0.192 | 1.000 | no |
| background only, habitus removed | CT-FM | NSCLC Radiogenomics | 199 | 0.393 (0.293–0.500) | 0.974 | 1.000 | no |
| background only, habitus removed | CT-FM | NSCLC-Radiomics | 203 | 0.495 (0.401–0.586) | 0.545 | 1.000 | no |
| background only, habitus removed | CT-FM | Lung-PET-CT-Dx | 312 | 0.558 (0.474–0.637) | 0.078 | 0.623 | no |
| background only, habitus removed | Merlin | CPTAC lung | 73 | 0.650 (0.524–0.771) | 0.013 | 0.121 | no |
| background only, habitus removed | Merlin | NSCLC Radiogenomics | 199 | 0.429 (0.325–0.544) | 0.902 | 1.000 | no |
| background only, habitus removed | Merlin | NSCLC-Radiomics | 203 | 0.470 (0.373–0.567) | 0.740 | 1.000 | no |
| background only, habitus removed | Merlin | Lung-PET-CT-Dx | 312 | 0.490 (0.409–0.572) | 0.600 | 1.000 | no |

Habitus model, logistic regression on the seven measures of part (d). Habitus removed: each dimension of the background-only embedding regressed linearly on the seven measures, fitted on training data only, and the residuals probed. P, one-sided test with the source model held fixed and the target labels permuted (exact for targets of up to 200 patients, otherwise 99 999 permutations). Transfers: external 95% CI above 0.5 and Holm-corrected $P < 0.05$. By the CI alone, the Merlin probe with habitus removed still met the transfer rule on CPTAC lung, and the habitus model on NSCLC-Radiomics

**Table S13** (f) Probes at harmonized geometry (G3): TCGA lung and transfer to the four lung cohorts

| Input | Encoder | Evaluated on | Patients | AUC (95% CI) | P | P, Holm (16) | Transfers |
| --- | --- | --- | --- | --- | --- | --- | --- |
| background only, harmonized | CT-FM | TCGA lung (cross-validated) | 104 | 0.692 (0.5998–0.782) | 0.019 | – | – |
| background only, harmonized | Merlin | TCGA lung (cross-validated) | 104 | 0.784 (0.685–0.874) | 0.001 | – | – |
| full image, harmonized | CT-FM | TCGA lung (cross-validated) | 104 | 0.623 (0.532–0.719) | 0.050 | – | – |
| full image, harmonized | Merlin | TCGA lung (cross-validated) | 104 | 0.701 (0.5998–0.792) | 0.006 | – | – |
| background only, harmonized | CT-FM | CPTAC lung | 73 | 0.606 (0.476–0.729) | 0.061 | 0.713 | no |
| background only, harmonized | CT-FM | NSCLC Radiogenomics | 199 | 0.586 (0.478–0.689) | 0.059 | 0.713 | no |
| background only, harmonized | CT-FM | NSCLC-Radiomics | 203 | 0.543 (0.455–0.628) | 0.181 | 1.000 | no |
| background only, harmonized | CT-FM | Lung-PET-CT-Dx | 312 | 0.491 (0.409–0.575) | 0.582 | 1.000 | no |
| background only, harmonized | Merlin | CPTAC lung | 73 | 0.667 (0.528–0.797) | 0.007 | 0.108 | no |
| background only, harmonized | Merlin | NSCLC Radiogenomics | 199 | 0.495 (0.398–0.604) | 0.534 | 1.000 | no |
| background only, harmonized | Merlin | NSCLC-Radiomics | 203 | 0.530 (0.436–0.621) | 0.262 | 1.000 | no |
| background only, harmonized | Merlin | Lung-PET-CT-Dx | 312 | 0.495 (0.415–0.573) | 0.551 | 1.000 | no |
| full image, harmonized | CT-FM | CPTAC lung | 73 | 0.529 (0.394–0.664) | 0.341 | 1.000 | no |
| full image, harmonized | CT-FM | NSCLC Radiogenomics | 199 | 0.574 (0.461–0.684) | 0.089 | 0.892 | no |
| full image, harmonized | CT-FM | NSCLC-Radiomics | 203 | 0.532 (0.440–0.626) | 0.246 | 1.000 | no |
| full image, harmonized | CT-FM | Lung-PET-CT-Dx | 312 | 0.578 (0.500–0.653) | 0.029 | 0.377 | no |
| full image, harmonized | Merlin | CPTAC lung | 73 | 0.715 (0.588–0.834) | 0.001 | 0.010 | yes |
| full image, harmonized | Merlin | NSCLC Radiogenomics | 199 | 0.550 (0.429–0.670) | 0.182 | 1.000 | no |

| Input | Encoder | Evaluated on | Patients | AUC (95% CI) | P | P, Holm (16) | Transfers |
| --- | --- | --- | --- | --- | --- | --- | --- |
| full image, harmonized | Merlin | NSCLC-Radiomics | 203 | 0.556 (0.471–0.648) | 0.115 | 1.000 | no |
| full image, harmonized | Merlin | Lung-PET-CT-Dx | 312 | 0.580 (0.507–0.656) | 0.026 | 0.364 | no |

Every scan resampled to 1 × 1 mm in-plane and 5-mm slabs and cropped to a 360 × 360 mm field centred on the body and to the range from 20 mm above to 20 mm below the lungs. For TCGA lung, P is the Monte Carlo permutation P of the cross-validated probe (uncorrected); for the targets, p, one-sided test with the source model held fixed and the target labels permuted (exact for targets of up to 200 patients, otherwise 99 999 permutations). Transfers: external 95% CI above 0.5 and Holm-corrected $P < 0.05$

**Table S13** (g) 3D ResNet-18 trained from scratch on the harmonized volumes (G4): TCGA lung and transfer to the four lung cohorts

| Input | Evaluated on | Patients | AUC (95% CI) | P | P, Holm (8) | Transfers |
| --- | --- | --- | --- | --- | --- | --- |
| full image | TCGA lung (cross-validated) | 104 | 0.640 (0.531–0.745) | – | – | – |
| background only | TCGA lung (cross-validated) | 104 | 0.827 (0.747–0.899) | – | – | – |
| full image | CPTAC lung | 73 | 0.547 (0.414–0.675) | 0.249 | 1.000 | no |
| full image | NSCLC Radiogenomics | 199 | 0.601 (0.496–0.703) | 0.033 | 0.267 | no |
| full image | NSCLC-Radiomics | 203 | 0.521 (0.430–0.618) | 0.328 | 1.000 | no |
| full image | Lung-PET-CT-Dx | 312 | 0.535 (0.453–0.614) | 0.202 | 1.000 | no |
| background only | CPTAC lung | 73 | 0.605 (0.470–0.735) | 0.063 | 0.443 | no |
| background only | NSCLC Radiogenomics | 199 | 0.519 (0.404–0.630) | 0.367 | 1.000 | no |
| background only | NSCLC-Radiomics | 203 | 0.550 (0.460–0.644) | 0.140 | 0.843 | no |
| background only | Lung-PET-CT-Dx | 312 | 0.493 (0.410–0.572) | 0.571 | 1.000 | no |

TCGA lung: five-fold cross-validation, out-of-fold predictions averaged over three training seeds. Targets: three networks trained on all 104 TCGA patients, predictions averaged. Under shuffled labels (one seed) the cross-validated AUC was 0.544 (full image) and 0.534 (background only). Background only minus full image in TCGA lung: 0.187 (95% CI 0.092–0.290; paired patient bootstrap, added after the results had been seen). P, one-sided test with the source model held fixed and the target labels permuted (exact for targets of up to 200 patients, otherwise 99 999 permutations). Transfers: external 95% CI above 0.5 and Holm-corrected $P < 0.05$

**Table S13** (h) Readings by the rules fixed in advance (plan section 7o)

| Experiment | Model | Transfers (external CI above 0.5 and Holm-corrected $P < 0.05$) | Reading |
| --- | --- | --- | --- |
| G1 | lungs only, CT-FM | independent cohorts: 0 of 3; CPTAC lung: no | no transferable signal |
| G1 | lungs only, Merlin | independent cohorts: 0 of 3; CPTAC lung: no | no transferable signal |
| G1 | tumour only, CT-FM | independent cohorts: 0 of 3; CPTAC lung: no | no transferable signal |
| G1 | tumour only, Merlin | independent cohorts: 0 of 3; CPTAC lung: no | no transferable signal |
| G2 | habitus, CT-FM | habitus model to CPTAC lung: yes; background only with habitus removed: no | not applicable: the CT-FM background probe had not transferred before adjustment |
| G2 | habitus, Merlin | habitus model to CPTAC lung: yes; background only with habitus removed: no | accounts for the CPTAC transfer |
| G3 | background only, harmonized, CT-FM | CI in TCGA includes 0.5: no; CPTAC lung: no | reduces it |
| G3 | background only, harmonized, Merlin | CI in TCGA includes 0.5: no; CPTAC lung: no | reduces it |
| G4 | 3D network, full image | independent cohorts: 0 of 3; CPTAC lung: no | no transferable signal |
| G4 | 3D network, background only | independent cohorts: 0 of 3; CPTAC lung: no | no transferable signal |

G1 and G4: generalizes, if the model transfers to at least two of the three independent cohorts; behaves like the background, if to CPTAC lung only; otherwise no transferable signal. G2: habitus accounts for the CPTAC transfer if the habitus model transfers to CPTAC lung and the background-only probe with habitus removed no longer does. G3: harmonization removes the signal after body masking if the internal CI in TCGA includes 0.5 and the probe no longer transfers to CPTAC lung; does not remove it if it still transfers; otherwise reduces it. By the CI alone, without the Holm-corrected test, the Merlin readings of G2 and G3 would be "does not account for it" and "does not remove it"

### 11. Supplementary figures

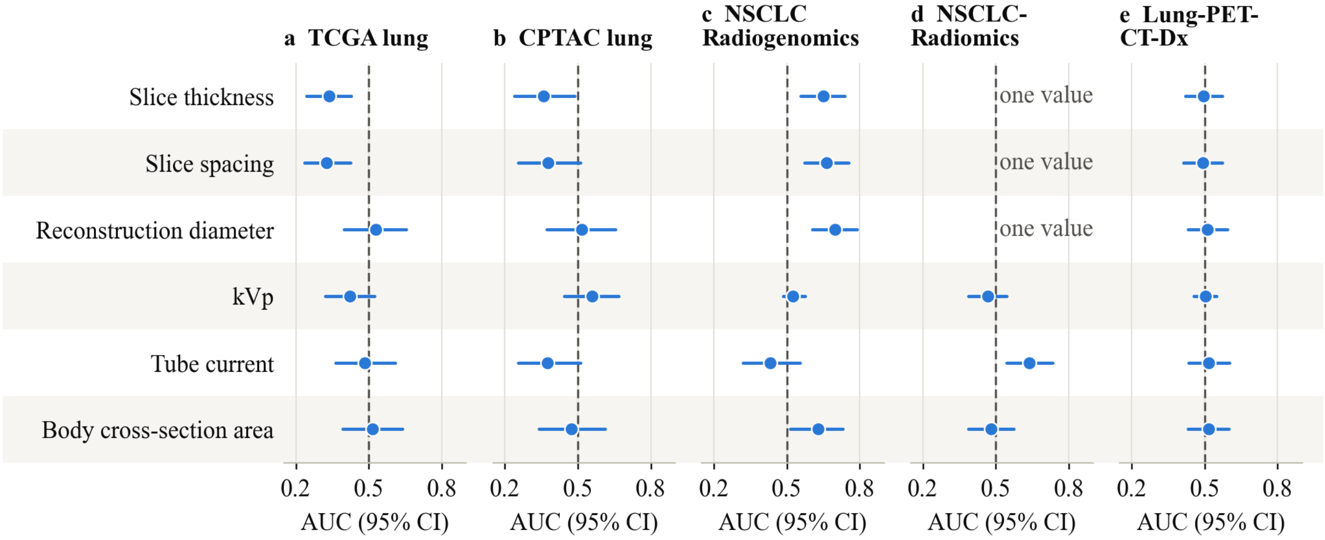


**Fig. S2** Acquisition fields by class in the five lung datasets: AUC (95% CI) for squamous cell carcinoma having the higher value; below 0.5 means a lower value in squamous cell carcinoma. Panels: TCGA lung (a), CPTAC lung (b), NSCLC Radiogenomics (c), NSCLC-Radiomics (d) and Lung-PET-CT-Dx (e). In NSCLC-Radiomics every scan had 3-mm slices and every recorded reconstruction diameter was 500 mm, so no AUC exists for these fields (marked "one value"). Dashed line, no difference

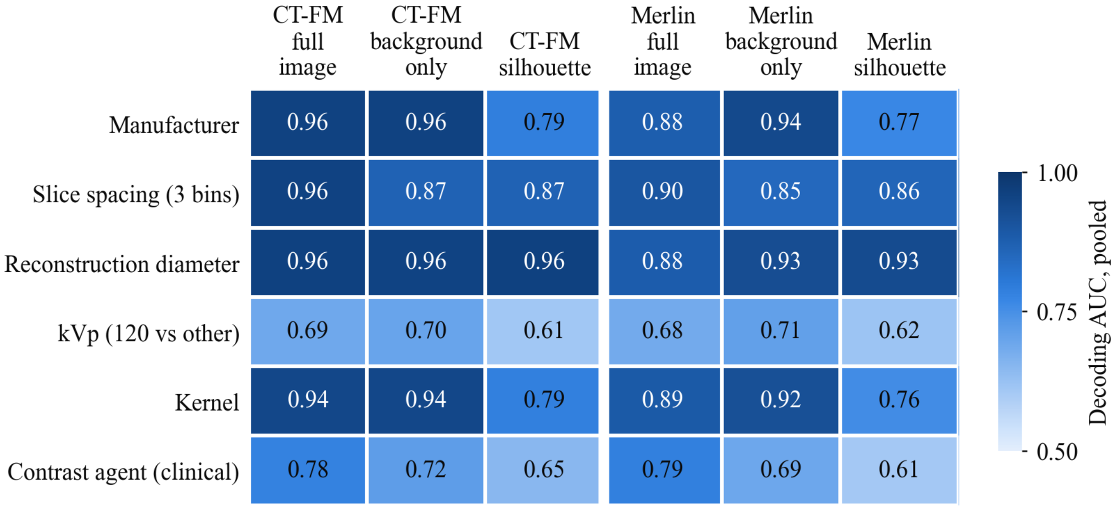

| | CT-FM full image | CT-FM background only | CT-FM silhouette | Merlin full image | Merlin background only | Merlin silhouette |
|---|---|---|---|---|---|---|
| Manufacturer | 0.96 | 0.96 | 0.79 | 0.88 | 0.94 | 0.77 |
| Slice spacing (3 bins) | 0.96 | 0.87 | 0.87 | 0.90 | 0.85 | 0.86 |
| Reconstruction diameter | 0.96 | 0.96 | 0.96 | 0.88 | 0.93 | 0.93 |
| kVp (120 vs other) | 0.69 | 0.70 | 0.61 | 0.68 | 0.71 | 0.62 |
| Kernel | 0.94 | 0.94 | 0.79 | 0.89 | 0.92 | 0.76 |
| Contrast agent (clinical) | 0.78 | 0.72 | 0.65 | 0.79 | 0.69 | 0.61 |



**Fig. S3** Acquisition decoded from the foundation-model embeddings without diagnostic labels (1249 scans, 13 collections, each used once): pooled AUC per acquisition target, encoder and input. Slice spacing in three bins (<2, 2–<4, ≥4 mm); reconstruction diameter split at the median; kVp, kilovoltage peak (120 vs other); kernel values with at least 20 scans; contrast agent is a clinical choice, reported separately. Scans with a known value: manufacturer 1100, kernel 1068, reconstruction diameter 1223, kVp 1248, slice spacing and contrast 1249. Shading is capped at 0.5

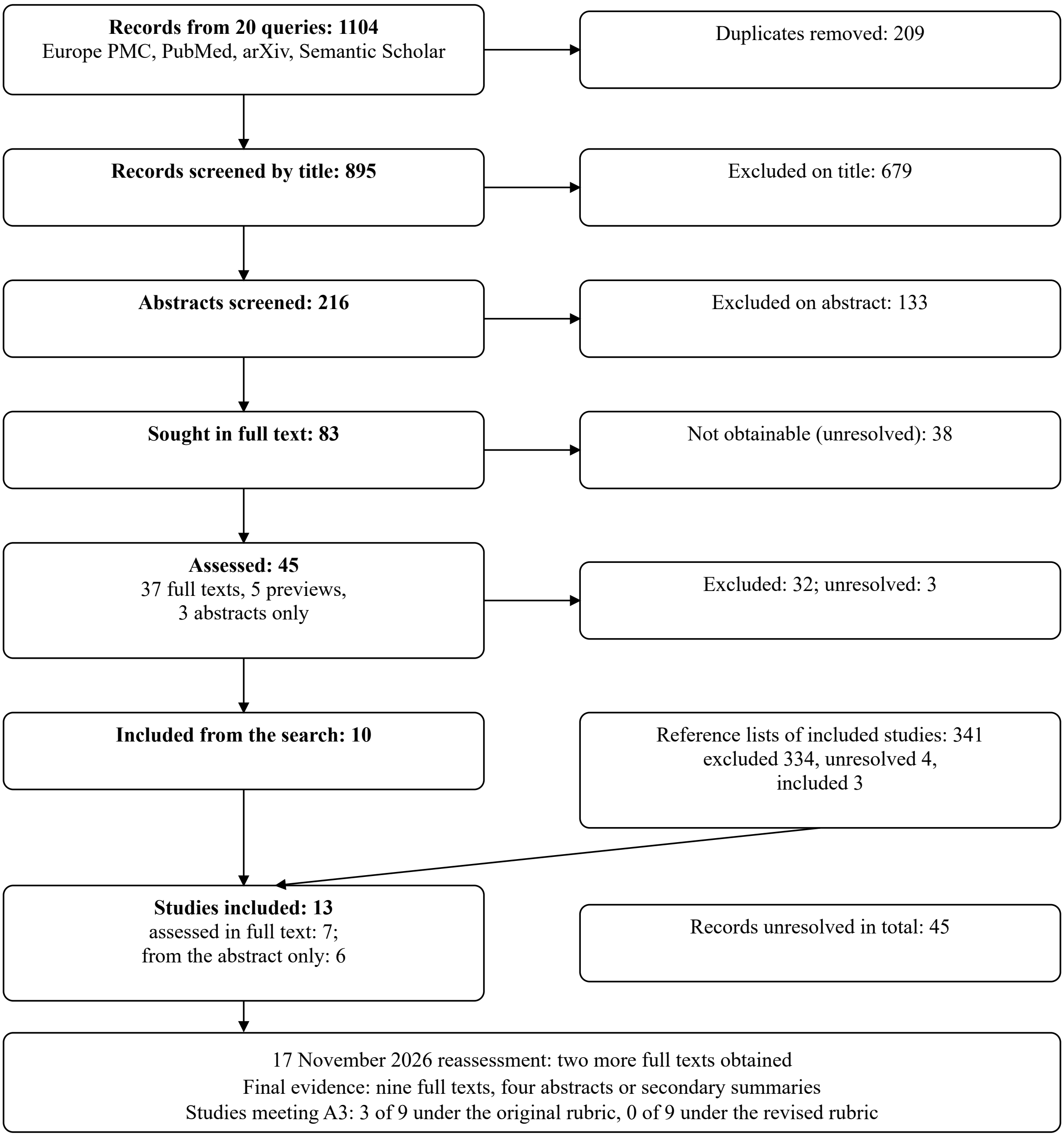


**Fig. S4** Flow of the records of the targeted literature check. Counts come from the saved screening records (literature/RQ5/screening.csv, reference_round.csv, records_raw.csv). The last box shows the subsequent reassessment of already-included studies.

### 12. Complete results for the main analyses

These supplementary tables and figures give the full results summarized in the article. Supplementary citation numbers refer to the references at the end of this resource.

**Table S15** Metadata-only audit of the 26 eligible tasks, ordered by AUC

| Task | Collection(s) | Modality | Patients (classes) | Metadata-only AUC (95% CI) | q | Flagged |
| --- | --- | --- | --- | --- | --- | --- |
| TCGA renal subtype (KIRC vs KIRP) | TCGA-KIRC, TCGA-KIRP | CT | 259 (TCGA-KIRC: 236; TCGA-KIRP: 23) | 0.846 (0.759–0.921) | 0.0065 | Yes |
| CPTAC-PDA: stage | CPTAC-PDA | CT | 68 (early (I-II): 47; late (III-IV): 21) | 0.840 (0.734–0.923) | 0.0065 | Yes |
| TCGA lung histology (LUAD vs LUSC) | TCGA-LUAD, TCGA-LUSC | CT | 104 (TCGA-LUAD: 67; TCGA-LUSC: 37) | 0.827 (0.745–0.901) | 0.0065 | Yes |
| LIDC-IDRI: primary vs metastatic | LIDC-IDRI | CT | 94 (metastatic: 51; primary lung cancer: 43) | 0.790 (0.695–0.875) | 0.0065 | Yes |
| LIDC-IDRI: benign vs malignant | LIDC-IDRI | CT | 130 (benign: 36; malignant: 94) | 0.688 (0.595–0.777) | 0.026 | No |
| TCGA-LIHC: grade | TCGA-LIHC | CT | 75 (high (G3-G4): 27; low (G1-G2): 48) | 0.688 (0.570–0.796) | 0.035 | No |
| TCGA-BLCA: stage | TCGA-BLCA | CT | 107 (early (I-II): 41; late (III-IV): 66) | 0.625 (0.520–0.728) | 0.150 | No |
| TCGA-KIRC: stage | TCGA-KIRC | CT | 236 (early (I-II): 141; late (III-IV): 95) | 0.615 (0.544–0.679) | 0.037 | No |
| NSCLC Radiogenomics: histology | NSCLC Radiogenomics | CT | 199 (adenocarcinoma: 166; squamous: 33) | 0.604 (0.517–0.688) | 0.203 | No |
| PROSTATEx: clinically significant | PROSTATEx | MRI | 204 (not significant: 134; significant: 70) | 0.589 (0.521–0.660) | 0.150 | No |
| NSCLC Radiogenomics: EGFR mutation | NSCLC Radiogenomics | CT | 166 (mutant: 41; wildtype: 125) | 0.554 (0.459–0.651) | 0.499 | No |
| TCGA-LIHC: stage | TCGA-LIHC | CT | 73 (early (I-II): 52; late (III-IV): 21) | 0.528 (0.377–0.680) | 0.692 | No |
| UPENN-GBM: MGMT methylation | UPENN-GBM | MRI | 262 (methylated: 111; unmethylated: 151) | 0.519 (0.456–0.582) | 0.729 | No |
| Duke-Breast-Cancer-MRI: PR status | Duke-Breast-Cancer-MRI | MRI | 922 (negative: 324; positive: 598) | 0.512 (0.476–0.547) | 0.666 | No |
| TCGA-KIRC: grade | TCGA-KIRC | CT | 236 (high (G3-G4): 138; low (G1-G2): 98) | 0.510 (0.446–0.576) | 0.580 | No |
| Duke-Breast-Cancer-MRI: molecular subtype | Duke-Breast-Cancer-MRI | MRI | 922 (ER/PR+ HER2+: 104; HER2-enriched: 59; luminal-like: 595; triple negative: 164) | 0.504 (0.474–0.535) | 0.526 | No |
| Duke-Breast-Cancer-MRI: ER status | Duke-Breast-Cancer-MRI | MRI | 922 (negative: 236; positive: 686) | 0.501 (0.464–0.540) | 0.711 | No |
| Duke-Breast-Cancer-MRI: HER2 status | Duke-Breast-Cancer-MRI | MRI | 922 (negative: 759; positive: 163) | 0.496 (0.452–0.542) | 0.666 | No |
| TCGA-UCEC: grade | TCGA-UCEC | CT | 64 (high (G3-G4): 36; low (G1-G2): 28) | 0.494 (0.361–0.619) | 0.846 | No |
| HCC-TACE-Seg: stage | HCC-TACE-Seg | CT | 105 (early (I-II): 57; late (III-IV): 48) | 0.479 (0.383–0.582) | 0.719 | No |
| CPTAC-CCRCC: grade | CPTAC-CCRCC | CT | 63 (high (G3-G4): 20; low (G1-G2): 43) | 0.431 (0.299–0.578) | 0.979 | No |
| NSCLC Radiogenomics: KRAS mutation | NSCLC Radiogenomics | CT | 165 (mutant: 36; wildtype: 129) | 0.426 (0.335–0.522) | 0.979 | No |
| CPTAC-CCRCC: stage | CPTAC-CCRCC | CT | 64 (early (I-II): 41; late (III-IV): 23) | 0.392 (0.264–0.521) | 0.979 | No |
| TCGA-BRCA: stage | TCGA-BRCA | MRI | 137 (early (I-II): 115; late (III-IV): 22) | 0.377 (0.263–0.514) | 0.979 | No |
| CPTAC-UCEC: grade | CPTAC-UCEC | CT | 69 (high (G3-G4): 20; low (G1-G2): 49) | 0.370 (0.251–0.495) | 0.979 | No |
| CPTAC-PDA: grade | CPTAC-PDA | CT | 71 (high (G3-G4): 20; low (G1-G2): 51) | 0.369 (0.248–0.501) | 0.979 | No |

q, permutation P value corrected with the Benjamini–Hochberg procedure across the 26 tasks; the four flagged tasks had the smallest attainable raw P (0.001 with 999 permutations), which gives $q = 0.0065$ in this family; AUCs below 0.5 (for example CPTAC-UCEC grade) were read as no signal, as planned. AUC, area under the receiver operating characteristic curve; CI, confidence interval; EGFR, epidermal growth factor receptor; ER, oestrogen receptor; HER2, human epidermal growth factor receptor 2; MGMT, $O^6$-methylguanine-DNA methyltransferase; PR, progesterone receptor

**Table S16** Image probes of the four flagged tasks: AUC (95% CI)

| Task | Encoder | Patients | Metadata only | Full image | q | Background only | q | Silhouette (post hoc) | Body size only |
| --- | --- | --- | --- | --- | --- | --- | --- | --- | --- |
| TCGA renal subtype (KIRC vs KIRP) | CT-FM | 259 | 0.846 | 0.603 (0.488–0.722) | 0.42 | 0.617 (0.513–0.722) | 0.32 | 0.654 (0.550–0.754) | 0.435 (0.362–0.502) |
| TCGA renal subtype (KIRC vs KIRP) | Merlin | 259 | 0.846 | 0.518 (0.409–0.640) | 0.54 | 0.624 (0.506–0.741) | 0.055 | 0.609 (0.484–0.725) | 0.435 (0.362–0.502) |
| CPTAC-PDA: stage | CT-FM | 68 | 0.840 | 0.555 (0.417–0.681) | 0.42 | 0.563 (0.431–0.679) | 0.096 | 0.572 (0.442–0.701) | 0.401 (0.315–0.493) |

| Task | Encoder | Patients | Metadata only | Full image | q | Background only | q | Silhouette (post hoc) | Body size only |
|---|---|---|---|---|---|---|---|---|---|
| CPTAC-PDA: stage | Merlin | 68 | 0.840 | 0.440 (0.310–0.566) | 0.93 | 0.509 (0.368–0.647) | 0.30 | 0.313 (0.212–0.423)[b] | 0.401 (0.315–0.493) |
| TCGA lung histology (LUAD vs LUSC) | CT-FM | 104 | 0.827 | 0.595 (0.497–0.689) | 0.19 | 0.696 (0.5995–0.786) | 0.024 | 0.588 (0.495–0.686) | 0.417 (0.343–0.492) |
| TCGA lung histology (LUAD vs LUSC) | Merlin | 104 | 0.827 | 0.763 (0.667–0.852)[a] | 0.004 | 0.821 (0.738–0.893)[a] | 0.004 | 0.571 (0.464–0.674) | 0.417 (0.343–0.492) |
| LIDC-IDRI: primary vs metastatic | CT-FM | 94 | 0.790 | 0.753 (0.659–0.838)[a] | 0.004 | 0.719 (0.620–0.811)[a] | 0.008 | 0.672 (0.572–0.768) | 0.485 (0.370–0.594) |
| LIDC-IDRI: primary vs metastatic | Merlin | 94 | 0.790 | 0.700 (0.5997–0.793) | 0.010 | 0.726 (0.629–0.817)[a] | 0.004 | 0.689 (0.581–0.781) | 0.485 (0.370–0.594) |

[a] Flagged probe (lower CI bound $\geq 0.60$ and $q < 0.05$). q, Benjamini–Hochberg-corrected Monte Carlo permutation P over the four tasks per encoder and input. Lower bounds are given to four decimals where the flag decision depends on them. Metadata only, the metadata model on the same patients; silhouette, the body mask at one uniform intensity (post hoc). [b] Below the 2.5th percentile of a label-permutation null of the same analysis (lower-tail $P = 0.016$; 2000 permutations, with the stratified folds drawn again for each; post hoc); one of many post hoc comparisons and not interpreted

**Table S17** Comparison of the metadata screen with background-only image probes across the 19 CT tasks

| Encoder | Input | Analysis | Tasks | Spearman $\rho$ | One-sided P | Reading |
|---|---|---|---|---|---|---|
| CT-FM | background only | main | 19 | 0.51 | 0.014 | $P < 0.05$ |
| CT-FM | full image | descriptive | 19 | 0.53 | 0.010 | — |
| CT-FM | silhouette | control | 19 | 0.48 | 0.019 | — |
| Merlin | background only | secondary | 19 | 0.32 | 0.089 | $P \geq 0.05$ |
| Merlin | full image | descriptive | 19 | 0.39 | 0.050 | — |
| Merlin | silhouette | control | 19 | 0.23 | 0.173 | — |
| CT-FM | background only | post hoc: without the flagged tasks | 15 | 0.19 | 0.254 | depends on the flagged tasks |
| CT-FM | background only | post hoc: patient-disjoint task groups | 11 | 0.51 | 0.057 | not shown over patient-disjoint groups |
| Merlin | background only | post hoc: without the flagged tasks | 15 | −0.05 | 0.573 | depends on the flagged tasks |
| Merlin | background only | post hoc: patient-disjoint task groups | 11 | 0.22 | 0.261 | not shown over patient-disjoint groups |

P values are from 99 999 permutations of the tasks; near 0.05 their Monte Carlo standard error is about 0.0007. The main reading follows the rule fixed before the 15 unflagged tasks were analysed; the image results of the four flagged tasks were already known. Flag concordance for the CT-FM background-only probe: one task flagged by both, three by the metadata only, none by the image test only, 15 by neither

**Table S18** External transfer of models trained on flagged TCGA benchmarks: AUC (95% CI)

| Source → target | Encoder | Input | Source internal AUC | External AUC | Gap (source − external) | Target internal AUC | Reading |
|---|---|---|---|---|---|---|---|
| TCGA lung → NSCLC Radiogenomics | CT-FM | full image | 0.595 (0.497–0.689) | 0.366 (0.268–0.465) | 0.229 (0.092–0.358) | 0.608 (0.514–0.695) | reversed |
| TCGA lung → NSCLC Radiogenomics | CT-FM | background only | 0.696 (0.5995–0.786) | 0.493 (0.392–0.595) | 0.202 (0.064–0.343) | 0.620 (0.535–0.704) | does not transfer |
| TCGA lung → NSCLC Radiogenomics | Merlin | full image | 0.763 (0.667–0.852) | 0.480 (0.361–0.597) | 0.283 (0.131–0.439) | 0.635 (0.538–0.720) | does not transfer |
| TCGA lung → NSCLC Radiogenomics | Merlin | background only | 0.821 (0.738–0.893) | 0.439 (0.338–0.547) | 0.383 (0.248–0.500) | 0.570 (0.480–0.666) | does not transfer |
| TCGA lung → CPTAC lung | CT-FM | full image | 0.595 (0.497–0.689) | 0.507 (0.369–0.641) | 0.088 (−0.077 to 0.247) | 0.455 (0.339–0.578) | does not transfer |
| TCGA lung → CPTAC lung | CT-FM | background only | 0.696 (0.5995–0.786) | 0.677 (0.553–0.796) | 0.019 (−0.140 to 0.172) | 0.448 (0.336–0.567) | CI above 0.5 only |
| TCGA lung → CPTAC lung | Merlin | full image | 0.763 (0.667–0.852) | 0.695 (0.570–0.809) | 0.068 (−0.081 to 0.216) | 0.730 (0.615–0.830) | transfers |
| TCGA lung → CPTAC lung | Merlin | background only | 0.821 (0.738–0.893) | 0.739 (0.610–0.855) | 0.082 (−0.058 to 0.221) | 0.604 (0.482–0.717) | transfers |
| TCGA lung → NSCLC-Radiomics | CT-FM | full image | 0.595 (0.497–0.689) | 0.542 (0.453–0.636) | 0.052 (−0.086 to 0.186) | 0.420 (0.338–0.507) | does not transfer |
| TCGA lung → NSCLC-Radiomics | CT-FM | background only | 0.696 (0.5995–0.786) | 0.539 (0.441–0.636) | 0.157 (0.027–0.286) | 0.451 (0.370–0.537) | does not transfer |
| TCGA lung → NSCLC-Radiomics | Merlin | full image | 0.763 (0.667–0.852) | 0.469 (0.379–0.562) | 0.294 (0.163–0.421) | 0.498 (0.411–0.581) | does not transfer |
| TCGA lung → NSCLC-Radiomics | Merlin | background only | 0.821 (0.738–0.893) | 0.498 (0.398–0.597) | 0.324 (0.188–0.451) | 0.543 (0.464–0.630) | does not transfer |

| Source → target | Encoder | Input | Source internal AUC | External AUC | Gap (source − external) | Target internal AUC | Reading |
| --- | --- | --- | --- | --- | --- | --- | --- |
| TCGA lung → Lung-PET-CT-Dx | CT-FM | full image | 0.595 (0.497–0.689) | 0.553 (0.469–0.634) | 0.042 (−0.084 to 0.168) | 0.597 (0.534–0.660) | does not transfer |
| TCGA lung → Lung-PET-CT-Dx | CT-FM | background only | 0.696 (0.5995–0.786) | 0.558 (0.470–0.639) | 0.138 (0.010–0.258) | 0.537 (0.463–0.607) | does not transfer |
| TCGA lung → Lung-PET-CT-Dx | Merlin | full image | 0.763 (0.667–0.852) | 0.555 (0.471–0.635) | 0.208 (0.083–0.332) | 0.642 (0.567–0.712) | does not transfer |
| TCGA lung → Lung-PET-CT-Dx | Merlin | background only | 0.821 (0.738–0.893) | 0.457 (0.381–0.533) | 0.364 (0.253–0.472) | 0.525 (0.453–0.595) | does not transfer |
| TCGA kidney → C4KC-KiTS | CT-FM | full image | 0.603 (0.488–0.722) | 0.545 (0.394–0.692) | 0.058 (−0.132 to 0.241) | 0.523 (0.407–0.640) | does not transfer |
| TCGA kidney → C4KC-KiTS | CT-FM | background only | 0.617 (0.513–0.722) | 0.492 (0.357–0.622) | 0.125 (−0.036 to 0.291) | 0.482 (0.356–0.620) | does not transfer |
| TCGA kidney → C4KC-KiTS | Merlin | full image | 0.518 (0.409–0.640) | 0.604 (0.469–0.737) | −0.086 (−0.266 to 0.095) | 0.554 (0.438–0.674) | does not transfer |
| TCGA kidney → C4KC-KiTS | Merlin | background only | 0.624 (0.506–0.741) | 0.464 (0.340–0.593) | 0.160 (−0.018 to 0.334) | 0.429 (0.295–0.568) | does not transfer |

Transfers, the external CI lies above 0.5 and the Holm-corrected target-label permutation P across the 20 comparisons is below 0.05 (post hoc; Online Resource 4, Table S7); CI above 0.5 only, the first condition alone, which was the rule of the plans; does not transfer, the CI includes 0.5, so that transfer was not shown; reversed, the CI lies wholly below 0.5. The prespecified metadata-model and reverse-direction transfers are in Online Resource 4, Table S10. NSCLC Radiogenomics (two contributing institutions), NSCLC-Radiomics and Lung-PET-CT-Dx are independent cohorts with both classes in one collection; the last two were added under a second plan with a reading rule fixed in advance. The post hoc decomposition of the CPTAC transfer is shown in Fig. S9f and Online Resource 4, Table S9

**Table S19** Published studies on the flagged tasks and on the LIDC-IDRI patient-level diagnosis data

| Study | Task | Data | Best reported result | Acquisition | External test |
| --- | --- | --- | --- | --- | --- |
| Kocak et al. 2018 [S23] | KIRC vs KIRP | Own (68) + TCGA (26, external) | Matthews correlation coefficient; three-class performance described as poor | not ascertainable (abstract) | TCGA kidney collections |
| Uhm et al. 2021 [S24] | KIRC vs KIRP | Own hospital (training) + TCIA (184, external) | AUC 0.889 internal (five subtypes); 0.855 on TCIA | A1 (literal: A3) | TCGA kidney collections |
| Häntze et al. 2026 [S25] | KIRC vs KIRP | In-house + KiTS23 (training); TCGA-KIRC, -KIRP, -KICH (234 lesions, external) | Macro AUC 0.88 (0.85–0.91); papillary renal cell carcinoma AUC 0.90 | A1 (literal: A3) | TCGA kidney collections |
| Luo et al. 2026 [S26] | KIRC vs KIRP | Institution 1 (training); Institutions 2–4 and TCIA (TCGA-KIRC, -KICH, -KIRP, C4KC-KiTS) (external) | Macro AUC 0.850 internal, 0.811 Institutions 2–4, 0.813 TCIA (four classes) | A1 (literal: A3) | Institutions 2–4; TCGA kidney collections |
| Wang et al. 2025 [S27] | LUAD vs LUSC | TCGA-LUAD and TCGA-LUSC (CT with pathology) | AUC 0.955 | not ascertainable (abstract) | None |
| Tomassini et al. 2023 [S28] | LUAD vs LUSC | NSCLC-Radiomics, NSCLC Radiogenomics, NSCLC-Radiomics-Genomics, TCGA-LUAD | Best test AUC 0.97 | A1 | Held-out collection from a training institution |
| Kang et al. 2017 [S29] | LIDC-IDRI diagnosis | LIDC-IDRI (benign, primary, metastatic) | 10-fold cross-validation error 7.70% (three classes) | A0 | None |
| Wang et al. 2022 [S30] | LIDC-IDRI diagnosis | LIDC-IDRI (117 patients with confirmed diagnosis) | AUC 0.877 (radiologists' ratings 0.762) | A0 | None |
| Esha et al. 2024 [S31] | LIDC-IDRI diagnosis | LIDC-IDRI (benign, primary, metastatic) | Accuracy 97.10% (three classes) | A0 | None |
| Vandaele et al. 2023 [S32] | LIDC-IDRI diagnosis | Own + LIDC-IDRI (54 nodules with confirmed diagnosis) | AUC 0.677 (contrast) and 0.780 (no contrast) | A2 | None |
| Kumar et al. 2017 [S33] | LIDC-IDRI diagnosis | LIDC-IDRI (97 patients, pathologically proven) | Accuracy 77.52% | A0 | None |
| Shen et al. 2016 [S34] | LIDC-IDRI diagnosis | LIDC-IDRI (115 cases with definite diagnosis) | AUC 0.66 | not ascertainable (abstract) | None |
| Wang et al. 2018 [S35] | LIDC-IDRI diagnosis | LIDC-IDRI (pathologic diagnosis) | AUC 0.753 | not ascertainable (secondary summary) | None |

Acquisition level (full texts only), with A3 as clarified after the first ratings (post hoc): A0, not mentioned; A1, acquisition parameters described; A2, acquisition compared between classes, or results reported separately by an acquisition factor (Vandaele et al.: by contrast use); A3, a design controlling the class–site or class–scanner association in the data used: matching, stratification or testing within site or scanner, harmonization by scanner, or adjustment for acquisition covariates (no study). Literal, under the protocol's original wording, which listed site-held-out testing under A3: the three kidney studies tested on other institutions' data rate A3; their external data included the TCGA kidney collections, whose subtype is tied to the contributing institution. Full-text reassessment on 17 November 2026 added Tomassini et al. (A1) and Kumar et al. (A0). Of the nine full texts, three met the original A3 criterion and none met the revised A3 criterion. Acquisition levels remain unascertainable for four records assessed from abstracts or a secondary summary. LIDC-IDRI diagnosis: Kang et al. and Esha et al. include the three-class task (benign, primary, metastatic); the other five predict benign versus malignant, which the protocol included. AUC, area under the receiver operating characteristic curve; KiTS23, 2023 Kidney Tumor Segmentation Challenge

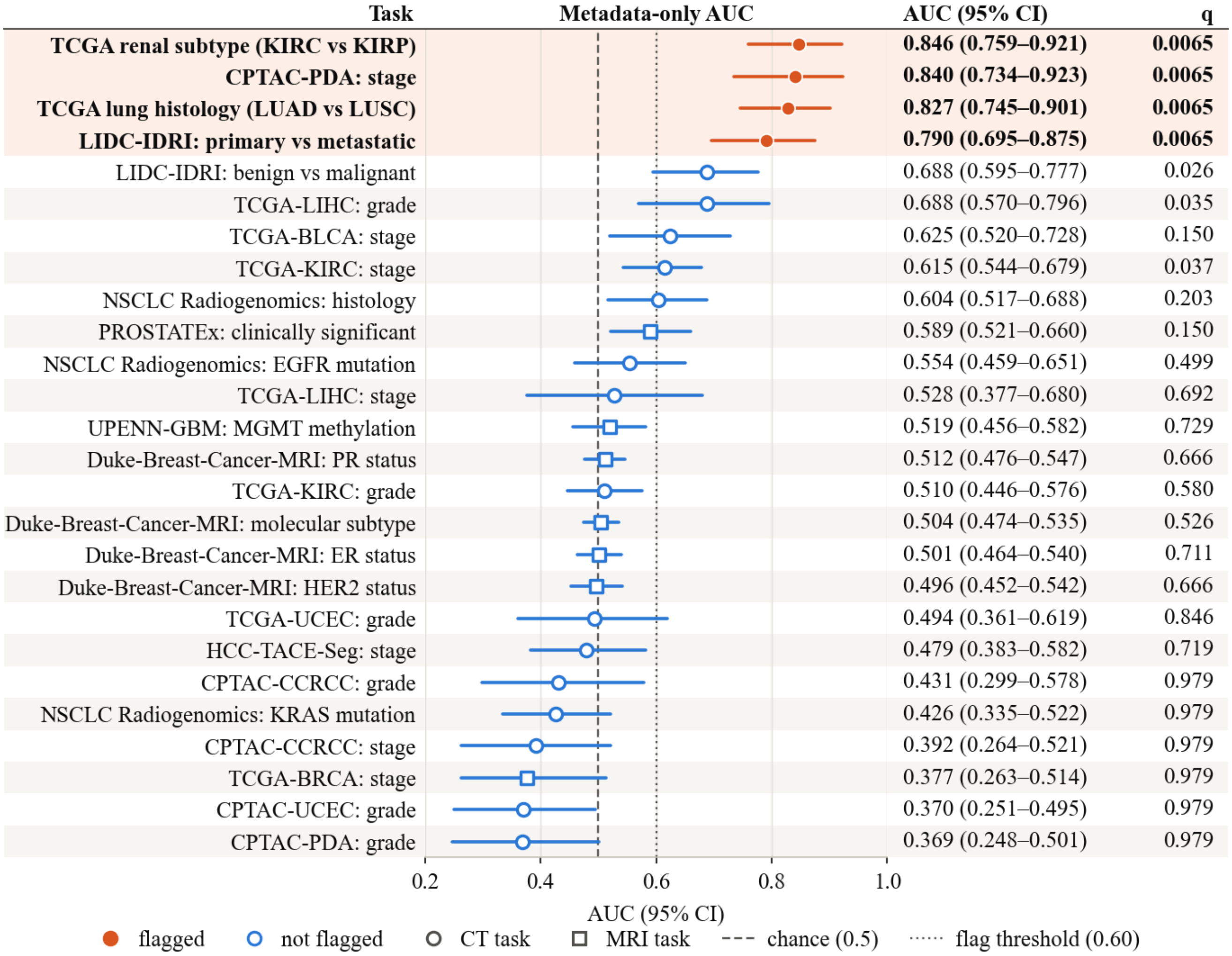



**Fig. S5** Metadata screen of the 26 tasks. Metadata-only area under the receiver operating characteristic curve (AUC) with 95% confidence interval (CI); the AUC and q of each task are listed on the right. Filled markers, flagged (lower CI bound $\geq$ 0.60 and $q < 0.05$); open markers, not flagged; circles, CT tasks; squares, magnetic resonance imaging (MRI) tasks. Flagged tasks are in bold on shaded rows. Dashed line, chance (0.5); dotted line, 0.60. q, Benjamini–Hochberg-adjusted permutation P value

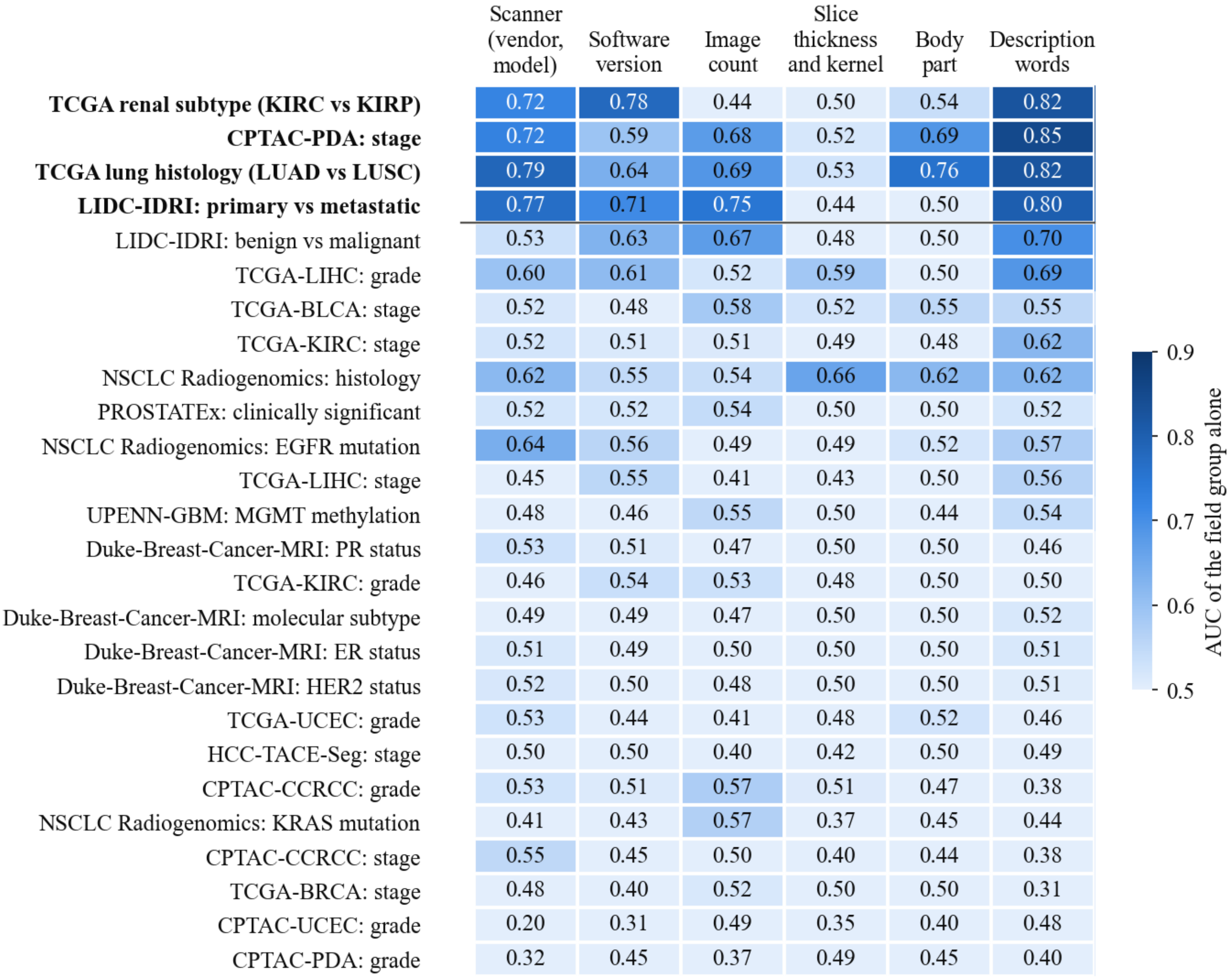


**Fig. S6** Metadata field groups behind the signal. Cross-validated AUC of each field group used alone (columns: scanner vendor and model, software version, image count, slice thickness and kernel, body part, description words) for each task (rows, in the order of Fig. S5; flagged tasks in bold). The shading runs from 0.5 to 0.9, and values outside this range take the end shades; every cell gives its AUC, including values below 0.5

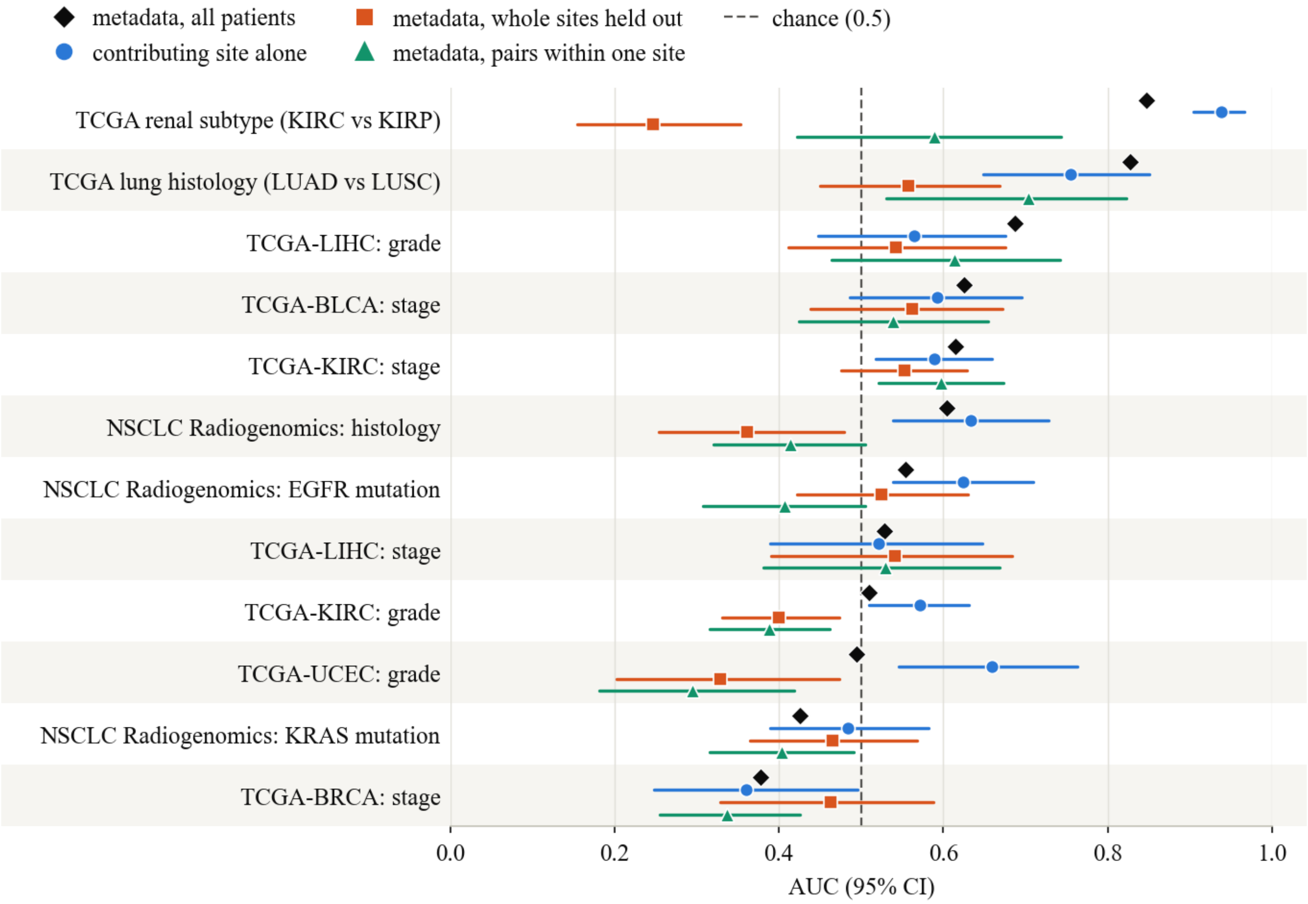


**Fig. S7** Contributing site and the metadata signal in the 12 tasks with a site proxy (tissue-source institution or contributing institution). AUC with 95% CI of the metadata model on all patients (diamonds; CIs in Table S15), of the site alone (circles), of the metadata model with whole sites held out (squares) and within site, counting only pairs of patients from the same site (triangles). AUCs below 0.5 are shown as computed. Dashed line, chance

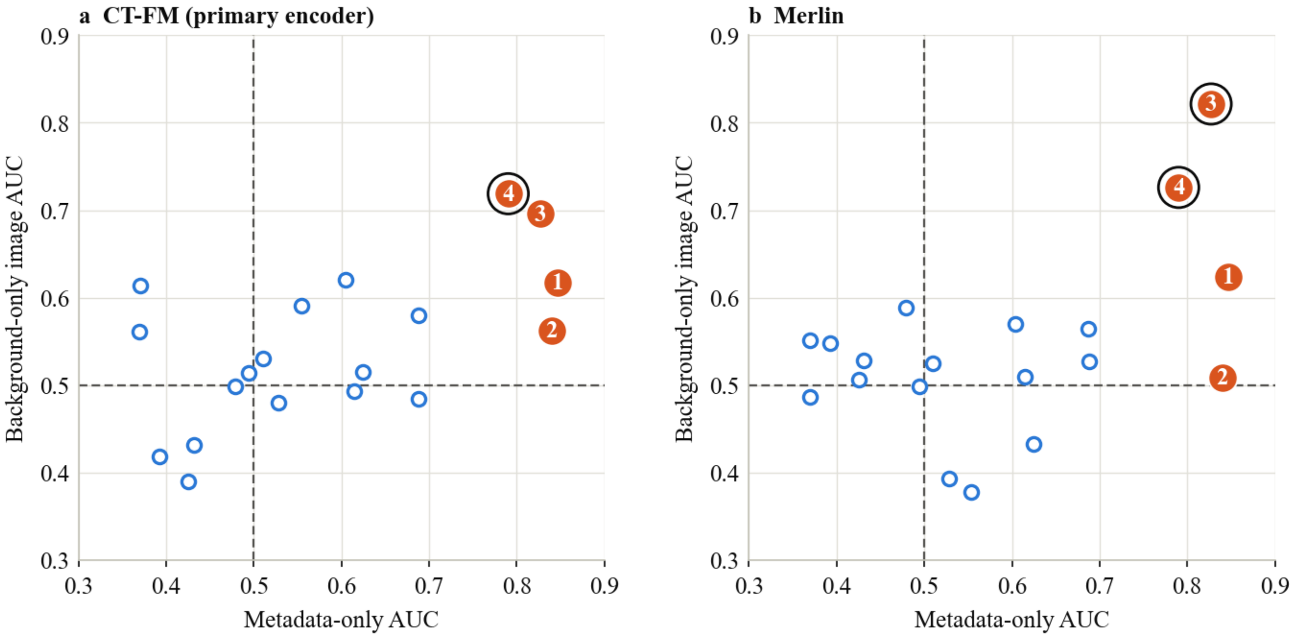


| Spearman correlation | $\rho$ | P |
| --- | --- | --- |
| All 19 tasks | 0.51 | 0.014 |
| 15 unflagged tasks (post hoc) | 0.19 | 0.254 |
| 11 patient-disjoint groups (post hoc) | 0.51 | 0.057 |

| Spearman correlation | $\rho$ | P |
| --- | --- | --- |
| All 19 tasks | 0.32 | 0.089 |
| 15 unflagged tasks (post hoc) | −0.05 | 0.573 |
| 11 patient-disjoint groups (post hoc) | 0.22 | 0.261 |

Flagged tasks: 1 KIRC vs KIRP; 2 CPTAC-PDA stage; 3 LUAD vs LUSC; 4 LIDC-IDRI primary vs metastatic

flagged by the metadata screen (numbered)
not flagged
ring: background-only probe flagged

**Fig. S8** Agreement between the metadata screen and the background-only image probes in the 19 CT tasks. Metadata-only AUC against background-only image AUC with CT-FM (a; main encoder) and Merlin (b). Filled markers, the four tasks flagged by the screen (numbered as in the key); open markers, not flagged; rings, background-only probe flagged; dashed lines, chance. The tables under the plots give Spearman $\rho$ and the one-sided permutation P for all 19 tasks and, post hoc, for the 15 unflagged tasks and the 11 groups of tasks that share no patients

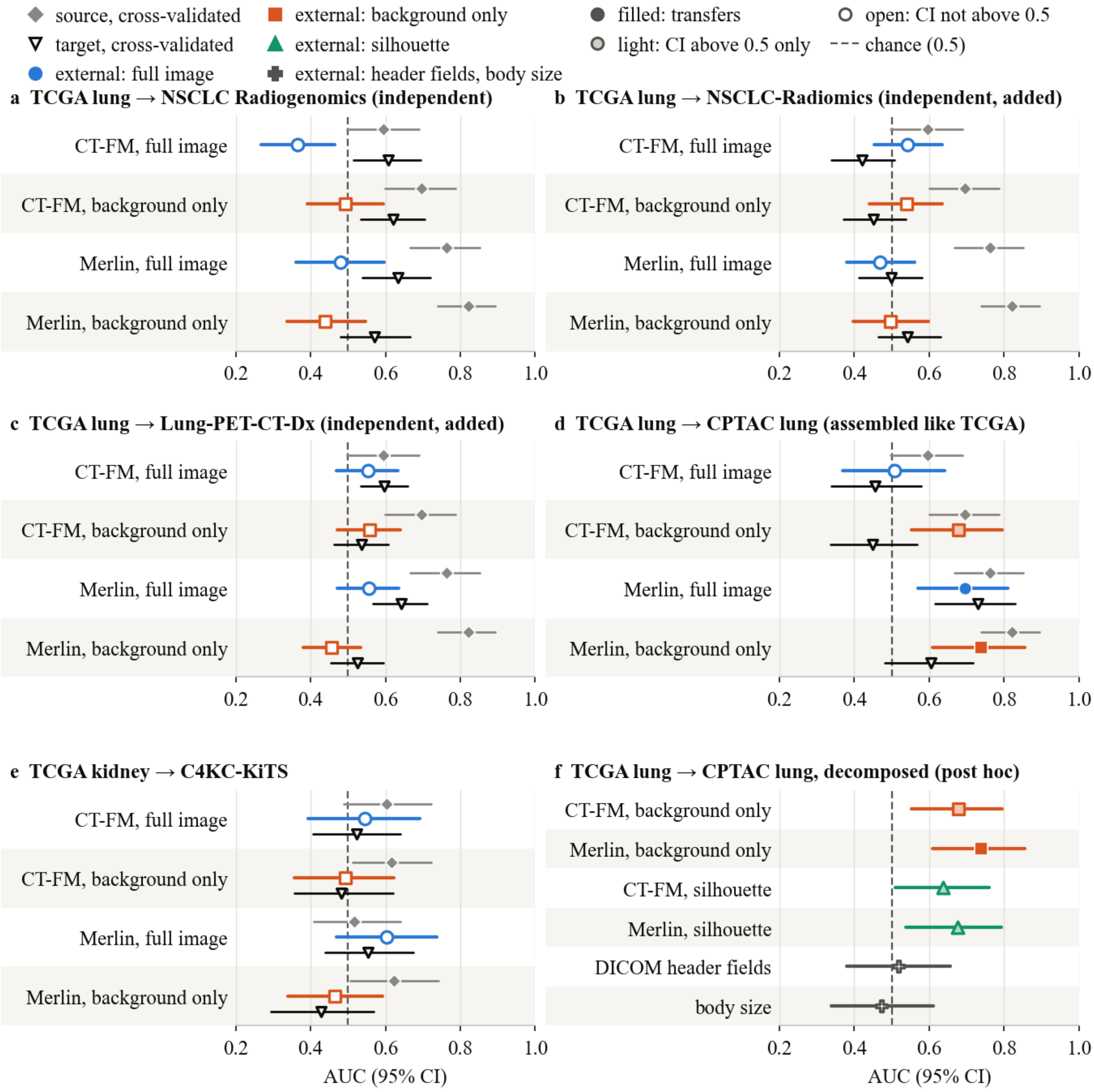



**Fig. S9** External transfer of models trained on TCGA: the source's and the target's cross-validated AUC and the external AUC on the target, with 95% CIs (markers as in the key). A transfer requires an external CI above 0.5 and a Holm-corrected $P < 0.05$. (a–c) TCGA lung to the three independent lung cohorts, each with both classes in one collection: NSCLC Radiogenomics (a) and, added under a second plan, NSCLC-Radiomics (b) and Lung-PET-CT-Dx (c). (d) TCGA lung to CPTAC lung, whose two classes come from separate collections, as in TCGA. (e) TCGA kidney to C4KC-KiTS. (f) Post hoc decomposition of the CPTAC transfer; only the background-only probes entered the corrected test

**Table S21** Values cited in the article and their result files

| Quantity | Value | Result file in the study repository |
| --- | --- | --- |
| Permutation-null AUC of the metadata screen, 95th percentile across the 26 tasks | 0.53–0.66 | results/03_audit/audit_primary.csv |
| Exploratory gradient-boosting variant of the screen, LIDC-IDRI benign vs malignant (not used for flags) | 0.721 (lower bound 0.641) | results/03_audit/audit_primary.csv |
| Exploratory care-pathway-field variant of the screen, LIDC-IDRI primary vs metastatic (not used for flags) | 0.722 (lower bound 0.620) | results/03_audit/audit_primary.csv |
| Renal subtype: tissue-source institution alone | 0.938 (0.904–0.966) | results/03_audit/audit_sites.csv |

| Quantity | Value | Result file in the study repository |
| --- | --- | --- |
| Renal subtype: metadata model with whole institutions held out | 0.247 (0.155–0.353) | results/03_audit/audit_sites.csv |
| TCGA lung: metadata model within site | 0.703 (0.530–0.822) | results/03_audit/audit_sites.csv |
| TCGA lung: metadata model within site, permutation $P$ and $q$ (17 within-group tests) | 0.039 / 0.189 | results/04_posthoc/posthoc_within_group_test.csv |
| NSCLC Radiogenomics histology: contributing institution alone | 0.633 (0.538–0.728) | results/03_audit/audit_sites.csv |
| TCGA lung: Merlin background-only probe with whole hospitals held out | 0.690 (0.570–0.799) | results/06_image_posthoc/real/acquisition_controlled.csv |
| LIDC-IDRI primary vs metastatic: median slice spacing, metastatic / primary (mm) | 2.50 / 1.25 | results/12_review_checks/r5_flagged_scan_profile.csv |
| LIDC-IDRI primary vs metastatic: contrast given, metastatic / primary | 86% / 49% | results/12_review_checks/r5_flagged_scan_profile.csv |
| CPTAC pancreatic stage: patients with Polish-language series descriptions, late / early stage | 15 of 21 / 10 of 47 | results/04_posthoc/posthoc_language_counts.csv |
| Manufacturer decoded within collection from background-only embeddings, CT-FM / Merlin | 0.965 / 0.937 | results/07_screen_validation/decoding/acquisition_decoding.csv |
| Acquisition decoding with shuffled targets, range over all targets, encoders and inputs | 0.44–0.55 | results/07_screen_validation/decoding/acquisition_decoding.csv |
| LIDC-IDRI primary vs metastatic: background-only flag under 20 further seeds, CT-FM / Merlin | 6 / 17 of 20 | results/12_review_checks/r3_summary.csv |
| LIDC-IDRI primary vs metastatic: slab-averaging shift of the CT-FM full-image probe minus matched smoothing (95% CI) | 0.071 (0.033–0.112) | results/05_image_check/real/image_swap.csv |
| Step 3 on CPTAC lung, one-sided target-label permutation $P$, raw and Holm-adjusted across the 20 tests: Merlin background / Merlin full image / CT-FM background | 0.0002 / 0.0019 / 0.0044; 0.003 / 0.036 / 0.079 (CT-FM background, Holm across the 12 tests of the first plan: 0.044); every other raw $P \geq 0.063$ | results/12_review_checks/r7_external_strict.csv |
| Main series with a chest-only series description, renal subtype / pancreatic stage | 13 of 259 / 5 of 68 | results/01_inventory/main_series.csv (series descriptions) |
| Step 3, Merlin background-only probe on CPTAC lung refitted on 1,000 bootstrap samples of TCGA (R30): refit median (2.5th–97.5th percentile); joint interval | 0.696 (0.607–0.747); 0.545–0.822 | results/17_refit_transfer/r30_refit_transfer.csv |

Values read directly from the saved result files; AUC with 95% CI unless stated.

### 13. Supplementary references and dataset citations


S1. Akin O, et al.: The Cancer Genome Atlas Kidney Renal Clear Cell Carcinoma Collection (TCGA-KIRC) (Version 3) [Data set]. The Cancer Imaging Archive, 2016. https://doi.org/10.7937/K9/TCIA.2016.V6PBVTDR

S2. Linehan M, et al.: The Cancer Genome Atlas Cervical Kidney Renal Papillary Cell Carcinoma Collection (TCGA-KIRP) (Version 4) [Data set]. The Cancer Imaging Archive, 2016. https://doi.org/10.7937/K9/TCIA.2016.ACWOGBEF

S3. National Cancer Institute Clinical Proteomic Tumor Analysis Consortium (CPTAC): The Clinical Proteomic Tumor Analysis Consortium Pancreatic Ductal Adenocarcinoma Collection (CPTAC-PDA) (Version 15) [Data set]. The Cancer Imaging Archive, 2018. https://doi.org/10.7937/K9/TCIA.2018.SC20FO18

S4. Albertina B, et al.: The Cancer Genome Atlas Lung Adenocarcinoma Collection (TCGA-LUAD) (Version 4) [Data set]. The Cancer Imaging Archive, 2016. https://doi.org/10.7937/K9/TCIA.2016.JGNIHEP5

S5. Kirk S, et al.: The Cancer Genome Atlas Lung Squamous Cell Carcinoma Collection (TCGA-LUSC) (Version 4) [Data set]. The Cancer Imaging Archive, 2016. https://doi.org/10.7937/K9/TCIA.2016.TYGKKFMQ

S6. Armato SG 3rd, et al.: Data From LIDC-IDRI (Version 4) [Data set]. The Cancer Imaging Archive, 2015. https://doi.org/10.7937/K9/TCIA.2015.LO9QL9SX

S7. Erickson BJ, et al.: The Cancer Genome Atlas Liver Hepatocellular Carcinoma Collection (TCGA-LIHC) (Version 5) [Data set]. The Cancer Imaging Archive, 2016. https://doi.org/10.7937/K9/TCIA.2016.IMMQW8UQ

S8. Kirk S, et al.: The Cancer Genome Atlas Urothelial Bladder Carcinoma Collection (TCGA-BLCA) (Version 8) [Data set]. The Cancer Imaging Archive, 2016. https://doi.org/10.7937/K9/TCIA.2016.8LNG8XDR

S9. Bakr S, et al.: Data for NSCLC Radiogenomics (Version 4) [Data set]. The Cancer Imaging Archive, 2017. https://doi.org/10.7937/K9/TCIA.2017.7hs46erv

S10. Litjens G, Debats O, Barentsz J, Karssemeijer N, Huisman H: SPIE-AAPM PROSTATEx Challenge Data (Version 2) [Data set]. The Cancer Imaging Archive, 2017. https://doi.org/10.7937/K9TCIA.2017.MURS5CL

S11. Bakas S, et al.: Multi-parametric magnetic resonance imaging (mpMRI) scans for de novo Glioblastoma (GBM) patients from the University of Pennsylvania Health System (UPENN-GBM) (Version 2) [Data set]. The Cancer Imaging Archive, 2021. https://doi.org/10.7937/TCIA.709X-DN49

S12. Saha A, et al.: Dynamic contrast-enhanced magnetic resonance images of breast cancer patients with tumor locations (Version 3) [Data set]. The Cancer Imaging Archive, 2021. https://doi.org/10.7937/TCIA.e3sv-re93

S13. Erickson BJ, Mutch D, Lippmann L, Jarosz R: The Cancer Genome Atlas Uterine Corpus Endometrial Carcinoma Collection (TCGA-UCEC) (Version 4) [Data set]. The Cancer Imaging Archive, 2016. https://doi.org/10.7937/K9/TCIA.2016.GKJ0ZWAC

S14. Moawad AW, et al.: Multimodality annotated HCC cases with and without advanced imaging segmentation (Version 1) [Data set]. The Cancer Imaging Archive, 2021. https://doi.org/10.7937/TCIA.5FNA-0924

S15. National Cancer Institute Clinical Proteomic Tumor Analysis Consortium (CPTAC): The Clinical Proteomic Tumor Analysis Consortium Clear Cell Renal Cell Carcinoma Collection (CPTAC-CCRCC) (Version 14) [Data set]. The Cancer Imaging Archive, 2018. https://doi.org/10.7937/k9/tcia.2018.oblamn27

S16. Lingle W, et al.: The Cancer Genome Atlas Breast Invasive Carcinoma Collection (TCGA-BRCA) (Version 3) [Data set]. The Cancer Imaging Archive, 2016. https://doi.org/10.7937/K9/TCIA.2016.AB2NAZRP

S17. National Cancer Institute Clinical Proteomic Tumor Analysis Consortium (CPTAC): The Clinical Proteomic Tumor Analysis Consortium Uterine Corpus Endometrial Carcinoma Collection (CPTAC-UCEC) (Version 13) [Data set]. The Cancer Imaging Archive, 2019. https://doi.org/10.7937/K9/TCIA.2018.3R3JUISW

S18. National Cancer Institute Clinical Proteomic Tumor Analysis Consortium (CPTAC): The Clinical Proteomic Tumor Analysis Consortium Lung Adenocarcinoma Collection (CPTAC-LUAD) (Version 13) [Data set]. The Cancer Imaging Archive, 2018. https://doi.org/10.7937/K9/TCIA.2018.PAT12TBS

S19. National Cancer Institute Clinical Proteomic Tumor Analysis Consortium (CPTAC): The Clinical Proteomic Tumor Analysis Consortium Lung Squamous Cell Carcinoma Collection (CPTAC-LSCC) (Version 15) [Data set]. The Cancer Imaging Archive, 2018. https://doi.org/10.7937/K9/TCIA.2018.6EMUB5L2

S20. Heller N, et al.: Data from C4KC-KiTS (Version 3) [Data set]. The Cancer Imaging Archive, 2019. https://doi.org/10.7937/TCIA.2019.IX49E8NX

S21. Aerts HJWL, et al.: Data From NSCLC-Radiomics (Version 4) [Data set]. The Cancer Imaging Archive, 2019. https://doi.org/10.7937/K9/TCIA.2015.PF0M9REI

S22. Li P, Wang S, Li T, Lu J, HuangFu Y, Wang D: A Large-Scale CT and PET/CT Dataset for Lung Cancer Diagnosis (Version 5) [Data set]. The Cancer Imaging Archive, 2020. https://doi.org/10.7937/TCIA.2020.NNC2-0461

S23. Kocak B, et al.: Textural differences between renal cell carcinoma subtypes: Machine learning-based quantitative computed tomography texture analysis with independent external validation. European Journal of Radiology 107:149–157, 2018

S24. Uhm KH, et al.: Deep learning for end-to-end kidney cancer diagnosis on multi-phase abdominal computed tomography. npj Precision Oncology 5:54, 2021

S25. Häntze H, et al.: Benchmarking foundation models for renal lesion stratification in CT. arXiv preprint, 2026. https://doi.org/10.48550/arXiv.2605.07749

S26. Luo S, et al.: Multimodal deep learning model for multiclass classification of renal tumors. npj Digital Medicine 9:524, 2026

S27. Wang Z, Gan HS, Jiang J, Bayraktaroglu S, Rulaningtyas R: Lung Cancer Subtype Classification using Multi-Scale Fusion and Hierarchical Learning. In 2025 IEEE International Conference on Bioinformatics and Biomedicine (BIBM): Wuhan, China 6117–6124, 2025

S28. Tomassini S, et al.: On-cloud decision-support system for non-small cell lung cancer histology characterization from thorax computed tomography scans. Computerized Medical Imaging and Graphics 110:102310, 2023

S29. Kang G, Liu K, Hou B, Zhang N: 3D multi-view convolutional neural networks for lung nodule classification. PLOS ONE 12:e0188290, 2017

S30. Wang Q, et al.: Cascaded-Recalibrated Multiple Instance Deep Model for Pathologic-Level Lung Cancer Prediction in CT Images. Computational Intelligence and Neuroscience 2022:9469234, 2022

S31. Esha JF, et al.: Multi-View Soft Attention-Based Model for the Classification of Lung Cancer-Associated Disabilities. Diagnostics 14:2282, 2024

S32. Vandaele R, Mukherjee P, Selby HM, Shah RP, Gevaert O: Topological data analysis of thoracic radiographic images shows improved radiomics-based lung tumor histology prediction. Patterns 4:100657, 2023

S33. Kumar D, Chung AG, Shaifee MJ, Khalvati F, Haider MA, Wong A: Discovery Radiomics for Pathologically-Proven Computed Tomography Lung Cancer Prediction. In Image Analysis and Recognition – ICIAR 2017: Montreal, Canada 54–62, 2017

S34. Shen W, et al.: Learning from Experts: Developing Transferable Deep Features for Patient-Level Lung Cancer Prediction. In Medical Image Computing and Computer-Assisted Intervention – MICCAI 2016: Athens, Greece 124–131, 2016

S35. Wang Q, et al.: Multi-order Transfer Learning for Pathologic Diagnosis of Pulmonary Nodule Malignancy. In 2018 IEEE International Conference on Bioinformatics and Biomedicine (BIBM): Madrid, Spain 2813–2815, 2018

S36. National Cancer Institute Clinical Proteomic Tumor Analysis Consortium (CPTAC): The Clinical Proteomic Tumor Analysis Consortium Acute Myeloid Leukemia Collection (CPTAC-AML) (Version 5) [Data set]. The Cancer Imaging Archive, 2019. https://doi.org/10.7937/TCIA.2019.B6FOE619

S37. National Cancer Institute Clinical Proteomic Tumor Analysis Consortium (CPTAC): The Clinical Proteomic Tumor Analysis Consortium Cutaneous Melanoma Collection (CPTAC-CM) (Version 12) [Data set]. The Cancer Imaging Archive, 2018. https://doi.org/10.7937/K9/TCIA.2018.ODU24GZE

S38. National Cancer Institute Clinical Proteomic Tumor Analysis Consortium (CPTAC): The Clinical Proteomic Tumor Analysis Consortium Sarcomas Collection (CPTAC-SAR) (Version 10) [Data set]. The Cancer Imaging Archive, 2019. https://doi.org/10.7937/tcia.2019.9bt23r95

S39. National Cancer Institute Clinical Proteomic Tumor Analysis Consortium (CPTAC): The Clinical Proteomic Tumor Analysis Consortium Stomach Adenocarcinoma Collection (CPTAC-STAD) (Version 1) [Data set]. The Cancer Imaging Archive, 2026. https://doi.org/10.7937/jw9a-8k71

S40. Lucchesi FR, Aredes ND: The Cancer Genome Atlas Cervical Squamous Cell Carcinoma and Endocervical Adenocarcinoma Collection (TCGA-CESC) (Version 3) [Data set]. The Cancer Imaging Archive, 2016. https://doi.org/10.7937/K9/TCIA.2016.SQ4M8YP4

S41. Kirk S, et al.: The Cancer Genome Atlas Colon Adenocarcinoma Collection (TCGA-COAD) (Version 3) [Data set]. The Cancer Imaging Archive, 2016. https://doi.org/10.7937/K9/TCIA.2016.HJJHBOXZ

S42. Lucchesi FR, Aredes ND: The Cancer Genome Atlas Esophageal Carcinoma Collection (TCGA-ESCA) (Version 3) [Data set]. The Cancer Imaging Archive, 2016. https://doi.org/10.7937/K9/TCIA.2016.VPTNRGFY

S43. Linehan MW, Gautam R, Sadow CA, Levine S: The Cancer Genome Atlas Kidney Chromophobe Collection (TCGA-KICH) (Version 3) [Data set]. The Cancer Imaging Archive, 2016. https://doi.org/10.7937/K9/TCIA.2016.YU3RBCZN

S44. Holback C, et al.: The Cancer Genome Atlas Ovarian Cancer Collection (TCGA-OV) (Version 4) [Data set]. The Cancer Imaging Archive, 2016. https://doi.org/10.7937/K9/TCIA.2016.NDO1MDFQ

S45. Zuley ML, et al.: The Cancer Genome Atlas Prostate Adenocarcinoma Collection (TCGA-PRAD) (Version 4) [Data set]. The Cancer Imaging Archive, 2016. https://doi.org/10.7937/K9/TCIA.2016.YXOGLM4Y

S46. Kirk S, Lee Y, Sadow CA, Levine S: The Cancer Genome Atlas Rectum Adenocarcinoma Collection (TCGA-READ) (Version 3) [Data set]. The Cancer Imaging Archive, 2016. https://doi.org/10.7937/K9/TCIA.2016.F7PPNPNU

S47. Roche C, Bonaccio E, Filippini J: The Cancer Genome Atlas Sarcoma Collection (TCGA-SARC) (Version 3) [Data set]. The Cancer Imaging Archive, 2016. https://doi.org/10.7937/K9/TCIA.2016.CX6YLSUX

S48. Lucchesi FR, Aredes ND: The Cancer Genome Atlas Stomach Adenocarcinoma Collection (TCGA-STAD) (Version 3) [Data set]. The Cancer Imaging Archive, 2016. https://doi.org/10.7937/K9/TCIA.2016.GDHL9KIM

S49. Kirk S, Lee Y, Roche C, Bonaccio E, Filippini J, Jarosz R: The Cancer Genome Atlas Thyroid Cancer Collection (TCGA-THCA) (Version 3) [Data set]. The Cancer Imaging Archive, 2016. https://doi.org/10.7937/K9/TCIA.2016.9ZFRVF1B
