## Supplementary material for "Screening Public Cancer CT Benchmarks for Non-Tumour Shortcuts: Prediction after Body Masking and the Limits of External Validation": Online Resource 3 CLAIM Checklist

*Corresponding author: Hamza El Massaoudy (elmassaoudy.hamza@gmail.com; ORCID: https://orcid.org/0009-0001-8118-7983)


**Completed checklist: Checklist for Artificial Intelligence in Medical Imaging (CLAIM), 2024 update** (Tejani et al., Radiol Artif Intell 2024;6(4):e240300). Answers are Yes, Partly, No or NA (not applicable). Locations name the sections of the article, because page numbers depend on typesetting.

| No. | Section | Item | Reported | Where reported, or note |
| --- | --- | --- | --- | --- |
| 1 | Title/Abstract | Identification as a study of AI methodology, specifying the category of technology used | Yes | Abstract: logistic regression on metadata and linear probes on frozen CT foundation-model features. Methods, Step 4: a 3D network trained from scratch. |
| 2 | Abstract | Summary of study design, methods, results, and conclusions | Yes | Abstract (unstructured): data, tasks, flag rule, image inputs, results, conclusions. |
| 3 | Introduction | Scientific and/or clinical background, including the intended use and role of the AI approach | Yes | Introduction, paragraphs 1–4. Intended use: an audit screen for public benchmarks before download, not a clinical tool. |
| 4 | Introduction | Study aims, objectives, and hypotheses (if not a data-driven approach) | Yes | Introduction (the questions and the numbered contributions); Materials and Methods, Study Design and Data (analyses specified in dated plans; experiments planned after the first results are identified as such). |
| 5 | Methods: Study Design | Prospective or retrospective study | Yes | Materials and Methods, Study Design and Data: retrospective, public data. |
| 6 | Methods: Study Design | Study goal | Yes | Introduction, final paragraphs (questions and numbered contributions): detect label–acquisition associations in benchmarks and test their reach into image models and external validation. |
| 7 | Methods: Data | Data sources | Yes | Materials and Methods, Study Design and Data; Step 3: External Transfer; Online Resource 1, Table S1 (collections, versions, DOIs, citations); retrieval date and label rules in Materials and Methods, Study Design and Data. |
| 8 | Methods: Data | Inclusion and exclusion criteria | Yes | Materials and Methods, Study Design and Data (task eligibility; main-series rule and exclusions); Online Resource 1, Table S2. |
| 9 | Methods: Data | Data preprocessing | Yes | Methods, Steps 2 and 4. Online Resource 1, Table S5 and supplementary methods, give preprocessing, encoder versions, mask construction and geometry. |
| 10 | Methods: Data | Selection of data subsets | Yes | Materials and Methods: one main series per patient by a fixed rule; background-only and silhouette inputs from a body mask; tumour-only, lungs-only and harmonized inputs in Step 4. |
| 11 | Methods: Data | De-identification | Yes | Materials and Methods, Study Design and Data: public data de-identified by The Cancer Imaging Archive; date handling in Online Resource 1 (supplementary methods, Dates). |
| 12 | Methods: Data | Missing data | Yes | Online Resource 1, supplementary methods (median imputation with missingness indicators; rare categories pooled); Results (724 of 725 scans embedded); a missingness-only model (Online Resource 4, Table S7); patients without a detected tumour left out of the tumour-only analyses (Online Resource 1, Table S13a). |
| 13 | Methods: Data | Image acquisition protocol | Yes | Methods, Steps 1, 3 and 5. Online Resource 1, Figs. S2, S3 and S6, presents acquisition by class, decoding and field groups. |
| 14 | Methods: Reference Standard | Definition of method(s) used to obtain the reference standard | Yes | Materials and Methods, Study Design and Data: Genomic Data Commons stage and grade, collection clinical files, collection membership, LIDC-IDRI diagnosis data; |

| No. | Section | Item | Reported | Where reported, or note |
|---|---|---|---|---|
| | | | | Online Resource 1, Table S2 (label sources); label rules and retrieval date in Materials and Methods, Study Design and Data. |
| 15 | Methods: Reference Standard | Rationale for choosing the reference standard | Yes | The labels are those the public benchmarks provide, which is what the audit examines; their limits are discussed (Discussion, Limitations and future research). |
| 16 | Methods: Reference Standard | Source of reference standard annotations | Yes | Source records only (Genomic Data Commons, collection clinical files, patient identifiers); no new annotation. The public manual tumour contours of NSCLC-Radiomics served only to check the automatic tumour segmentation of Step 4. |
| 17 | Methods: Reference Standard | Annotation of test set | NA | No annotation was performed; labels were taken from source records. |
| 18 | Methods: Reference Standard | Measures of inter- and intrarater variability of features described by the annotators | NA | No new image annotation was performed. |
| 19 | Methods: Data Partitions | How data were assigned to partitions | Yes | Materials and Methods, Evaluation Metrics and Statistical Analysis: five repeats of stratified five-fold cross-validation; external models fitted on all source patients only; five-fold cross-validation with three training seeds for the network of Step 4; Online Resource 1, supplementary methods. |
| 20 | Methods: Data Partitions | Level at which partitions are disjoint | Yes | Patient level (one main series per patient); in the refitting analysis, copies of a patient kept in one fold (Online Resource 1). |
| 21 | Methods: Testing Data | Intended sample size | Yes | Sample sizes are those of the public collections. Post hoc, the true AUC needed for the flag's confidence-interval criterion to be met with 80% probability was computed by simulation at each task's class sizes, and for the external cohorts (Results; Online Resource 4, Tables S12a and S20a); the single positive 73-patient cohort is stated as a limitation. |
| 22 | Methods: Model | Detailed description of model | Yes | Materials and Methods, Step 1 (L2-regularized logistic regression), Step 2 (frozen CT-FM and Merlin with linear probes) and Step 4 (3D ResNet-18 trained from scratch); Online Resource 1, Table S5 and supplementary methods. |
| 23 | Methods: Model | Software libraries, frameworks, and packages | Yes | Online Resource 1, supplementary methods and Table S5, and Online Resource 2, requirements. |
| 24 | Methods: Model | Initialization of model parameters | Yes | Frozen pretrained encoders at pinned revisions (Online Resource 1, Table S5); the logistic regressions are fitted deterministically (lbfgs); the network of Step 4 was initialized at random with three seeds. |
| 25 | Methods: Training | Details of training approach | Yes | Materials and Methods and Online Resource 1: $C = 1$, balanced class weights, no tuning, no augmentation, lbfgs with at most 5000 iterations; network of Step 4: AdamW, 60 epochs, flips and small rotations, no tuning. |
| 26 | Methods: Training | Method of selecting the final model | Yes | Methods, Step 1 and Online Resource 1, supplementary methods. The logistic-regression settings were fixed in advance. |
| 27 | Methods: Training | Ensembling technique | Yes | None for the logistic models. For the network of Step 4, predictions were averaged over three training seeds (Online Resource 1, supplementary methods). |
| 28 | Methods: Evaluation | Metrics of model performance | Yes | Materials and Methods, Evaluation Metrics and Statistical Analysis: AUC (macro one-versus-rest for more than two classes); within-site AUC and Spearman correlation in Steps 1 and 2. |
| 29 | Methods: Evaluation | Statistical measures of significance and uncertainty | Yes | Materials and Methods, Evaluation Metrics and Statistical Analysis, and Online Resource 1: bootstrap CIs, Monte Carlo permutation tests, Benjamini–Hochberg and Holm corrections, testing families; software versions. |

| No. | Section | Item | Reported | Where reported, or note |
| --- | --- | --- | --- | --- |
| 30 | Methods: Evaluation | Robustness or sensitivity analysis | Yes | Results and Online Resource 4, Table S7: 20 further seeds, refitting sensitivity analyses (internal, and of the external transfer in R30), acquisition swap, silhouette and header-only models; region-restricted inputs, body-size, positioning and scan-extent measures and harmonized geometry (Step 4; Online Resource 1, Table S13); word review and strictly technical model in Online Resource 1, section 7. |
| 31 | Methods: Evaluation | Methods for explainability or interpretability | Yes | Online Resource 1, Figs. S2, S3 and S6. Fig. 4 of the article presents lesion-restricted inputs and body-size, positioning and scan-extent measures. |
| 32 | Methods: Evaluation | Evaluation on internal data | Yes | Results, Table 2, Figs. 2 and 4 and Online Resource 1, Tables S13 and S15–S18. |
| 33 | Methods: Evaluation | Testing on external data | Yes | Methods, Step 3; Results; Table 3 and Figs. 3 and 4. Online Resource 4, Tables S9, S10 and S20, and Online Resource 1, Table S18, give secondary and complete transfer results. |
| 34 | Methods: Evaluation | Clinical trial registration | NA | Not a clinical trial. |
| 35 | Results: Data | Numbers of patients or examinations included and excluded | Partly | No patient-flow diagram. Numbers in Methods (Study Design and Data, Step 3), Fig. 1, Results and Table 3; Online Resource 1, Tables S1, S2, S8 and S13; per-patient task tables in Online Resource 2. |
| 36 | Results: Data | Demographic and clinical characteristics of cases in each partition and dataset | Partly | Class sizes in Tables 2 and 3; sex and age by class only where recorded (Online Resource 4, Table S11; Online Resource 1, Table S15). |
| 37 | Results: Model Performance | Performance metrics and measures of statistical uncertainty | Yes | Tables 2–4 and Figs. 2–4 of the article. Online Resource 1 gives full estimates and tests. |
| 38 | Results: Model Performance | Estimates of diagnostic performance and their precision | Yes | Main AUC estimates with 95% CIs are in Tables 2 and 3 and Figs. 2–4 (Table 4 gives published values without CIs). The benchmarks evaluate label discrimination. Sensitivity, specificity and calibration are outside the scope of the audit. |
| 39 | Results: Model Performance | Failure analysis of incorrect results | No | No confusion matrices or case examples. The two below-chance results are analysed (Results; Online Resource 4, Table S7). |
| 40 | Discussion | Study limitations | Yes | Discussion, Limitations and future research. |
| 41 | Discussion | Implications for practice, including intended use and/or clinical role | Yes | Discussion, Implications for benchmark users (Table 5) and Practical message for clinicians; Conclusions. |
| 42 | Other information | Provide a reference to the full study protocol or to additional technical details | Partly | Dated analysis plans and run records in the study repository (Data Availability; https://github.com/hamzaelmassaoudy/tcia-shortcut-audit, archived on Zenodo); a planning record of the results seen when each analysis was planned (Online Resource 4, Table S12j); technical details in Online Resource 1. |
| 43 | Other information | Statement about the availability of software, trained model, and/or data | Yes | Data Availability and Code Availability statements; the open tool as Online Resource 2. |
| 44 | Other information | Sources of funding and other support; role of funders | Yes | Funding statement: no funding. |
