## Supplementary material for "Screening Public Cancer CT Benchmarks for Non-Tumour Shortcuts: Prediction after Body Masking and the Limits of External Validation": Online Resource 4

*Corresponding author: Hamza El Massaoudy (elmassaoudy.hamza@gmail.com; ORCID: https://orcid.org/0009-0001-8118-7983)


---

#### About this resource

Robustness checks and additional analyses that support statements in the article, which cites them by table number. Whether each analysis was planned or post hoc is stated in its heading and in the planning record (Table S12j). The article's two external rules are the CI rule (planned: external CI above 0.5; the original rule here) and the CI-and-permutation rule (post hoc for Step 3: also a Holm-adjusted target-label permutation P below 0.05; the strict test here). Tables and figures are numbered across Online Resources 1 and 4: this resource holds Tables S7, S9–S12, S14 and S20; Online Resource 1 holds Tables S1–S6, S8, S13, S15–S19 and S21 and Figs. S1–S9, the methods and the references.

Terms: the seven body-size, positioning and scan-extent measures of the article (Step 4) are called habitus measures in this resource, as in the dated analysis plans and the result files.

#### 1. Post hoc robustness checks

**Table S7** Post hoc checks and their main results (files in the analysis repository, folders results/12_review_checks, 13_transfer_checks and 14_screen_checks)

| Check | Content and main result |
| --- | --- |
| R1 | image-probe P and q values, the full-image probe applied to background inputs and the swap details |
| R2 | shared-scan check between source and target cohorts (no header fingerprint matched; the only two pairs above cosine 0.95, 0.961 and 0.951, both match one NSCLC Radiogenomics scan to two different TCGA patients, which argues against a shared scan; closest cross-cohort embedding similarity 0.886–0.961 against 0.971–0.984 for different patients within the source) |
| R3 | 20 further cross-validation seeds: all four metadata flags held under every seed; LIDC-IDRI benign versus malignant and TCGA-LIHC grade were flagged under 8 and 7 seeds; image probes: lung Merlin full image and background 20 of 20, LIDC-IDRI CT-FM full image 20 of 20, LIDC-IDRI CT-FM background 6, Merlin background 17 and Merlin full image 13 (`r3_summary.csv`) |
| R4 | site table and the two inverse associations against their permutation nulls (CPTAC-PDA Merlin silhouette: lower-tail $P = 0.016$, with the folds drawn again for every permutation) |
| R5 | candidate tasks, field completeness by class, missingness-only baseline (flagged tasks 0.539–0.688) and scan profile by class |
| R6 | mask quality-control figure (Fig. S1) and the masked share of the volume per task |
| R7 | external transfer with the source models fixed (target-label permutation, Holm across 20): CPTAC Merlin background $P = 0.003$, Merlin full image 0.036, CT-FM background 0.079; all other comparisons 1.000 (`r7_external_strict.csv`) |
| R8 | refitting sensitivity analysis (1000 resamples, every model refitted; coverage not established), for the nine flagged models: renal subtype metadata 0.846: recentered 0.723–0.970, resample mean 0.807, percentiles 0.658–0.908; CPTAC-PDA stage metadata 0.840: recentered 0.699–0.982, resample mean 0.795, percentiles 0.642–0.922; lung metadata 0.827: recentered 0.725–0.930, resample mean 0.826, percentiles 0.717–0.916; lung Merlin full image 0.763: recentered 0.624–0.902, resample mean 0.720, percentiles 0.580–0.859; lung Merlin background 0.821: recentered 0.702–0.941, resample mean 0.746, percentiles 0.618–0.859; LIDC-IDRI metadata 0.790: recentered 0.668–0.913, resample mean 0.774, percentiles 0.644–0.885; LIDC-IDRI CT-FM full image 0.753: recentered 0.622–0.883, resample mean 0.693, percentiles 0.563–0.823; LIDC-IDRI CT-FM background 0.719: recentered 0.567–0.871, resample mean 0.662, percentiles 0.505–0.811; LIDC-IDRI Merlin background 0.726: recentered 0.595–0.857, resample mean 0.675, percentiles 0.535–0.799. Ranges were 1.3–1.6 times as wide as the conditional CIs (1.3–1.7 over all 20 models) (`r8_refit_bootstrap.csv`, `r8b_model_summary.csv`, `r8b_training_size.csv`) |
| R9 | sex and age by class from the study records of the TCIA interface (Table S11; `r9_demographics_by_class.csv`) |
| R10 | two other main-series rules for the metadata screen of the four flagged tasks: every flag held (fewest images, series changed for 58–212 patients in three tasks, AUC 0.774–0.880; nearest 5 mm, 11–12 patients in two tasks, 0.790–0.839; no change in LIDC-IDRI) (Table S12h) |

| Check | Content and main result |
| --- | --- |
| R11 | single-property baselines: in LUAD versus LUSC the Merlin background exceeded each (smallest difference 0.175); in LIDC-IDRI it did not exceed reconstruction diameter (0.634) or sex and age (0.810); flagged elsewhere: reconstruction diameter for NSCLC Radiogenomics EGFR mutation (0.703) and sex and age for the four Duke breast MRI labels; R11b, in LIDC-IDRI the missingness of sex and age alone gave 0.744 and the recorded values 0.618 (Table S12e–g) |
| R12 | the 9 scans with the body cut off by the field of view: refitting without them lost no flag; the lung CT-FM background probe, just below the flag with all scans, was flagged without the one cut-off scan (AUC 0.709; lower bound 0.610) (Table S12d) |
| R13 | kernel decoding within vendor: background only 0.786–0.915 (Table S12i) |
| R14 | AUC needed for the flag's CI criterion with 80% probability: metadata screen 0.654–0.793, image probes 0.701–0.793 (Table S12a) |
| R15 | multiplicity across encoders and inputs: both shortcut designations held, LIDC-IDRI CT-FM through the swap alone (Table S12b, c) |
| R16 | planning record (Table S12j) |
| R17 | crossed assembly of external test sets: the same fixed TCGA background-only probes gave 0.288–0.745 over 12 test sets whose classes came from different cohorts, and 0.331–0.720 with labels permuted within cohorts (Table S12l) |
| R18 | sex and the CPTAC transfer: within-sex AUC 0.653–0.751 for the three probes with unstratified CIs above 0.50; sex alone 0.542 (Table S12k) |
| R19 | contributing country and the CPTAC transfer: country alone 0.666 (0.535–0.785); within country, Merlin full image 0.703 (0.530–0.855), background-only 0.652 and 0.660 with CIs including 0.5, silhouettes 0.508 and 0.602 (Table S12m) |
| R20 | positive control of the metadata screen (1680 synthetic tasks): 1 of 240 null tasks flagged; 80% detection at an oracle AUC of 0.79 (100 patients) and 0.72 (250 patients) (Table S12n) |
| R21 | mask coverage by class: higher in LIDC-IDRI primary cancers (AUC 0.681, $q = 0.008$); no difference in the other three flagged tasks (Table S12o) |

#### 2. Decomposition of the CPTAC transfer (post hoc)

**Table S9** Models fitted on TCGA lung and applied to CPTAC lung

| Model fitted on TCGA lung | External AUC on CPTAC lung (95% CI) | External CI above 0.5 |
| --- | --- | --- |
| CT-FM, background only | 0.677 (0.553–0.796) | Yes |
| Merlin, background only | 0.739 (0.610–0.855) | Yes |
| CT-FM, silhouette | 0.637 (0.510–0.761) | Yes |
| Merlin, silhouette | 0.676 (0.537–0.793) | Yes |
| DICOM header fields | 0.517 (0.379–0.656) | No |
| Body size | 0.474 (0.339–0.611) | No |

Yes, the lower bound of the external 95% confidence interval (CI) lies above 0.5 (the CI rule of the plans). Of these models, only the two background-only probes entered the Holm-corrected test (Table S7, R7): the Merlin probe transferred and the CT-FM probe did not. CPTAC, Clinical Proteomic Tumor Analysis Consortium; DICOM, Digital Imaging and Communications in Medicine; TCGA, The Cancer Genome Atlas

#### 3. Secondary transfer analyses and the vendor-held-out test

**Table S10** (a) Metadata model fitted on TCGA lung and applied to the external lung cohorts

| Target | TCGA internal AUC | Target's own metadata AUC (95% CI) | External AUC (95% CI) | CI-only reading under the original rule |
| --- | --- | --- | --- | --- |
| NSCLC Radiogenomics | 0.827 | 0.604 (0.517–0.688) | 0.565 (0.452–0.675) | CI includes 0.50 |
| CPTAC lung | 0.827 | 0.700 (0.575–0.810) | 0.422 (0.284–0.560) | CI includes 0.50 |

**Table S10** (b) Reverse direction: probes fitted on each target and applied to the TCGA source

| Target → source | Encoder | Input | Target's own AUC (95% CI) | AUC on TCGA (95% CI) | P | CI-only reading under the original rule |
| --- | --- | --- | --- | --- | --- | --- |
| NSCLC Radiogenomics → TCGA lung | CT-FM | full image | 0.608 (0.514–0.695) | 0.538 (0.422–0.656) | 0.334 | CI includes 0.50 |
| NSCLC Radiogenomics → TCGA lung | CT-FM | background only | 0.620 (0.535–0.704) | 0.705 (0.602–0.798) | 0.011 | CI above 0.50 |
| NSCLC Radiogenomics → TCGA lung | Merlin | full image | 0.635 (0.538–0.720) | 0.516 (0.402–0.628) | 0.373 | CI includes 0.50 |
| NSCLC Radiogenomics → TCGA lung | Merlin | background only | 0.570 (0.480–0.666) | 0.496 (0.376–0.615) | 0.471 | CI includes 0.50 |
| CPTAC lung → TCGA lung | CT-FM | full image | 0.455 (0.339–0.578) | 0.499 (0.385–0.607) | 0.480 | CI includes 0.50 |
| CPTAC lung → TCGA lung | CT-FM | background only | 0.448 (0.336–0.567) | 0.545 (0.428–0.661) | 0.302 | CI includes 0.50 |
| CPTAC lung → TCGA lung | Merlin | full image | 0.730 (0.615–0.830) | 0.627 (0.514–0.733) | 0.074 | CI above 0.50 |
| CPTAC lung → TCGA lung | Merlin | background only | 0.604 (0.482–0.717) | 0.560 (0.449–0.671) | 0.282 | CI includes 0.50 |
| C4KC-KiTS → TCGA kidney | CT-FM | full image | 0.523 (0.407–0.640) | 0.494 (0.360–0.631) | 0.583 | CI includes 0.50 |
| C4KC-KiTS → TCGA kidney | CT-FM | background only | 0.482 (0.356–0.620) | 0.537 (0.410–0.653) | 0.308 | CI includes 0.50 |
| C4KC-KiTS → TCGA kidney | Merlin | full image | 0.554 (0.438–0.674) | 0.583 (0.450–0.706) | 0.146 | CI includes 0.50 |
| C4KC-KiTS → TCGA kidney | Merlin | background only | 0.429 (0.295–0.568) | 0.501 (0.380–0.624) | 0.684 | CI includes 0.50 |

**Table S10** (c) LIDC-IDRI primary versus metastatic, with one of the two scanner vendors held out at a time (post hoc)

| Encoder | Input | AUC, all patients | AUC, vendor held out (95% CI) |
| --- | --- | --- | --- |
| CT-FM | full image | 0.753 | 0.396 (0.282–0.513) |
| CT-FM | background only | 0.719 | 0.455 (0.340–0.569) |
| Merlin | full image | 0.700 | 0.467 (0.354–0.590) |
| Merlin | background only | 0.726 | 0.398 (0.283–0.521) |

(a) and (b) were secondary analyses of the transfer plan, fixed before it was run; (c) was added after the first image results and fixed before it was run. These secondary readings follow the original CI-only rule. A lower 95% confidence bound above 0.50 indicates above-chance ranking, and an upper bound below 0.50 indicates reversed ranking. A gap CI above zero indicates a loss relative to the internal AUC. P, one-sided permutation P from refitting on permuted labels of the training cohort. In (a), the TCGA metadata model did not transfer although CPTAC's own metadata predicted its classes; in (b), two of 12 reverse transfers lay above chance. AUC, area under the receiver operating characteristic curve; CPTAC, Clinical Proteomic Tumor Analysis Consortium; TCGA, The Cancer Genome Atlas

#### 4. Sex and age by class (post hoc)

**Table S11** Sex and age by class in the four flagged tasks and the external lung cohorts

| Task or cohort | Class | Patients | Male (patients with known sex) | Median age, years (IQR; patients with known age) |
| --- | --- | --- | --- | --- |
| renal subtype (KIRC vs KIRP) | TCGA-KIRC | 236 | 64% (236) | 59 (51–69; 232) |
| renal subtype (KIRC vs KIRP) | TCGA-KIRP | 23 | 87% (23) | 56 (48–65; 23) |
| CPTAC-PDA: stage | early (I-II) | 47 | 55% (47) | 67 (62–71; 43) |
| CPTAC-PDA: stage | late (III-IV) | 21 | 45% (20) | 61.5 (57.75–73.25; 20) |
| lung histology (LUAD vs LUSC) | TCGA-LUAD | 67 | 42% (67) | 66 (60–72; 65) |
| lung histology (LUAD vs LUSC) | TCGA-LUSC | 37 | 57% (37) | 72 (64–75; 37) |
| LIDC-IDRI: primary vs metastatic | metastatic | 51 | 55% (51) | 61.5 (50.25–67.75; 50) |
| LIDC-IDRI: primary vs metastatic | primary lung cancer | 43 | 38% (32) | 64 (61–70.5; 18) |

| Task or cohort | Class | Patients | Male (patients with known sex) | Median age, years (IQR; patients with known age) |
| --- | --- | --- | --- | --- |
| external lung cohort: CPTAC | adenocarcinoma | 37 | 61% (36) | 67 (60–71; 36) |
| external lung cohort: CPTAC | squamous cell carcinoma | 36 | 69% (36) | 67.5 (63.75–70; 32) |
| external lung cohort: Lung-PET-CT-Dx | adenocarcinoma | 251 | not available | not available |
| external lung cohort: Lung-PET-CT-Dx | squamous cell carcinoma | 61 | not available | not available |
| external lung cohort: NSCLC Radiogenomics | adenocarcinoma | 166 | 58% (156) | 68 (62–75.5; 166) |
| external lung cohort: NSCLC Radiogenomics | squamous cell carcinoma | 33 | 79% (29) | 70 (66–74; 33) |
| external lung cohort: NSCLC-Radiomics | adenocarcinoma | 51 | not available | not available |
| external lung cohort: NSCLC-Radiomics | squamous cell carcinoma | 152 | not available | not available |

From the study records of the TCIA interface (PatientSex, PatientAge; first study with a value per patient). NSCLC-Radiomics and Lung-PET-CT-Dx were not in the study inventory. Descriptive only; no test was made. IQR, interquartile range; TCIA, The Cancer Imaging Archive

### 5. Robustness checks R10–R21 (post hoc)

The rules of checks R10–R16 were written into the analysis plan (section 7k) and committed to the authors' version-controlled repository before any of them was run; R11b was added after R11's result was seen. R17 and R18 were written into section 7l of the plan on 6 November 2026, and R19–R21 into sections 7m and 7n on 7 November 2026, each after the earlier results had been seen and before they were computed. All use saved files only; no image was downloaded.

**Table S12** (a) Detectable AUC (R14): the true AUC at which the CI part of the flag rule (lower bound of the 95% patient-bootstrap CI ≥ 0.60) is met with 80% probability, at each task's class sizes

| Task | Patients (class sizes) | Metadata AUC, observed | AUC needed, metadata screen | Patients with an embedded scan | Highest background-only AUC, observed | AUC needed, image probe |
| --- | --- | --- | --- | --- | --- | --- |
| renal subtype (KIRC vs KIRP) | 259 (236/23) | 0.846 | 0.764 | 259 | 0.624 | 0.764 |
| CPTAC-PDA: stage | 68 (47/21) | 0.840 | 0.787 | 68 | 0.563 | 0.787 |
| lung histology (LUAD vs LUSC) | 104 (67/37) | 0.827 | 0.749 | 104 | 0.821 | 0.749 |
| LIDC-IDRI: primary vs metastatic | 94 (51/43) | 0.790 | 0.750 | 94 | 0.726 | 0.750 |
| LIDC-IDRI: benign vs malignant | 130 (36/94) | 0.688 | 0.743 | 130 | 0.579 | 0.743 |
| TCGA-LIHC: grade | 75 (27/48) | 0.688 | 0.772 | 75 | 0.565 | 0.772 |
| TCGA-BLCA: stage | 107 (41/66) | 0.625 | 0.745 | 106 | 0.515 | 0.746 |
| TCGA-KIRC: stage | 236 (141/95) | 0.615 | 0.701 | 236 | 0.509 | 0.701 |
| NSCLC Radiogenomics: histology | 199 (166/33) | 0.604 | 0.739 | 199 | 0.620 | 0.739 |
| PROSTATEx: clinically significant | 204 (134/70) | 0.589 | 0.713 | – | – | – |
| NSCLC Radiogenomics: EGFR mutation | 166 (41/125) | 0.554 | 0.732 | 166 | 0.591 | 0.732 |
| TCGA-LIHC: stage | 73 (52/21) | 0.528 | 0.788 | 73 | 0.480 | 0.788 |
| UPENN-GBM: MGMT methylation | 262 (111/151) | 0.519 | 0.696 | – | – | – |
| Duke-Breast-Cancer-MRI: PR status | 922 (324/598) | 0.512 | 0.654 | – | – | – |
| TCGA-KIRC: grade | 236 (138/98) | 0.510 | 0.701 | 236 | 0.531 | 0.701 |
| Duke-Breast-Cancer-MRI: molecular subtype | 922 (104/59/595/164) | 0.504 | not simulated (4 classes) | – | – | – |
| Duke-Breast-Cancer-MRI: ER status | 922 (236/686) | 0.501 | 0.659 | – | – | – |
| Duke-Breast-Cancer-MRI: HER2 status | 922 (759/163) | 0.496 | 0.669 | – | – | – |
| TCGA-UCEC: grade | 64 (36/28) | 0.494 | 0.782 | 64 | 0.514 | 0.782 |
| HCC-TACE-Seg: stage | 105 (57/48) | 0.479 | 0.743 | 105 | 0.589 | 0.743 |
| CPTAC-CCRCC: grade | 63 (20/43) | 0.431 | 0.793 | 63 | 0.528 | 0.793 |
| NSCLC Radiogenomics: KRAS mutation | 165 (36/129) | 0.426 | 0.739 | 165 | 0.506 | 0.739 |
| CPTAC-CCRCC: stage | 64 (41/23) | 0.392 | 0.786 | 64 | 0.548 | 0.786 |
| TCGA-BRCA: stage | 137 (115/22) | 0.377 | 0.765 | – | – | – |
| CPTAC-UCEC: grade | 69 (20/49) | 0.370 | 0.789 | 69 | 0.614 | 0.789 |
| CPTAC-PDA: grade | 71 (20/51) | 0.369 | 0.787 | 71 | 0.561 | 0.787 |

Simulation with binormal scores of equal variance, 1,000 data sets per AUC value and 1,000 bootstrap resamples each, bisection to 0.001 with common random numbers (seed 2026). The permutation q criterion and the averaging over cross-validation repeats were not modelled; the q criterion can only raise the AUC needed. –, MRI task or no image probe

**Table S12** (b) Multiplicity across encoders and inputs (R15): image probes of the four flagged tasks

| Task | Encoder | Input | AUC | 95% CI | 98.75% CI | q, 4 tasks (as in the article) | q, 16 tests | Flagged as in the article | Flagged with adjustment |
| --- | --- | --- | --- | --- | --- | --- | --- | --- | --- |
| renal subtype (KIRC vs KIRP) | CT-FM | full image | 0.603 | 0.488–0.722 | 0.451–0.753 | 0.421 | 0.449 | no | no |
| renal subtype (KIRC vs KIRP) | CT-FM | background only | 0.617 | 0.513–0.723 | 0.481–0.757 | 0.322 | 0.429 | no | no |

| Task | Encoder | Input | AUC | 95% CI | 98.75% CI | q, 4 tasks (as in the article) | q, 16 tests | Flagged as in the article | Flagged with adjustment |
| --- | --- | --- | --- | --- | --- | --- | --- | --- | --- |
| renal subtype (KIRC vs KIRP) | Merlin | full image | 0.518 | 0.409–0.640 | 0.375–0.666 | 0.544 | 0.449 | no | no |
| renal subtype (KIRC vs KIRP) | Merlin | background only | 0.624 | 0.506–0.741 | 0.480–0.772 | 0.055 | 0.082 | no | no |
| CPTAC-PDA: stage | CT-FM | full image | 0.555 | 0.417–0.681 | 0.377–0.716 | 0.421 | 0.446 | no | no |
| CPTAC-PDA: stage | CT-FM | background only | 0.563 | 0.432–0.680 | 0.397–0.709 | 0.096 | 0.128 | no | no |
| CPTAC-PDA: stage | Merlin | full image | 0.440 | 0.310–0.566 | 0.274–0.605 | 0.931 | 0.931 | no | no |
| CPTAC-PDA: stage | Merlin | background only | 0.509 | 0.369–0.648 | 0.336–0.684 | 0.295 | 0.429 | no | no |
| lung histology (LUAD vs LUSC) | CT-FM | full image | 0.595 | 0.496–0.689 | 0.475–0.712 | 0.194 | 0.155 | no | no |
| lung histology (LUAD vs LUSC) | CT-FM | background only | 0.696 | 0.5996–0.787 | 0.572–0.803 | 0.024 | 0.027 | no | no |
| lung histology (LUAD vs LUSC) | Merlin | full image | 0.763 | 0.667–0.852 | 0.635–0.876 | 0.004 | 0.005 | yes | yes |
| lung histology (LUAD vs LUSC) | Merlin | background only | 0.821 | 0.738–0.893 | 0.715–0.915 | 0.004 | 0.005 | yes | yes |
| LIDC-IDRI: primary vs metastatic | CT-FM | full image | 0.753 | 0.659–0.838 | 0.634–0.863 | 0.004 | 0.005 | yes | yes |
| LIDC-IDRI: primary vs metastatic | CT-FM | background only | 0.719 | 0.620–0.811 | 0.590–0.827 | 0.008 | 0.006 | yes | no |
| LIDC-IDRI: primary vs metastatic | Merlin | full image | 0.700 | 0.5997–0.793 | 0.564–0.823 | 0.010 | 0.013 | no | no |
| LIDC-IDRI: primary vs metastatic | Merlin | background only | 0.726 | 0.629–0.817 | 0.609–0.838 | 0.004 | 0.006 | yes | yes |

With adjustment: lower bound of the 98.75% CI (95% Bonferroni-adjusted for the four encoder–input tests of a task) $\geq 0.60$ and $q < 0.05$ with Benjamini–Hochberg over all 16 tests. The CIs come from a refit with notebook 05's code, splits and bootstrap resamples, which reproduced every AUC and lower bound of the article within 0.001 (the lower bound of the CT-FM background-only lung probe is 0.5996 here and 0.5995 in Table S16); P values are notebook 05's

**Table S12** (c) Multiplicity across encoders (R15): the acquisition swap and the shortcut designation

| Task | Encoder | Scans swapped | Shift toward the thicker class | Lower bound, 95% / 97.5% CI | Swap minus control | Lower bound, 95% / 97.5% CI | Swap rule met, 95% | Swap rule met, 97.5% | Shortcut as in the article | Shortcut with adjustment |
| --- | --- | --- | --- | --- | --- | --- | --- | --- | --- | --- |
| renal subtype (KIRC vs KIRP) | CT-FM | not applicable | – | – | – | – | no | no | no | no |
| renal subtype (KIRC vs KIRP) | Merlin | not applicable | – | – | – | – | no | no | no | no |
| CPTAC-PDA: stage | CT-FM | 14 | 0.022 | −0.051 / −0.063 | 0.034 | −0.059 / −0.071 | no | no | no | no |
| CPTAC-PDA: stage | Merlin | 14 | 0.051 | −0.002 / −0.012 | 0.001 | −0.089 / −0.099 | no | no | no | no |
| lung histology (LUAD vs LUSC) | CT-FM | 21 | 0.100 | 0.068 / 0.064 | −0.156 | −0.232 / −0.242 | no | no | no | no |
| lung histology (LUAD vs LUSC) | Merlin | 21 | 0.000 | −0.086 / −0.100 | −0.049 | −0.191 / −0.217 | no | no | yes | yes |
| LIDC-IDRI: primary vs metastatic | CT-FM | 30 | 0.121 | 0.078 / 0.071 | 0.071 | 0.033 / 0.029 | yes | yes | yes | yes |
| LIDC-IDRI: primary vs metastatic | Merlin | 30 | 0.073 | 0.016 / 0.008 | −0.018 | −0.066 / −0.071 | no | no | no | no |

The swap rule: mean shift $\geq 0.05$ with both lower bounds above 0. Shortcut (plan 7d.7): full-image probe flagged, and the background-only probe flagged or the swap rule met; with adjustment, every part uses the adjusted criteria of (b) and the 97.5% swap CIs (two encoders). The swap applies when the class medians of slice spacing differ by at least 0.5 mm

**Table S12** (d) Scans with the body cut off by the field of view (R12): image probes refitted without them

| Task | Encoder | Input | Scans removed | All scans, refit: AUC (95% CI) | Without cut-off scans: AUC (95% CI) | Same flag decision |
| --- | --- | --- | --- | --- | --- | --- |
| renal subtype (KIRC vs KIRP) | CT-FM | full image | 7 | 0.603 (0.488–0.722) | 0.594 (0.473–0.715) | yes |
| renal subtype (KIRC vs KIRP) | CT-FM | background only | 7 | 0.617 (0.513–0.723) | 0.605 (0.502–0.705) | yes |
| renal subtype (KIRC vs KIRP) | CT-FM | silhouette | 7 | 0.654 (0.550–0.754) | 0.640 (0.533–0.747) | yes |
| renal subtype (KIRC vs KIRP) | Merlin | full image | 7 | 0.518 (0.409–0.640) | 0.515 (0.404–0.634) | yes |
| renal subtype (KIRC vs KIRP) | Merlin | background only | 7 | 0.624 (0.506–0.741) | 0.618 (0.493–0.738) | yes |
| renal subtype (KIRC vs KIRP) | Merlin | silhouette | 7 | 0.609 (0.484–0.725) | 0.609 (0.481–0.722) | yes |
| CPTAC-PDA: stage | CT-FM | full image | 1 | 0.555 (0.417–0.681) | 0.560 (0.416–0.700) | yes |
| CPTAC-PDA: stage | CT-FM | background only | 1 | 0.563 (0.432–0.680) | 0.565 (0.427–0.693) | yes |
| CPTAC-PDA: stage | CT-FM | silhouette | 1 | 0.572 (0.442–0.701) | 0.569 (0.420–0.708) | yes |
| CPTAC-PDA: stage | Merlin | full image | 1 | 0.440 (0.310–0.566) | 0.399 (0.267–0.539) | yes |
| CPTAC-PDA: stage | Merlin | background only | 1 | 0.509 (0.369–0.648) | 0.572 (0.429–0.715) | yes |
| CPTAC-PDA: stage | Merlin | silhouette | 1 | 0.315 (0.214–0.424) | 0.337 (0.235–0.451) | yes |
| lung histology (LUAD vs LUSC) | CT-FM | full image | 1 | 0.595 (0.496–0.689) | 0.612 (0.513–0.702) | yes |
| lung histology (LUAD vs LUSC) | CT-FM | background only | 1 | 0.696 (0.5996–0.787) | 0.709 (0.610–0.799)[a] | no |
| lung histology (LUAD vs LUSC) | CT-FM | silhouette | 1 | 0.588 (0.495–0.686) | 0.605 (0.502–0.703) | yes |
| lung histology (LUAD vs LUSC) | Merlin | full image | 1 | 0.763 (0.667–0.852)[a] | 0.751 (0.656–0.839)[a] | yes |
| lung histology (LUAD vs LUSC) | Merlin | background only | 1 | 0.821 (0.738–0.893)[a] | 0.802 (0.717–0.880)[a] | yes |
| lung histology (LUAD vs LUSC) | Merlin | silhouette | 1 | 0.571 (0.463–0.674) | 0.568 (0.460–0.673) | yes |

The 9 scans whose dilated body mask covers $\geq 75\%$ of the image (CPTAC-PDA: stage, late (III-IV): 1; lung histology (LUAD vs LUSC), TCGA-LUSC: 1; renal subtype (KIRC vs KIRP), TCGA-KIRC: 7). LIDC-IDRI primary versus metastatic has none and keeps its published values. [a] Flagged (lower bound $\geq 0.60$ and $q < 0.05$, Benjamini–Hochberg over the four flagged tasks per encoder and input)

**Table S12** (e) Single-property baselines (R11): AUC (95% CI) of a model on one property alone

| Task | Patients | Scan length | Reconstruction diameter | Scan length and reconstruction diameter | Sex and age |
| --- | --- | --- | --- | --- | --- |
| renal subtype (KIRC vs KIRP) | 259 | 0.547 (0.429–0.662) | 0.402 (0.328–0.473) | 0.494 (0.379–0.609) | 0.595 (0.484–0.699) |
| CPTAC-PDA: stage | 68 | 0.405 (0.298–0.529) | 0.507 (0.375–0.646) | 0.443 (0.322–0.576) | 0.532 (0.398–0.665) |
| lung histology (LUAD vs LUSC) | 104 | 0.646 (0.542–0.747) | 0.552 (0.475–0.630) | 0.602 (0.501–0.696) | 0.587 (0.473–0.693) |
| LIDC-IDRI: primary vs metastatic | 94 | 0.414 (0.358–0.472) | 0.634 (0.519–0.746) | 0.622 (0.510–0.735) | 0.810 (0.715–0.887)[a] |
| LIDC-IDRI: benign vs malignant | 130 | 0.388 (0.315–0.468) | 0.508 (0.407–0.603) | 0.431 (0.337–0.522) | 0.542 (0.455–0.626) |
| TCGA-LIHC: grade | 75 | 0.370 (0.312–0.427) | 0.592 (0.457–0.732) | 0.576 (0.445–0.712) | 0.547 (0.404–0.691) |
| TCGA-BLCA: stage | 107 | 0.480 (0.383–0.576) | 0.376 (0.322–0.430) | 0.388 (0.306–0.469) | 0.516 (0.408–0.620) |
| TCGA-KIRC: stage | 236 | 0.551 (0.477–0.629) | 0.603 (0.526–0.674) | 0.619 (0.541–0.687) | 0.585 (0.510–0.654) |
| NSCLC Radiogenomics: histology | 199 | 0.564 (0.466–0.665) | 0.668 (0.568–0.762) | 0.654 (0.556–0.748) | 0.531 (0.432–0.622) |
| PROSTATEx: clinically significant | 204 | – | – | – | 0.591 (0.505–0.671) |
| NSCLC Radiogenomics: EGFR mutation | 166 | 0.532 (0.449–0.615) | 0.703 (0.612–0.793)[a] | 0.694 (0.5999–0.785) | 0.606 (0.515–0.696) |

| Task | Patients | Scan length | Reconstruction diameter | Scan length and reconstruction diameter | Sex and age |
| --- | --- | --- | --- | --- | --- |
| TCGA-LIHC: stage | 73 | 0.438 (0.329–0.551) | 0.547 (0.404–0.687) | 0.520 (0.382–0.654) | 0.376 (0.273–0.481) |
| UPENN-GBM: MGMT methylation | 262 | – | – | – | 0.548 (0.484–0.616) |
| Duke-Breast-Cancer-MRI: PR status | 922 | – | – | – | 0.695 (0.658–0.733)[a] |
| TCGA-KIRC: grade | 236 | 0.548 (0.473–0.622) | 0.549 (0.472–0.625) | 0.567 (0.493–0.641) | 0.555 (0.482–0.620) |
| Duke-Breast-Cancer-MRI: molecular subtype | 922 | – | – | – | 0.706 (0.681–0.730)[a] |
| Duke-Breast-Cancer-MRI: ER status | 922 | – | – | – | 0.812 (0.777–0.845)[a] |
| Duke-Breast-Cancer-MRI: HER2 status | 922 | – | – | – | 0.647 (0.602–0.692)[a] |
| TCGA-UCEC: grade | 64 | 0.448 (0.346–0.547) | 0.583 (0.442–0.724) | 0.539 (0.408–0.673) | 0.419 (0.341–0.495) |
| HCC-TACE-Seg: stage | 105 | 0.430 (0.352–0.516) | 0.380 (0.334–0.425) | 0.366 (0.296–0.436) | 0.500 (0.454–0.549) |
| CPTAC-CCRCC: grade | 63 | 0.369 (0.300–0.435) | 0.607 (0.448–0.761) | 0.543 (0.391–0.690) | 0.418 (0.303–0.541) |
| NSCLC Radiogenomics: KRAS mutation | 165 | 0.440 (0.373–0.507) | 0.499 (0.409–0.585) | 0.394 (0.322–0.467) | 0.447 (0.354–0.536) |
| CPTAC-CCRCC: stage | 64 | 0.537 (0.389–0.678) | 0.440 (0.331–0.548) | 0.471 (0.349–0.595) | 0.424 (0.313–0.540) |
| TCGA-BRCA: stage | 137 | – | – | – | 0.477 (0.367–0.582) |
| CPTAC-UCEC: grade | 69 | 0.465 (0.331–0.596) | 0.630 (0.490–0.762) | 0.608 (0.467–0.744) | 0.399 (0.294–0.505) |
| CPTAC-PDA: grade | 71 | 0.403 (0.307–0.509) | 0.375 (0.297–0.454) | 0.325 (0.238–0.427) | 0.377 (0.273–0.496) |

Scan length along the body axis and reconstruction diameter from the DICOM headers of the embedded scans (19 CT tasks); sex and age from the study records (26 tasks), missing values imputed inside the training folds with an indicator. [a] Flagged as in the screen (lower bound $\geq 0.60$ and $q < 0.05$, Benjamini–Hochberg within each baseline over its tasks). –, MRI task

**Table S12** (f) Background-only probe minus each baseline in the four flagged tasks (R11; paired bootstrap)

| Task | Encoder | Background-only AUC | Minus scan length | Minus reconstruction diameter | Minus both | Minus sex and age |
| --- | --- | --- | --- | --- | --- | --- |
| renal subtype (KIRC vs KIRP) | CT-FM | 0.617 | +0.071 (−0.085 to +0.217) | +0.215 (+0.100 to +0.332) | +0.123 (−0.037 to +0.273) | +0.023 (−0.093 to +0.138) |
| renal subtype (KIRC vs KIRP) | Merlin | 0.624 | +0.077 (−0.067 to +0.226) | +0.222 (+0.077 to +0.367) | +0.130 (−0.034 to +0.296) | +0.029 (−0.140 to +0.199) |
| CPTAC-PDA: stage | CT-FM | 0.563 | +0.158 (−0.018 to +0.318) | +0.057 (−0.129 to +0.226) | +0.120 (−0.066 to +0.280) | +0.031 (−0.167 to +0.221) |
| CPTAC-PDA: stage | Merlin | 0.509 | +0.104 (−0.083 to +0.290) | +0.002 (−0.194 to +0.197) | +0.066 (−0.118 to +0.248) | −0.023 (−0.203 to +0.150) |
| lung histology (LUAD vs LUSC) | CT-FM | 0.696 | +0.050 (−0.066 to +0.168) | +0.144 (+0.038 to +0.248) | +0.094 (−0.022 to +0.215) | +0.109 (−0.032 to +0.245) |
| lung histology (LUAD vs LUSC) | Merlin | 0.821 | +0.175 (+0.069 to +0.285) | +0.269 (+0.177 to +0.358) | +0.219 (+0.110 to +0.331) | +0.234 (+0.110 to +0.358) |
| LIDC-IDRI: primary vs metastatic | CT-FM | 0.719 | +0.305 (+0.183 to +0.416) | +0.085 (−0.038 to +0.203) | +0.097 (−0.027 to +0.220) | −0.091 (−0.188 to +0.006) |
| LIDC-IDRI: primary vs metastatic | Merlin | 0.726 | +0.312 (+0.190 to +0.432) | +0.092 (−0.036 to +0.222) | +0.104 (−0.034 to +0.238) | −0.083 (−0.186 to +0.017) |

Difference in AUC (95% CI) on the same patients and splits

**Table S12** (g) Sex-and-age baseline split into missingness and recorded values (R11b; added after the R11 result)

| Task | Missing sex and age by class | Missingness indicators alone: AUC (95% CI) | Sex and age, patients with both recorded: n, AUC (95% CI) |
| --- | --- | --- | --- |
| renal subtype (KIRC vs KIRP) | TCGA-KIRC: sex 0, age 4 of 236; TCGA-KIRP: sex 0, age 0 of 23 | 0.486 (0.445–0.523); P 0.402 | 255: 0.578 (0.472–0.674); P 0.232 |
| CPTAC-PDA: stage | early (I-II): sex 0, age 4 of 47; late (III-IV): sex 1, age 1 of 21 | 0.494 (0.398–0.583); P 0.828 | 63: 0.522 (0.382–0.656); P 0.400 |

| Task | Missing sex and age by class | Missingness indicators alone: AUC (95% CI) | Sex and age, patients with both recorded: n, AUC (95% CI) |
|---|---|---|---|
| lung histology (LUAD vs LUSC) | TCGA-LUAD: sex 0, age 2 of 67; TCGA-LUSC: sex 0, age 0 of 37 | 0.484 (0.431–0.540); P 0.071 | 102: 0.559 (0.448–0.665); P 0.081 |
| LIDC-IDRI: primary vs metastatic | metastatic: sex 0, age 1 of 51; primary lung cancer: sex 11, age 25 of 43 | 0.744 (0.650–0.831); P 0.001 | 68: 0.618 (0.472–0.756); P 0.053 |

Descriptive and post hoc; not among the checks fixed before they were run

**Table S12** (h) Main-series rule (R10): the metadata screen of the four flagged tasks with two other series rules

| Task | Series rule | Patients whose series changed | AUC (95% CI) | P | q, 4 tasks | Flag holds | Median image count by class | Median parsed thickness, mm, by class |
|---|---|---|---|---|---|---|---|---|
| renal subtype (KIRC vs KIRP) | most images (original rule, run with the tool) | 0 of 259 | 0.846 (0.759–0.921) | 0.001 | 0.001 | yes | 133 / 107 | 5 / 5 |
| CPTAC-PDA: stage | most images (original rule, run with the tool) | 0 of 68 | 0.843 (0.737–0.926) | 0.001 | 0.001 | yes | 194 / 391 | 2.5 / 1.75 |
| lung histology (LUAD vs LUSC) | most images (original rule, run with the tool) | 0 of 104 | 0.827 (0.745–0.901) | 0.001 | 0.001 | yes | 62 / 126 | 5 / 5 |
| LIDC-IDRI: primary vs metastatic | most images (original rule, run with the tool) | 0 of 94 | 0.790 (0.695–0.875) | 0.001 | 0.001 | yes | 144 / 260 | 5 / 5 |
| renal subtype (KIRC vs KIRP) | fewest images | 212 of 259 | 0.880 (0.806–0.937) | 0.001 | 0.001 | yes | 56.5 / 58 | 5 / 5 |
| CPTAC-PDA: stage | fewest images | 58 of 68 | 0.774 (0.656–0.879) | 0.010 | 0.010 | yes | 38 / 81 | 3 / 5 |
| lung histology (LUAD vs LUSC) | fewest images | 63 of 104 | 0.830 (0.750–0.899) | 0.001 | 0.001 | yes | 52 / 70 | 5 / 5 |
| LIDC-IDRI: primary vs metastatic | fewest images | 0 of 94 | 0.790 (0.695–0.875) | 0.001 | 0.001 | yes | 144 / 260 | 5 / 5 |
| renal subtype (KIRC vs KIRP) | nearest 5 mm | 11 of 259 | 0.839 (0.746–0.919) | 0.001 | 0.001 | yes | 133 / 107 | 5 / 5 |
| CPTAC-PDA: stage | nearest 5 mm | 12 of 68 | 0.827 (0.714–0.918) | 0.001 | 0.001 | yes | 171 / 256 | 3 / 5 |
| lung histology (LUAD vs LUSC) | nearest 5 mm | 0 of 104 | 0.827 (0.745–0.901) | 0.001 | 0.001 | yes | 62 / 126 | 5 / 5 |
| LIDC-IDRI: primary vs metastatic | nearest 5 mm | 0 of 94 | 0.790 (0.695–0.875) | 0.001 | 0.001 | yes | 144 / 260 | 5 / 5 |

The tool's code with only the choice within the study replaced. Fewest images: the eligible series with the fewest images (at least 10); nearest 5 mm: the series whose thickness parsed from its description is closest to 5 mm, else the original. Values by class are in the order of the class names in the task. Flag holds: lower bound $\geq 0.60$ and $q < 0.05$. With the original rule the tool reproduced Table S15 except for CPTAC-PDA stage (0.843 against 0.840 from notebook 03), so the rules are compared within the tool

**Table S12** (i) Kernel decoding within vendor (R13; label-free)

| Scans | Kernels with $\geq$ 20 scans | Encoder | Input | AUC (95% CI) | Within collection | Shuffled |
|---|---|---|---|---|---|---|
| pooled | 11 (1068 scans, 13 collections) | CT-FM | full image | 0.944 (0.934–0.954) | 0.927 | 0.509 |
| pooled | 11 (1068 scans, 13 collections) | CT-FM | background only | 0.944 (0.934–0.953) | 0.929 | 0.499 |
| pooled | 11 (1068 scans, 13 collections) | CT-FM | silhouette | 0.786 (0.766–0.805) | 0.708 | 0.525 |
| pooled | 11 (1068 scans, 13 collections) | Merlin | full image | 0.890 (0.875–0.904) | 0.853 | 0.500 |
| pooled | 11 (1068 scans, 13 collections) | Merlin | background only | 0.919 (0.904–0.931) | 0.905 | 0.520 |
| pooled | 11 (1068 scans, 13 collections) | Merlin | silhouette | 0.756 (0.736–0.776) | 0.690 | 0.500 |
| within GE | 4 (650 scans, 13 collections) | CT-FM | full image | 0.921 (0.896–0.945) | 0.907 | 0.505 |
| within GE | 4 (650 scans, 13 collections) | CT-FM | background only | 0.901 (0.873–0.926) | 0.885 | 0.454 |
| within GE | 4 (650 scans, 13 collections) | CT-FM | silhouette | 0.730 (0.690–0.769) | 0.642 | 0.463 |
| within GE | 4 (650 scans, 13 collections) | Merlin | full image | 0.876 (0.844–0.909) | 0.832 | 0.530 |

| Scans | Kernels with ≥ 20 scans | Encoder | Input | AUC (95% CI) | Within collection | Shuffled |
| --- | --- | --- | --- | --- | --- | --- |
| within GE | 4 (650 scans, 13 collections) | Merlin | background only | 0.915 (0.890–0.941) | 0.925 | 0.515 |
| within GE | 4 (650 scans, 13 collections) | Merlin | silhouette | 0.764 (0.732–0.799) | 0.677 | 0.511 |
| within PHILIPS | fewer than two kernels with ≥ 20 scans (73 scans) | – | – | – | – | – |
| within PNMS | fewer than two kernels with ≥ 20 scans (1 scan) | – | – | – | – | – |
| within SIEMENS | 5 (218 scans, 11 collections) | CT-FM | full image | 0.834 (0.798–0.868) | 0.756 | 0.500 |
| within SIEMENS | 5 (218 scans, 11 collections) | CT-FM | background only | 0.807 (0.770–0.844) | 0.716 | 0.485 |
| within SIEMENS | 5 (218 scans, 11 collections) | CT-FM | silhouette | 0.742 (0.703–0.780) | 0.627 | 0.516 |
| within SIEMENS | 5 (218 scans, 11 collections) | Merlin | full image | 0.749 (0.710–0.787) | 0.654 | 0.428 |
| within SIEMENS | 5 (218 scans, 11 collections) | Merlin | background only | 0.786 (0.752–0.819) | 0.700 | 0.519 |
| within SIEMENS | 5 (218 scans, 11 collections) | Merlin | silhouette | 0.631 (0.591–0.674) | 0.494 | 0.457 |
| within TOSHIBA | fewer than two kernels with ≥ 20 scans (29 scans) | – | – | – | – | – |

Macro one-versus-rest AUC of a logistic probe on the embeddings (notebook 07's code). Pooled: the 1068 scans with a known kernel, as in Fig. S3; the recomputed values agree with notebook 07's within 0.001

**Table S12** (j) Planning record (R16): when each analysis was planned and which results had been seen

| Analysis | Plan section | Planned (local date) | Real-label run started (UTC) | Results seen when planned | Label in the article |
| --- | --- | --- | --- | --- | --- |
| Notebook 03: metadata screen of the 26 tasks | 7a, 7b | 28 Oct 2026 | 2026-10-28T16:27:39Z | none (code tested on shuffled labels only) | primary |
| Notebook 04: checks of the metadata flags (sites, language, words) | 7c | 29 Oct 2026 | 2026-10-28T19:04:36Z | notebook 03 | post hoc |
| Notebook 05: image probes of the four flagged tasks, acquisition swap | 7d | 29 Oct 2026 | 2026-10-29T04:57:15Z | notebooks 03–04 (no image result) | prespecified |
| Literature review (RQ5): search and screening | 7e | 29 Oct 2026 | no run record | notebooks 03–04 (searches run 29 Oct 2026; no run record) | prespecified protocol; rubric clarified after the first ratings |
| Notebook 06: within-group, held-out, silhouette and header checks of the image probes | 7f | 29 Oct 2026 | 2026-10-29T14:04:31Z | notebooks 03–05 | post hoc |
| Notebook 07: screen validation over 19 CT tasks (A); acquisition decoding (C) | 7g | 29 Oct 2026 | 2026-10-29T18:25:18Z | notebooks 03–05 (notebook 06 running) | planned after the first results |
| Notebook 08: external transfer (B) | 7g; details settled 30 Oct 2026 | 29 Oct 2026 | 2026-10-30T10:19:13Z | notebooks 03–05 when planned; 03–07 when its details were settled | planned after the first results |
| Notebook 09: why the TCGA lung models transfer to CPTAC lung | 7h | 30 Oct 2026 | 2026-10-30T14:38:52Z | notebooks 03–08 | post hoc |
| Notebook 10: robustness of the screen validation | 7i | 31 Oct 2026 (proposed 30 Oct) | 2026-10-30T16:37:16Z | the per-task AUCs it reuses (notebooks 03–07) | post hoc sensitivity |
| Notebook 11: two added independent lung cohorts | 7j (amendment A.9, 4 Nov 2026) | 3 Nov 2026 | 2026-11-03T16:31:30Z | notebooks 03–10 | planned after the first results; reading rule fixed |
| Notebook 11, step A.7: metadata screen of the two new tasks | 7j, item 7 | 4 Nov 2026 | 2026-11-03T18:55:04Z | notebooks 03–11 (stated in the plan) | post hoc |
| Checks R1–R8b | script headers (not in the plan) | 4 Nov 2026 | no run record | all of notebooks 03–11 (no run record) | post hoc |
| Check R9: sex and age by class | script header | 5 Nov 2026 | no run record | all of notebooks 03–11 and R1–R8b | post hoc |
| Checks R10–R16 | 7k (committed before R10 started) | 6 Nov 2026 | 2026-11-06T03:39:23Z | all of the above | post hoc |
| Check R30: refitted external transfer | 7s (written before the run, not committed before it) | 28 Nov 2026 | 2026-11-28T14:10:17Z | all earlier results, R17–R29 included | post hoc |

From the dated analysis plan and the run records only. Plan dates are local calendar dates (UTC+8) and run records are in UTC, so a run that started late in the UTC day falls on the next local date. This applies to notebooks 04 and 10. The authors' repository history starts on 5 November 2026, and the plan section for R10–R16 was committed there before they were run. The public repository's history begins on 7 November 2026 (local time; 6 November UTC) and shows plan sections 7o, 7p, 7q and 7r each committed before the commit holding the results they specify (notebooks 12 and 13; checks R22–R24, R25–R27 and R28–R29)

**Table S12** (k) Sex and the transfer of the TCGA lung probes (R18): CPTAC lung and NSCLC Radiogenomics

| Cohort | Encoder | Input | Patients with sex | Male, adenocarcinoma / squamous | Sex alone, AUC (95% CI) | Probe AUC, same patients | Probe AUC, men (adeno/squamous) | Probe AUC, women (adeno/squamous) | Within-sex AUC (95% CI) | Reading (rule fixed in advance) |
|---|---|---|---|---|---|---|---|---|---|---|
| CPTAC lung | CT-FM | background only | 72 | 61% / 69% | 0.542 (0.431–0.647) | 0.674 | 0.640 (0.481–0.804) (22/25) | 0.701 (0.473–0.895) (14/11) | 0.653 (0.509–0.786) | sex not a sufficient explanation |
| CPTAC lung | CT-FM | full image | 72 | 61% / 69% | 0.542 (0.431–0.647) | 0.501 | 0.424 (0.261–0.600) (22/25) | 0.643 (0.410–0.846) (14/11) | 0.472 (0.328–0.621) | – |
| CPTAC lung | CT-FM | silhouette | 72 | 61% / 69% | 0.542 (0.431–0.647) | 0.636 | 0.605 (0.433–0.774) (22/25) | 0.688 (0.449–0.889) (14/11) | 0.624 (0.483–0.758) | – |
| CPTAC lung | Merlin | background only | 72 | 61% / 69% | 0.542 (0.431–0.647) | 0.738 | 0.782 (0.635–0.909) (22/25) | 0.643 (0.375–0.878) (14/11) | 0.751 (0.627–0.870) | sex not a sufficient explanation |
| CPTAC lung | Merlin | full image | 72 | 61% / 69% | 0.542 (0.431–0.647) | 0.697 | 0.682 (0.522–0.825) (22/25) | 0.695 (0.461–0.900) (14/11) | 0.685 (0.554–0.808) | sex not a sufficient explanation |
| CPTAC lung | Merlin | silhouette | 72 | 61% / 69% | 0.542 (0.431–0.647) | 0.681 | 0.673 (0.509–0.818) (22/25) | 0.669 (0.413–0.893) (14/11) | 0.672 (0.539–0.797) | – |
| NSCLC Radiogenomics | CT-FM | background only | 185 | 58% / 79% | 0.608 (0.524–0.688) | 0.486 | 0.445 (0.322–0.570) (90/23) | 0.598 (0.337–0.850) (66/6) | 0.470 (0.360–0.585) | – |
| NSCLC Radiogenomics | CT-FM | full image | 185 | 58% / 79% | 0.608 (0.524–0.688) | 0.346 | 0.313 (0.194–0.435) (90/23) | 0.424 (0.182–0.691) (66/6) | 0.330 (0.224–0.444) | – |
| NSCLC Radiogenomics | CT-FM | silhouette | 185 | 58% / 79% | 0.608 (0.524–0.688) | 0.493 | 0.457 (0.322–0.588) (90/23) | 0.649 (0.471–0.811) (66/6) | 0.488 (0.376–0.604) | – |
| NSCLC Radiogenomics | Merlin | background only | 185 | 58% / 79% | 0.608 (0.524–0.688) | 0.460 | 0.483 (0.357–0.607) (90/23) | 0.404 (0.104–0.735) (66/6) | 0.470 (0.361–0.589) | – |
| NSCLC Radiogenomics | Merlin | full image | 185 | 58% / 79% | 0.608 (0.524–0.688) | 0.453 | 0.399 (0.272–0.531) (90/23) | 0.742 (0.512–0.928) (66/6) | 0.454 (0.339–0.587) | – |
| NSCLC Radiogenomics | Merlin | silhouette | 185 | 58% / 79% | 0.608 (0.524–0.688) | 0.443 | 0.443 (0.312–0.569) (90/23) | 0.460 (0.253–0.664) (66/6) | 0.445 (0.339–0.553) | – |

Scores of the fixed TCGA probes, as in Table S18; sex from the study records of the TCIA interface (as in Table S11). Within-sex AUC: the share of squamous–adenocarcinoma pairs of the same sex that the score orders correctly. The reading applies to the three probes with unstratified CIs above 0.50 in CPTAC lung (Table S18)

**Table S12** (l) Crossed assembly of external test sets (R17): the background-only TCGA lung probes, unchanged, on test sets whose adenocarcinomas and squamous cell carcinomas come from the same or from different cohorts

| Set | Adenocarcinomas from | Squamous cell carcinomas from | Patients (adeno/squamous) | Encoder | External AUC (95% CI) | CI-only reading under the original rule |
|---|---|---|---|---|---|---|
| natural | CPTAC lung | CPTAC lung | 37/36 | CT-FM | 0.677 (0.553–0.796) | CI above 0.50 |
| natural | NSCLC Radiogenomics | NSCLC Radiogenomics | 166/33 | CT-FM | 0.493 (0.392–0.595) | CI includes 0.50 |
| natural | NSCLC-Radiomics | NSCLC-Radiomics | 51/152 | CT-FM | 0.539 (0.441–0.636) | CI includes 0.50 |
| natural | Lung-PET-CT-Dx | Lung-PET-CT-Dx | 251/61 | CT-FM | 0.558 (0.470–0.639) | CI includes 0.50 |
| crossed | CPTAC lung | NSCLC Radiogenomics | 37/33 | CT-FM | 0.547 (0.408–0.686) | CI includes 0.50 |
| crossed | CPTAC lung | NSCLC-Radiomics | 37/152 | CT-FM | 0.745 (0.663–0.820) | CI above 0.50 |
| crossed | CPTAC lung | Lung-PET-CT-Dx | 37/61 | CT-FM | 0.709 (0.606–0.811) | CI above 0.50 |
| crossed | NSCLC Radiogenomics | CPTAC lung | 166/36 | CT-FM | 0.621 (0.525–0.715) | CI above 0.50 |
| crossed | NSCLC Radiogenomics | NSCLC-Radiomics | 166/152 | CT-FM | 0.702 (0.645–0.760) | CI above 0.50 |
| crossed | NSCLC Radiogenomics | Lung-PET-CT-Dx | 166/61 | CT-FM | 0.661 (0.574–0.744) | CI above 0.50 |
| crossed | NSCLC-Radiomics | CPTAC lung | 51/36 | CT-FM | 0.442 (0.322–0.563) | CI includes 0.50 |

| Set | Adenocarcinomas from | Squamous cell carcinomas from | Patients (adeno/squamous) | Encoder | External AUC (95% CI) | CI-only reading under the original rule |
|---|---|---|---|---|---|---|
| crossed | NSCLC-Radiomics | NSCLC Radiogenomics | 51/33 | CT-FM | 0.344 (0.230–0.464) | CI below 0.50 |
| crossed | NSCLC-Radiomics | Lung-PET-CT-Dx | 51/61 | CT-FM | 0.500 (0.391–0.615) | CI includes 0.50 |
| crossed | Lung-PET-CT-Dx | CPTAC lung | 251/36 | CT-FM | 0.493 (0.400–0.585) | CI includes 0.50 |
| crossed | Lung-PET-CT-Dx | NSCLC Radiogenomics | 251/33 | CT-FM | 0.374 (0.281–0.473) | CI below 0.50 |
| crossed | Lung-PET-CT-Dx | NSCLC-Radiomics | 251/152 | CT-FM | 0.601 (0.540–0.659) | CI above 0.50 |
| natural | CPTAC lung | CPTAC lung | 37/36 | Merlin | 0.739 (0.610–0.855) | CI above 0.50 |
| natural | NSCLC Radiogenomics | NSCLC Radiogenomics | 166/33 | Merlin | 0.439 (0.338–0.547) | CI includes 0.50 |
| natural | NSCLC-Radiomics | NSCLC-Radiomics | 51/152 | Merlin | 0.498 (0.398–0.597) | CI includes 0.50 |
| natural | Lung-PET-CT-Dx | Lung-PET-CT-Dx | 251/61 | Merlin | 0.457 (0.381–0.533) | CI includes 0.50 |
| crossed | CPTAC lung | NSCLC Radiogenomics | 37/33 | Merlin | 0.537 (0.398–0.677) | CI includes 0.50 |
| crossed | CPTAC lung | NSCLC-Radiomics | 37/152 | Merlin | 0.740 (0.660–0.820) | CI above 0.50 |
| crossed | CPTAC lung | Lung-PET-CT-Dx | 37/61 | Merlin | 0.516 (0.392–0.638) | CI includes 0.50 |
| crossed | NSCLC Radiogenomics | CPTAC lung | 166/36 | Merlin | 0.667 (0.544–0.773) | CI above 0.50 |
| crossed | NSCLC Radiogenomics | NSCLC-Radiomics | 166/152 | Merlin | 0.666 (0.607–0.725) | CI above 0.50 |
| crossed | NSCLC Radiogenomics | Lung-PET-CT-Dx | 166/61 | Merlin | 0.433 (0.351–0.521) | CI includes 0.50 |
| crossed | NSCLC-Radiomics | CPTAC lung | 51/36 | Merlin | 0.514 (0.394–0.641) | CI includes 0.50 |
| crossed | NSCLC-Radiomics | NSCLC Radiogenomics | 51/33 | Merlin | 0.288 (0.180–0.401) | CI below 0.50 |
| crossed | NSCLC-Radiomics | Lung-PET-CT-Dx | 51/61 | Merlin | 0.301 (0.204–0.410) | CI below 0.50 |
| crossed | Lung-PET-CT-Dx | CPTAC lung | 251/36 | Merlin | 0.685 (0.569–0.793) | CI above 0.50 |
| crossed | Lung-PET-CT-Dx | NSCLC Radiogenomics | 251/33 | Merlin | 0.459 (0.353–0.558) | CI includes 0.50 |
| crossed | Lung-PET-CT-Dx | NSCLC-Radiomics | 251/152 | Merlin | 0.684 (0.625–0.739) | CI above 0.50 |

The same fixed model scores every patient, so a crossed set differs from a natural cohort only in where each class was drawn from; this describes test-set assembly, not the mechanism of the probe. Natural-cohort AUCs equal Table S18. With the labels permuted within each cohort (rehearsal), crossed sets gave 0.331–0.720. Full image and silhouette: results/13_transfer_checks/real/r17_crossed_assembly.csv

**Table S12** (m) Contributing country and the transfer of the TCGA lung probes to CPTAC lung (R19)

| Encoder | Input | Patients | Probe AUC | Country alone, AUC (95% CI) | Within-country AUC (95% CI) | Same-country pairs | Reading (rule fixed in advance) |
|---|---|---|---|---|---|---|---|
| CT-FM | background only | 73 | 0.677 | 0.666 (0.535–0.785) | 0.652 (0.490–0.807) | 256 | inconclusive |
| CT-FM | full image | 73 | 0.507 | 0.666 (0.535–0.785) | 0.496 (0.318–0.664) | 256 | – |
| CT-FM | silhouette | 73 | 0.637 | 0.666 (0.535–0.785) | 0.508 (0.339–0.679) | 256 | – |
| Merlin | background only | 73 | 0.739 | 0.666 (0.535–0.785) | 0.660 (0.460–0.841) | 256 | inconclusive |
| Merlin | full image | 73 | 0.695 | 0.666 (0.535–0.785) | 0.703 (0.530–0.855) | 256 | not explained by contributing country |
| Merlin | silhouette | 73 | 0.676 | 0.666 (0.535–0.785) | 0.602 (0.403–0.785) | 256 | – |

Country of birth from the Genomic Data Commons (no contributing institution is recorded for CPTAC); patients without a recorded country form their own group. CPTAC lung by country: Jamaica: 1 adenocarcinoma, 0 squamous; Mexico: 2 adenocarcinoma, 0 squamous; Poland: 10 adenocarcinoma, 13 squamous; Russia: 0 adenocarcinoma, 1 squamous; Ukraine: 5 adenocarcinoma, 4 squamous; United States: 16 adenocarcinoma, 4 squamous; not recorded: 3 adenocarcinoma, 14 squamous. Country alone: leave-one-out share of squamous cell carcinoma per country. The reading applies to the three probes with unstratified CIs above 0.50 (Table S18)

**Table S12** (n) Positive control of the metadata screen (R20): detection of planted acquisition–label associations by oracle AUC and task size

| Patients per task | Oracle AUC | Tasks | Flagged | Detection (95% CI) |
|---|---|---|---|---|
| 100 | <0.55 | 213 | 1 | 0% (0–3%) |
| 100 | 0.55-0.60 | 159 | 0 | 0% (0–2%) |
| 100 | 0.60-0.65 | 147 | 2 | 1% (0–5%) |
| 100 | 0.65-0.70 | 134 | 11 | 8% (5–14%) |
| 100 | 0.70-0.75 | 111 | 38 | 34% (26–43%) |
| 100 | 0.75-0.80 | 42 | 27 | 64% (49–77%) |
| 100 | >=0.80 | 34 | 33 | 97% (85–99%) |
| 250 | <0.55 | 192 | 0 | 0% (0–2%) |
| 250 | 0.55-0.60 | 182 | 0 | 0% (0–2%) |

| Patients per task | Oracle AUC | Tasks | Flagged | Detection (95% CI) |
| --- | --- | --- | --- | --- |
| 250 | 0.60-0.65 | 146 | 2 | 1% (0–5%) |
| 250 | 0.65-0.70 | 142 | 44 | 31% (24–39%) |
| 250 | 0.70-0.75 | 102 | 81 | 79% (71–86%) |
| 250 | 0.75-0.80 | 55 | 54 | 98% (90–100%) |
| 250 | >=0.80 | 21 | 21 | 100% (85–100%) |

Synthetic labels tied to one acquisition group of the real label cards of LIDC-IDRI (CT) and Duke-Breast-Cancer-MRI (MRI): LIDC-IDRI: vendor = GE; LIDC-IDRI: image count > 206; LIDC-IDRI: description word "ct"; Duke-Breast-Cancer-MRI: vendor = GE; Duke-Breast-Cancer-MRI: image count > 174; Duke-Breast-Cancer-MRI: description word "dyn". Odds ratios 1–15, 20 tasks per setting, 1680 tasks; the open tool run unchanged. Without an association (odds ratio 1): 1 of 240 tasks flagged (upper 95% bound 2.3%). Oracle AUC at 80% detection (logistic fit): 100 patients 0.788; 250 patients 0.716. Oracle AUC: the AUC of the acquisition group alone in each task; detection CIs are Wilson intervals

**Table S12** (o) Mask coverage and body area by class in the four flagged tasks (R21)

| Task | Quantity | Scans | First class, median (IQR) | Second class, median (IQR) | AUC, second class higher (95% CI) | q | Reading |
| --- | --- | --- | --- | --- | --- | --- | --- |
| renal subtype (KIRC vs KIRP) | share of volume inside the mask | 259 | TCGA-KIRC: 0.524 (0.470–0.571) | TCGA-KIRP: 0.558 (0.482–0.622) | 0.602 (0.460–0.741) | 0.604 | no detectable difference |
| renal subtype (KIRC vs KIRP) | mean body area, $cm^2$ | 259 | TCGA-KIRC: 796 (677–921) | TCGA-KIRP: 803 (720–886) | 0.505 (0.390–0.624) | 0.937 | no detectable difference |
| CPTAC-PDA: stage | share of volume inside the mask | 68 | early (I-II): 0.527 (0.465–0.576) | late (III-IV): 0.499 (0.443–0.559) | 0.421 (0.262–0.582) | 0.869 | no detectable difference |
| CPTAC-PDA: stage | mean body area, $cm^2$ | 68 | early (I-II): 694 (624–803) | late (III-IV): 672 (647–746) | 0.506 (0.365–0.645) | 0.937 | no detectable difference |
| lung histology (LUAD vs LUSC) | share of volume inside the mask | 104 | TCGA-LUAD: 0.570 (0.488–0.652) | TCGA-LUSC: 0.567 (0.458–0.646) | 0.468 (0.349–0.595) | 0.937 | no detectable difference |
| lung histology (LUAD vs LUSC) | mean body area, $cm^2$ | 104 | TCGA-LUAD: 633 (554–715) | TCGA-LUSC: 636 (531–777) | 0.516 (0.394–0.639) | 0.937 | no detectable difference |
| LIDC-IDRI: primary vs metastatic | share of volume inside the mask | 94 | metastatic: 0.503 (0.459–0.556) | primary lung cancer: 0.556 (0.496–0.620) | 0.681 (0.570–0.782) | 0.008 | differs by class |
| LIDC-IDRI: primary vs metastatic | mean body area, $cm^2$ | 94 | metastatic: 674 (592–820) | primary lung cancer: 682 (596–778) | 0.472 (0.352–0.595) | 0.937 | no detectable difference |

From the saved preparation records of notebook 05. q: Benjamini–Hochberg over the 8 tests, from bootstrap P values

#### 6. Checks on the experiments of Step 4 (post hoc)

Checks R22–R24 were written into section 7p of the analysis plan on 13 November 2026, after every earlier result had been seen and before they were computed. They use only saved embeddings, scores and predictions; their methods are in the supplementary methods (section 7). Files: results/15_source_checks of the analysis repository.

**Table S14** (a) Differences with 95% confidence intervals (R22)

| Comparison | Encoder | Patients | First AUC | Second AUC | Difference (95% CI) | Reading |
|---|---|---|---|---|---|---|
| (a) background only minus background only with habitus removed | CT-FM | 73 | 0.677 | 0.560 | 0.117 (0.003–0.243) | shown |
| (b) background only: native minus harmonized geometry | CT-FM | 73 | 0.677 | 0.606 | 0.071 (−0.077 to 0.223) | not shown |
| (b) full image: native minus harmonized geometry | CT-FM | 73 | 0.507 | 0.529 | −0.022 (−0.173 to 0.125) | not shown |
| (c) background only minus tumour only | CT-FM | 96 | 0.680 | 0.574 | 0.107 (−0.013 to 0.222) | not shown |
| (c) background only minus lungs only | CT-FM | 104 | 0.696 | 0.699 | −0.003 (−0.135 to 0.123) | not shown |
| (d) background only minus full image | CT-FM | 104 | 0.696 | 0.595 | 0.101 (0.026–0.184) | shown |
| (a) background only minus background only with habitus removed | Merlin | 73 | 0.739 | 0.650 | 0.089 (0.027–0.160) | shown |
| (b) background only: native minus harmonized geometry | Merlin | 73 | 0.739 | 0.667 | 0.073 (−0.036 to 0.191) | not shown |
| (b) full image: native minus harmonized geometry | Merlin | 73 | 0.695 | 0.715 | −0.020 (−0.182 to 0.136) | not shown |
| (c) background only minus tumour only | Merlin | 96 | 0.814 | 0.562 | 0.251 (0.128–0.380) | shown |
| (c) background only minus lungs only | Merlin | 104 | 0.821 | 0.581 | 0.241 (0.121–0.362) | shown |
| (d) background only minus full image | Merlin | 104 | 0.821 | 0.763 | 0.058 (−0.027 to 0.139) | not shown |
| (e) full image: CPTAC lung minus NSCLC Radiogenomics | CT-FM | 272 | 0.507 | 0.366 | 0.141 (−0.029 to 0.307) | not shown |
| (e) full image: CPTAC lung minus NSCLC-Radiomics | CT-FM | 276 | 0.507 | 0.542 | −0.036 (−0.204 to 0.127) | not shown |
| (e) full image: CPTAC lung minus Lung-PET-CT-Dx | CT-FM | 385 | 0.507 | 0.553 | −0.047 (−0.207 to 0.113) | not shown |
| (e) background only: CPTAC lung minus NSCLC Radiogenomics | CT-FM | 272 | 0.677 | 0.493 | 0.184 (0.019–0.343) | shown |
| (e) background only: CPTAC lung minus NSCLC-Radiomics | CT-FM | 276 | 0.677 | 0.539 | 0.138 (−0.014 to 0.288) | not shown |
| (e) background only: CPTAC lung minus Lung-PET-CT-Dx | CT-FM | 385 | 0.677 | 0.558 | 0.119 (−0.032 to 0.262) | not shown |
| (e) full image: CPTAC lung minus NSCLC Radiogenomics | Merlin | 272 | 0.695 | 0.480 | 0.215 (0.046–0.382) | shown |
| (e) full image: CPTAC lung minus NSCLC-Radiomics | Merlin | 276 | 0.695 | 0.469 | 0.226 (0.072–0.372) | shown |
| (e) full image: CPTAC lung minus Lung-PET-CT-Dx | Merlin | 385 | 0.695 | 0.555 | 0.140 (−0.005 to 0.289) | not shown |
| (e) background only: CPTAC lung minus NSCLC Radiogenomics | Merlin | 272 | 0.739 | 0.439 | 0.301 (0.145–0.462) | shown |
| (e) background only: CPTAC lung minus NSCLC-Radiomics | Merlin | 276 | 0.739 | 0.498 | 0.242 (0.077–0.386) | shown |
| (e) background only: CPTAC lung minus Lung-PET-CT-Dx | Merlin | 385 | 0.739 | 0.457 | 0.283 (0.132–0.412) | shown |

Groups of comparisons: a, CPTAC lung: background only minus the same probe with the habitus measures regressed out; b, CPTAC lung: native minus harmonized geometry; c, TCGA lung: background only minus another input; d, TCGA lung: background only minus full image; e, External AUC on CPTAC lung minus that on an independent cohort. Paired patient bootstrap where both models scored the same patients (a–d), unpaired with each cohort resampled on its own (e); 2000 resamples, seed 2026. Shown, the CI excludes 0 (no correction for the number of comparisons). In (c), the comparison with the tumour-only input uses the 96 patients with a detected tumour

**Table S14** (b) Every Step 4 model within contributing site in TCGA lung (R23)

| Model | Encoder | Patients | AUC, all patients | Within-site AUC (95% CI) | AUC, University of Pittsburgh (95% CI) | Reading |
|---|---|---|---|---|---|---|
| full image | CT-FM | 104 | 0.595 | 0.538 (0.385–0.672) | 0.429 (0.257–0.621) | not shown within site |
| full image | Merlin | 104 | 0.763 | 0.736 (0.603–0.857) | 0.741 (0.573–0.890) | holds within site |
| background only | CT-FM | 104 | 0.696 | 0.635 (0.485–0.761) | 0.536 (0.360–0.713) | not shown within site |
| background only | Merlin | 104 | 0.821 | 0.787 (0.675–0.882) | 0.794 (0.650–0.918) | holds within site |
| lungs only | CT-FM | 104 | 0.699 | 0.701 (0.563–0.819) | 0.589 (0.412–0.771) | holds within site |
| lungs only | Merlin | 104 | 0.581 | 0.492 (0.305–0.657) | 0.292 (0.151–0.465) | not shown within site |
| tumour only | CT-FM | 96 | 0.574 | 0.608 (0.469–0.723) | 0.590 (0.416–0.764) | not shown within site |
| tumour only | Merlin | 96 | 0.562 | 0.591 (0.448–0.716) | 0.598 (0.406–0.775) | not shown within site |
| habitus model | – | 104 | 0.630 | 0.564 (0.389–0.723) | 0.378 (0.202–0.583) | not shown within site |
| background only, habitus removed | CT-FM | 104 | 0.588 | 0.581 (0.452–0.695) | 0.540 (0.381–0.705) | not shown within site |
| background only, habitus removed | Merlin | 104 | 0.760 | 0.754 (0.642–0.860) | 0.791 (0.647–0.913) | holds within site |

| Model | Encoder | Patients | AUC, all patients | Within-site AUC (95% CI) | AUC, University of Pittsburgh (95% CI) | Reading |
|---|---|---|---|---|---|---|
| full image, harmonized | CT-FM | 104 | 0.623 | 0.615 (0.480–0.735) | 0.562 (0.380–0.735) | not shown within site |
| full image, harmonized | Merlin | 104 | 0.701 | 0.691 (0.545–0.810) | 0.650 (0.462–0.818) | holds within site |
| background only, harmonized | CT-FM | 104 | 0.692 | 0.629 (0.479–0.764) | 0.511 (0.332–0.695) | not shown within site |
| background only, harmonized | Merlin | 104 | 0.784 | 0.762 (0.614–0.881) | 0.754 (0.555–0.928) | holds within site |
| 3D network, full image | – | 104 | 0.640 | 0.552 (0.380–0.710) | 0.474 (0.278–0.677) | not shown within site |
| 3D network, background only | – | 104 | 0.827 | 0.736 (0.580–0.866) | 0.737 (0.556–0.890) | holds within site |

Within-site AUC, the share of squamous–adenocarcinoma pairs from the same tissue-source institution that the model orders correctly (four institutions with both classes), averaged over the cross-validation repeats; University of Pittsburgh, 33 patients (19 adenocarcinomas, 14 squamous cell carcinomas). Out-of-fold predictions refitted from the saved embeddings (probes) or read from the saved predictions (3D network). Holds within site, the CI of the within-site AUC lies above 0.5. The CIs come from the bootstrap of this check; for the Merlin background-only probe, the primary within-site analysis reported in the article gave the same AUC with 95% CI 0.682–0.881 (results/06_image_posthoc/real/acquisition_controlled.csv), from a separate bootstrap run. Refitting can change the third decimal (tumour-only Merlin: 0.562 here, 0.563 in the article)

**Table S14** (c) Habitus and positioning measures by class within site in TCGA lung (R23)

| Measure | Scans | AUC, squamous higher, all patients | Within-site AUC (95% CI) |
|---|---|---|---|
| anteroposterior-to-lateral body diameter ratio | 103 | 0.540 | 0.493 (0.321–0.666) |
| subcutaneous fat area | 103 | 0.529 | 0.505 (0.325–0.684) |
| arms beside the trunk | 103 | 0.533 | 0.501 (0.484–0.526) |
| table height | 103 | 0.434 | 0.508 (0.309–0.701) |
| offset of the body centroid | 103 | 0.489 | 0.507 (0.334–0.671) |
| scan length | 103 | 0.686 | 0.621 (0.426–0.779) |
| lung volume | 103 | 0.624 | 0.632 (0.478–0.783) |

AUC, the probability that a squamous cell carcinoma has the higher value

**Table S14** (d) Placebo for the habitus measures: external AUC of the background-only probe on CPTAC lung (R24)

| Encoder | Without regression | Real measures regressed out | Placebo median | Placebo 2.5th–97.5th percentile | Placebos at or below the real value | P | Reading |
|---|---|---|---|---|---|---|---|
| CT-FM | 0.677 | 0.560 | 0.661 | 0.579–0.727 | 3 of 200 | 0.020 | specific to the measures |
| Merlin | 0.739 | 0.650 | 0.716 | 0.659–0.758 | 4 of 200 | 0.025 | specific to the measures |

Placebo: the rows of the habitus matrix permuted among the TCGA patients and, separately, among the CPTAC patients (200 permutations, seed 2026) before they were regressed out of the embeddings; P = (1 + placebos at or below the AUC with the real measures)/201

**Table S14** (e) The habitus model without each measure in turn: external AUC on CPTAC lung and NSCLC Radiogenomics (R24)

| Measure left out | CPTAC lung (95% CI) | NSCLC Radiogenomics (95% CI) | Coefficient of the measure in the full model |
|---|---|---|---|
| none (all seven measures) | 0.708 (0.584–0.821) | 0.669 (0.570–0.770) | – |
| anteroposterior-to-lateral body diameter ratio | 0.682 (0.558–0.797) | 0.649 (0.545–0.751) | 0.478 |
| subcutaneous fat area | 0.710 (0.587–0.823) | 0.666 (0.567–0.766) | 0.033 |
| arms beside the trunk | 0.703 (0.579–0.820) | 0.673 (0.578–0.768) | 0.230 |
| table height | 0.725 (0.602–0.837) | 0.686 (0.582–0.783) | −0.249 |
| offset of the body centroid | 0.707 (0.584–0.821) | 0.677 (0.581–0.774) | −0.066 |
| scan length | 0.693 (0.565–0.808) | 0.629 (0.514–0.741) | 0.647 |
| lung volume | 0.637 (0.504–0.762) | 0.576 (0.467–0.691) | 0.558 |

Coefficient, logistic regression on the standardized measures (median-imputed), fitted on all 104 TCGA patients; positive values favour squamous cell carcinoma

### 7. Checks on the external cohorts and the metadata screen (R25–R30; post hoc; plan sections 7q, 7r and 7s)

Written into the plan on 25 November 2026, after every earlier result had been seen and before they were computed. They read saved result files only: no model was refitted and no image was read, so they change no earlier number, flag or reading. R25: for each external target, the probability that a fixed probe with a given true external AUC meets the CI part of the transfer rule (lower bound of the 95% percentile patient-bootstrap CI above 0.50), and the true AUC at which this probability reaches 80%, by the simulation of R14 (binormal scores of equal variance; 1,000 data sets of 1,000 bootstrap resamples each; seed 2026). The permutation test and its Holm correction were not modelled; they can only make the full criterion harder to meet. Reading fixed in advance: a cohort is large enough to detect a transfer of the CPTAC size if the probability at AUC 0.739 is at least 0.80. R26: agreement of the metadata flag with the background-only and full-image flags of the 19 CT tasks, with exact Clopper–Pearson 95% CIs; the image flags of flagged and unflagged tasks come from separate testing families. R27: counts of test sets with CIs wholly above or below 0.50 in the crossed-assembly check R17, with the labels as recorded and with the labels permuted within each cohort (the rehearsal of R17). Files in results/16_strength_checks/.

**Table S20 (a)** Size of the external cohorts (R25): probability that the lower bound of the 95% CI exceeds 0.50 at a given true external AUC

| Cohort | Assembly | Patients (class sizes) | AUC 0.65 | AUC 0.70 | AUC 0.739 | AUC detected with 80% probability |
| --- | --- | --- | --- | --- | --- | --- |
| CPTAC lung | one collection per class | 73 (37 / 36) | 0.617 | 0.861 | 0.968 | 0.686 |
| NSCLC Radiogenomics | both classes in one collection | 199 (166 / 33) | 0.784 | 0.975 | 0.996 | 0.653 |
| NSCLC-Radiomics | both classes in one collection | 203 (51 / 152) | 0.902 | 0.993 | 1.000 | 0.628 |
| Lung-PET-CT-Dx | both classes in one collection | 312 (251 / 61) | 0.957 | 0.997 | 0.999 | 0.617 |
| C4KC-KiTS | both classes in one collection | 164 (143 / 21) | 0.612 | 0.846 | 0.954 | 0.688 |

Class sizes: adenocarcinoma / squamous cell carcinoma for the lung cohorts; clear cell / papillary for C4KC-KiTS. 0.739 is the external AUC of the Merlin background-only probe on CPTAC lung.

**Table S20 (b)** Agreement of the metadata screen with the image flags of the 19 CT tasks (R26)

| Image input | Encoder | Both flagged | Metadata only | Image only | Neither | Sensitivity (95% CI) | Specificity (95% CI) | Positive predictive value (95% CI) | Negative predictive value (95% CI) |
| --- | --- | --- | --- | --- | --- | --- | --- | --- | --- |
| background only | CT-FM | 1 | 3 | 0 | 15 | 1/1 (0.03–1.00) | 15/18 (0.59–0.96) | 1/4 (0.01–0.81) | 15/15 (0.78–1.00) |
| background only | Merlin | 2 | 2 | 0 | 15 | 2/2 (0.16–1.00) | 15/17 (0.64–0.99) | 2/4 (0.07–0.93) | 15/15 (0.78–1.00) |
| background only | either encoder | 2 | 2 | 0 | 15 | 2/2 (0.16–1.00) | 15/17 (0.64–0.99) | 2/4 (0.07–0.93) | 15/15 (0.78–1.00) |
| full image | CT-FM | 1 | 3 | 1 | 14 | 1/2 (0.01–0.99) | 14/17 (0.57–0.96) | 1/4 (0.01–0.81) | 14/15 (0.68–1.00) |
| full image | Merlin | 1 | 3 | 0 | 15 | 1/1 (0.03–1.00) | 15/18 (0.59–0.96) | 1/4 (0.01–0.81) | 15/15 (0.78–1.00) |
| full image | either encoder | 2 | 2 | 1 | 14 | 2/3 (0.09–0.99) | 14/16 (0.62–0.98) | 2/4 (0.07–0.93) | 14/15 (0.68–1.00) |

Sensitivity: image-flagged tasks that the screen flagged; specificity: tasks without an image flag that the screen left unflagged. The one full-image flag without a metadata flag is CT-FM on LIDC-IDRI benign versus malignant.

**Table S20 (c)** Crossed assembly in numbers (R27): test sets with CIs wholly above or below 0.50

| Labels | Encoder | Input | Test sets | Number | CI above 0.50 | CI below 0.50 | AUC range |
| --- | --- | --- | --- | --- | --- | --- | --- |
| recorded | CT-FM | background only | CPTAC lung (one collection per class) | 1 | 1 | 0 | 0.677–0.677 |
| recorded | CT-FM | background only | both classes in one collection | 3 | 0 | 0 | 0.493–0.558 |
| recorded | CT-FM | background only | crossed (classes from two cohorts) | 12 | 6 | 2 | 0.344–0.745 |
| recorded | CT-FM | full image | CPTAC lung (one collection per class) | 1 | 0 | 0 | 0.507–0.507 |
| recorded | CT-FM | full image | both classes in one collection | 3 | 0 | 1 | 0.366–0.553 |
| recorded | CT-FM | full image | crossed (classes from two cohorts) | 12 | 2 | 2 | 0.347–0.628 |
| recorded | CT-FM | silhouette | CPTAC lung (one collection per class) | 1 | 1 | 0 | 0.637–0.637 |
| recorded | CT-FM | silhouette | both classes in one collection | 3 | 0 | 0 | 0.459–0.531 |
| recorded | CT-FM | silhouette | crossed (classes from two cohorts) | 12 | 3 | 2 | 0.301–0.717 |
| recorded | Merlin | background only | CPTAC lung (one collection per class) | 1 | 1 | 0 | 0.739–0.739 |
| recorded | Merlin | background only | both classes in one collection | 3 | 0 | 0 | 0.439–0.498 |

| Labels | Encoder | Input | Test sets | Number | CI above 0.50 | CI below 0.50 | AUC range |
|---|---|---|---|---|---|---|---|
| recorded | Merlin | background only | crossed (classes from two cohorts) | 12 | 5 | 2 | 0.288–0.740 |
| recorded | Merlin | full image | CPTAC lung (one collection per class) | 1 | 1 | 0 | 0.695–0.695 |
| recorded | Merlin | full image | both classes in one collection | 3 | 0 | 0 | 0.469–0.555 |
| recorded | Merlin | full image | crossed (classes from two cohorts) | 12 | 5 | 3 | 0.248–0.740 |
| recorded | Merlin | silhouette | CPTAC lung (one collection per class) | 1 | 1 | 0 | 0.676–0.676 |
| recorded | Merlin | silhouette | both classes in one collection | 3 | 0 | 0 | 0.439–0.595 |
| recorded | Merlin | silhouette | crossed (classes from two cohorts) | 12 | 5 | 3 | 0.234–0.872 |
| permuted within cohorts | CT-FM | background only | CPTAC lung (one collection per class) | 1 | 0 | 0 | 0.574–0.574 |
| permuted within cohorts | CT-FM | background only | both classes in one collection | 3 | 0 | 0 | 0.510–0.566 |
| permuted within cohorts | CT-FM | background only | crossed (classes from two cohorts) | 12 | 5 | 1 | 0.369–0.720 |
| permuted within cohorts | CT-FM | full image | CPTAC lung (one collection per class) | 1 | 0 | 0 | 0.569–0.569 |
| permuted within cohorts | CT-FM | full image | both classes in one collection | 3 | 0 | 0 | 0.434–0.506 |
| permuted within cohorts | CT-FM | full image | crossed (classes from two cohorts) | 12 | 2 | 0 | 0.402–0.652 |
| permuted within cohorts | CT-FM | silhouette | CPTAC lung (one collection per class) | 1 | 1 | 0 | 0.643–0.643 |
| permuted within cohorts | CT-FM | silhouette | both classes in one collection | 3 | 1 | 0 | 0.440–0.582 |
| permuted within cohorts | CT-FM | silhouette | crossed (classes from two cohorts) | 12 | 3 | 1 | 0.375–0.735 |
| permuted within cohorts | Merlin | background only | CPTAC lung (one collection per class) | 1 | 0 | 0 | 0.539–0.539 |
| permuted within cohorts | Merlin | background only | both classes in one collection | 3 | 0 | 0 | 0.476–0.530 |
| permuted within cohorts | Merlin | background only | crossed (classes from two cohorts) | 12 | 3 | 2 | 0.331–0.694 |
| permuted within cohorts | Merlin | full image | CPTAC lung (one collection per class) | 1 | 0 | 0 | 0.553–0.553 |
| permuted within cohorts | Merlin | full image | both classes in one collection | 3 | 0 | 0 | 0.452–0.490 |
| permuted within cohorts | Merlin | full image | crossed (classes from two cohorts) | 12 | 3 | 5 | 0.221–0.733 |
| permuted within cohorts | Merlin | silhouette | CPTAC lung (one collection per class) | 1 | 0 | 0 | 0.510–0.510 |
| permuted within cohorts | Merlin | silhouette | both classes in one collection | 3 | 0 | 1 | 0.355–0.536 |
| permuted within cohorts | Merlin | silhouette | crossed (classes from two cohorts) | 12 | 4 | 5 | 0.177–0.855 |

Crossed test sets take their adenocarcinomas from one cohort and their squamous cell carcinomas from another (12 ordered pairs of the four lung targets).

Checks R28 and R29 (plan section 7r) were written into the plan on 26 November 2026, before they were computed, and likewise read saved result files only. R28: the labels-permuted arm of R17 was a single permutation; its expected value is the AUC with which a fixed probe separates the two source cohorts whatever the histology (between-cohort AUC). For every ordered pair of the four lung targets: the between-cohort AUC with a 95% patient-bootstrap CI (2,000 resamples, seed 2026), 1,000 permutations of the labels within each cohort, and the Spearman correlation across the 12 crossed sets between the crossed-set AUC with the recorded labels and the between-cohort AUC. Because the pairs are ordered, each cohort pair appears twice with AUCs that sum to one. R29: flag counts at lower-bound thresholds of 0.55, 0.60, 0.65 and 0.70, with q below 0.05 unchanged. Files in results/16_strength_checks/.

**Table S20 (d)** Between-cohort AUC of the fixed TCGA lung probes (R28)

| Encoder | Input | Crossed sets | Between-cohort CI above 0.50 | Between-cohort CI below 0.50 | Spearman $\rho$, crossed vs between-cohort AUC | Largest $\lvert$permuted mean − between-cohort AUC$\rvert$ |
|---|---|---|---|---|---|---|
| CT-FM | background only | 12 | 5 | 5 | 0.95 | 0.0024 |
| CT-FM | full image | 12 | 3 | 3 | 0.69 | 0.0034 |
| CT-FM | silhouette | 12 | 3 | 3 | 0.88 | 0.0036 |
| Merlin | background only | 12 | 3 | 3 | 0.81 | 0.0026 |
| Merlin | full image | 12 | 5 | 5 | 0.94 | 0.0030 |
| Merlin | silhouette | 12 | 5 | 5 | 0.98 | 0.0040 |

Ordered pairs: the first cohort supplies the adenocarcinomas and the second the squamous cell carcinomas of the crossed set; the between-cohort AUC scores all patients of the first cohort against all of the second.

**Table S20 (e)** Number of flagged tasks at other lower-bound thresholds (R29)

| Analysis | Encoder | Input | 0.55 | 0.60 | 0.65 | 0.70 |
|---|---|---|---|---|---|---|
| image probe | CT-FM | background only | 2 | 1 | 0 | 0 |
| image probe | CT-FM | full image | 2 | 2 | 2 | 0 |
| image probe | Merlin | background only | 2 | 2 | 1 | 1 |
| image probe | Merlin | full image | 2 | 1 | 1 | 0 |
| metadata screen | | | 6 | 4 | 4 | 3 |

Metadata screen: 26 tasks; image probes: the 19 CT tasks. 0.60 is the threshold of the article. At 0.55 the metadata screen also flags LIDC-IDRI benign versus malignant and TCGA-LIHC grade.

**Table S20** (f) Refitted external transfer (R30; plan 7s): the fixed TCGA lung probes refitted on 1,000 bootstrap samples of the source

| Target | Encoder | Input | Published AUC (one fit, Colab) | One fit on the stored embeddings | Refit AUC, median (2.5th–97.5th percentile) | Refits with AUC above 0.5 | Joint AUC, median (95% interval) | Robust to refitting (rule of plan 7s) |
| --- | --- | --- | --- | --- | --- | --- | --- | --- |
| CPTAC lung | Merlin | background only | 0.739 | 0.741 | 0.696 (0.607–0.747) | 100.0% | 0.694 (0.545–0.822) | yes |
| CPTAC lung | Merlin | full image | 0.695 | 0.695 | 0.682 (0.573–0.769) | 99.8% | 0.680 (0.509–0.815) | yes |
| CPTAC lung | CT-FM | background only | 0.677 | 0.678 | 0.606 (0.499–0.691) | 97.3% | 0.610 (0.430–0.755) | no |
| CPTAC lung | CT-FM | full image | 0.507 | 0.507 | 0.489 (0.377–0.606) | 41.4% | 0.489 (0.324–0.666) | no |
| NSCLC Radiogenomics | Merlin | background only | 0.439 | 0.439 | 0.443 (0.372–0.548) | 15.2% | 0.448 (0.320–0.589) | – |
| NSCLC Radiogenomics | Merlin | full image | 0.480 | 0.480 | 0.489 (0.424–0.571) | 38.5% | 0.491 (0.355–0.622) | – |
| NSCLC Radiogenomics | CT-FM | background only | 0.493 | 0.493 | 0.501 (0.410–0.613) | 50.6% | 0.505 (0.362–0.647) | – |
| NSCLC Radiogenomics | CT-FM | full image | 0.366 | 0.366 | 0.433 (0.323–0.586) | 17.7% | 0.430 (0.280–0.610) | – |

Check R30 (post hoc; plan section 7s, written on 28 November 2026 before the run, after every earlier result had been seen; not independently time-stamped). For each of 1,000 replicates the probe (scaling and logistic regression with the settings of the article) was refitted on a class-stratified bootstrap sample of the 104 TCGA lung patients and applied to every target patient (refit AUC); the joint AUC also resamples the target patients, so its interval includes both training and test variability. Each refit trains on about 66 unique patients, so the intervals are pessimistic. Rule fixed in the plan: a probe's CPTAC discrimination is robust to refitting if the lower end of its joint interval exceeds 0.50. The native-geometry embeddings of NSCLC-Radiomics and Lung-PET-CT-Dx are not stored with the saved results, so these cohorts are not included. The published AUCs come from the Colab run, which reproduced them exactly (results/09_transfer_posthoc/real/reproduction_check.csv); a single fit on the embeddings now stored gives the same values for the full-image probes and differs by at most 0.002 for the background-only probes (0.741 against 0.739 for Merlin), because the stored background-only embeddings differ at the level of numerical precision. Run 2026-11-28T14:10:17Z, Python 3.12.10, scikit-learn 1.5.2; results/17_refit_transfer/r30_refit_transfer.csv.
